# The phenotypic evidence used for rare disease gene identification varies with patient healthcare setting

**DOI:** 10.64898/2026.12.02.26369463

**Authors:** Azza Althagafi, Marwa Abdelhakim, Paul N. Schofield, Robert Hoehndorf

## Abstract

Many rare-disease diagnostic algorithms rank candidate genes by comparing patient findings with reference profiles built from published cases. We asked how this evidence varies with healthcare setting and how this affects candidate gene ranking. Among 66,198 case entries, we compared 51,895 literature cases in six regional groups, matched on causative gene and curation corpus. Four groups had 4.6 to 9.0 percentage-point lower shares of test-based findings than the European and North American reference group, owing to more bedside findings. Within Middle Eastern and North African ancestry, home-region care was associated with a 7.2-point lower share than reference-region care, and across 103 countries the test-based share rose by 5.0 points per 10-fold increase in healthcare expenditure. Restricting 25,234 profiles to bedside findings worsened causative-gene rank four- to five-fold in every region, with our measure, Exomiser, and LIRICAL. Phenotype-based diagnostic algorithms need to be evaluated with the evidence available in each healthcare setting.

## Introduction

Diagnostic decision-support software for rare genetic disease ranks candidate genes and diseases by comparing a patient’s clinical features, encoded as Human Phenotype Ontology (HPO) terms, with reference phenotype profiles of genes and diseases.^1–3^ Such tools are part of exome and genome interpretation, and large language models are now evaluated on the same task.^4^ Their reference profiles, benchmark cohorts and matchmaking platforms are built largely from published case reports,^1,5,6^ and published genetic data come predominantly from patients of European ancestry.^7,8^ A clinical algorithm inherits the properties of the data used to build and evaluate it. Algorithms perform unequally across patient groups when their inputs reflect unequal access to care,^9,10^ and in electronic health records the decision to order a test carries information apart from the test result.^11^

The input to phenotype matching depends on which abnormalities are investigated and documented. Some findings are apparent from the history or physical examination; others require laboratory testing, imaging, or specialist investigations. Access to laboratory diagnostics varies widely between health systems and rises with national income,^12^ and the diagnostic odyssey of patients with rare genetic disease depends on social determinants of health and on access to genetic testing.^13^ Differences in access to investigations can therefore change the information that a diagnostic algorithm receives for a patient, and the information recorded in the case reports from which its references are built.

Regional differences in published phenotypes can also reflect biology: founder alleles and recessive forms of genes associated with dominant disorders shape the clinical picture in populations with frequent consanguinity,^14,15^ for example, facial features of Down syndrome vary between populations.^16^ Distinguishing these contributions matters when constructing phenotype references for diagnosis. Population-specific references could encode differences in investigation and reporting along with differences in disease expression.

Existing comparisons often combine population, institution and recording practice. HPO term frequencies differ between developmental disorder cohorts in ways attributed to recording practice,^17,18^ and clinicians from different clinical settings can disagree when describing the same patients.^19^ We compared published cases with the same causative gene and curation process across six geographic regional groups, separated stated ancestry from place of care, and related phenotype composition to the healthcare resources of the country of care. We then evaluated the consequences for phenotype-based gene identification by comparing each patient’s full reported profile with their bedside findings alone, using our own similarity measure and two established diagnostic tools. This design links variation in the clinical evidence represented in rare disease reports to the sensitivity of phenotype-based diagnostic algorithms to that evidence.

## Results

### Phenotype composition differs across regions and reporting sources

We assembled 66,198 case entries from three literature corpora and from Saudi and US clinical cohorts, and represented each case by its HPO classes (Figure 1, Table 1). The corpora differ in curation process: the Phenopacket Store (Store) holds phenotypes curated from full text, whereas a language model extracted phenotypes from PMC-Patients full-text summaries and from PubMed case-report abstracts. Cases were assigned to six regional groups: a reference group covering Europe, North America, Australia, New Zealand, Israel and Russia (EUR), the Middle East and North Africa (MENA), South Asia, East Asia, Latin America and sub-Saharan Africa. We classified every HPO class as a bedside finding, established by history or examination, or a test-based finding, established by laboratory, imaging, physiological or pathological investigation. The test share of a case is the proportion of test-based findings among its classified findings. Regional contrasts are Mantel-Haenszel differences within strata of causative gene and corpus, with permutation *p* values and Benjamini-Hochberg *q* values.

**Figure 1.**
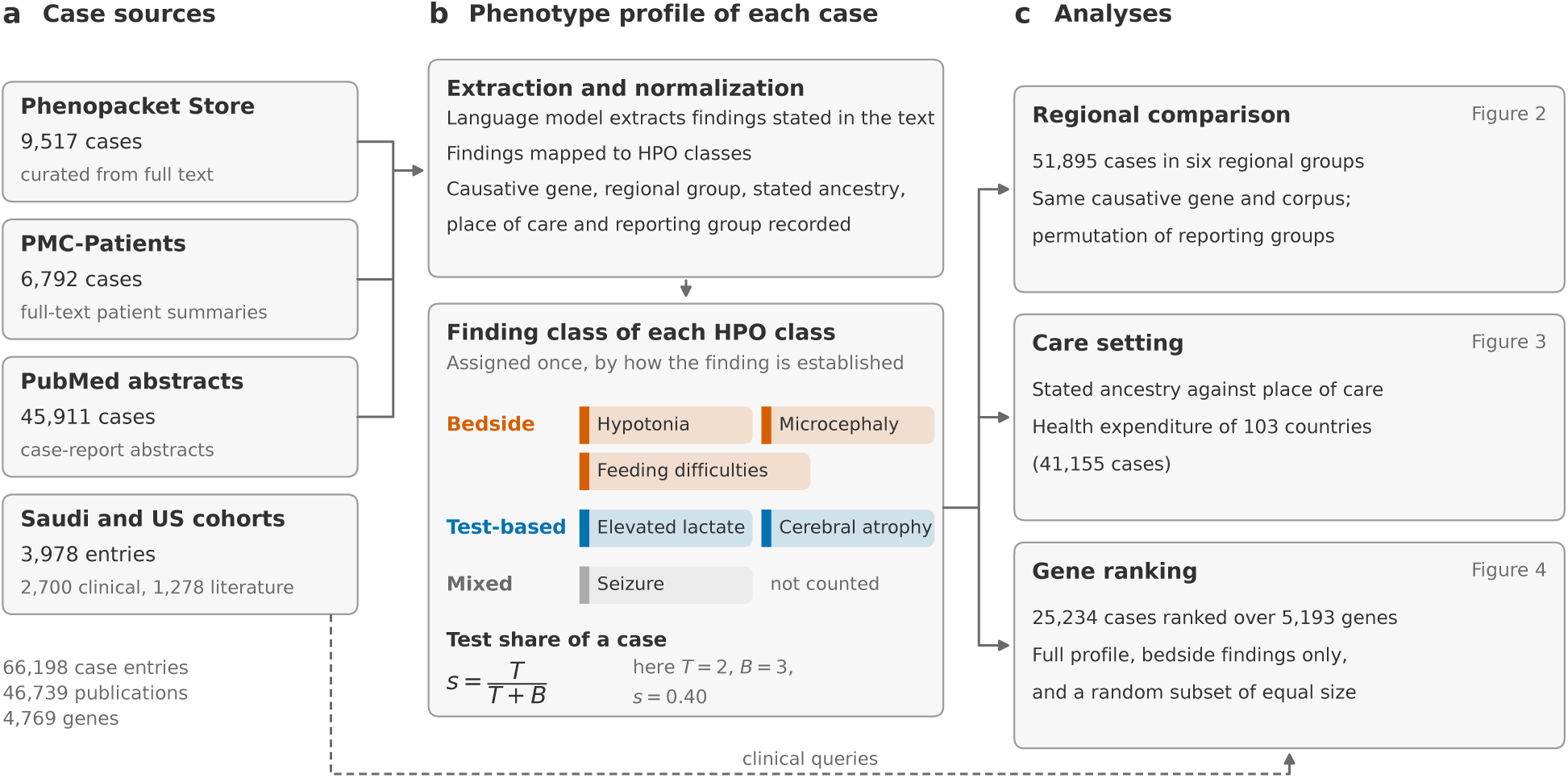
Study overview. (a) Case sources. The three literature corpora supply the regional comparisons. The Saudi and US cohorts comprise 2,700 routine clinical records, which serve only as queries in the annotation-free ranking analysis, and 1,278 Saudi literature cases. (b) Each case is represented by Human Phenotype Ontology (HPO) classes, with its causative gene, regional group, stated ancestry, place of care and reporting group. Every HPO class is assigned once to a finding class by how a clinician establishes the finding. Bedside findings comprise symptoms, history and examination signs; test-based findings comprise laboratory, imaging, physiological-test and pathology findings; mixed classes enter neither count. The test share *s* of a case is the proportion of test-based findings among its bedside (*B*) and test-based (*T* ) findings. (c) The three analyses and the figures that report them.

**Table 1:** Case sources and analysis populations.

| Source or analysis | Case entries | Composition or eligibility |
|---|---|---|
| Combined dataset | 66,198 | Store (9,517), PMC-Patients (6,792), abstracts (45,911), Saudi clinical (2,576), Saudi literature (1,278), US clinical (124) |
| Regional literature comparisons | 51,895 | Store, PMC-Patients and abstract entries assigned to six groups; each contrast retains strata containing both comparison groups |
| Gene-annotation ranking | 51,167 | Regional literature cases with a represented causative gene and at least one valid HPO class |
| Paired bedside restriction | 25,234 | Gene-ranking cases with both bedside and test-based findings |
| Country-resource analysis | 41,155 | Abstract and PMC-Patients cases with a country of care and available country indicators, across 103 countries |

Rows are overlapping analysis populations rather than sequential exclusions. The combined dataset contains 46,739 distinct publications and 4,769 genes; independently curated entries from 51 publications shared by Store and PMC-Patients are retained. The six regional literature groups comprise EUR (27,163), MENA (6,022), EASIA (15,059), SASIA (1,724), LATAM (1,676) and AFR (251). EUR: Europe, North America, Australia, New Zealand, Israel and Russia. MENA: Middle East and North Africa including Turkey, Iran, Pakistan and Afghanistan. EASIA: East and South-East Asia. SASIA: India, Sri Lanka, Bangladesh, Nepal, Bhutan and Maldives. LATAM: Latin America and the Caribbean. AFR: sub-Saharan Africa. Source-specific counts are in Supplementary Table S1.

Among 51,895 literature case entries assigned to the six regional groups, we compared patients with the same causative gene and curation process. The share of test-based findings was lower than in the EUR reference group by 5.5 percentage points for MENA, 7.0 for South Asia, 4.6 for Latin America and 9.0 for sub-Saharan Africa (all *q* = 0.0012; Figure 2a). These differences reflected more bedside findings (+0.12 to +0.20 in log(1 + *n*), all *q ≤* 0.0022), with similar numbers of test-based findings (Figure 2b). East Asian cases contained more findings of both types, with a test share close to the EUR reference (*−*0.6 points, *q* = 0.22). Excluding cases without a classified finding made the four deficits 0.0 to 0.9 points larger and the East Asian difference *−*1.2 points (*p* = 0.0065; Supplementary Table S6).

**Figure 2.**
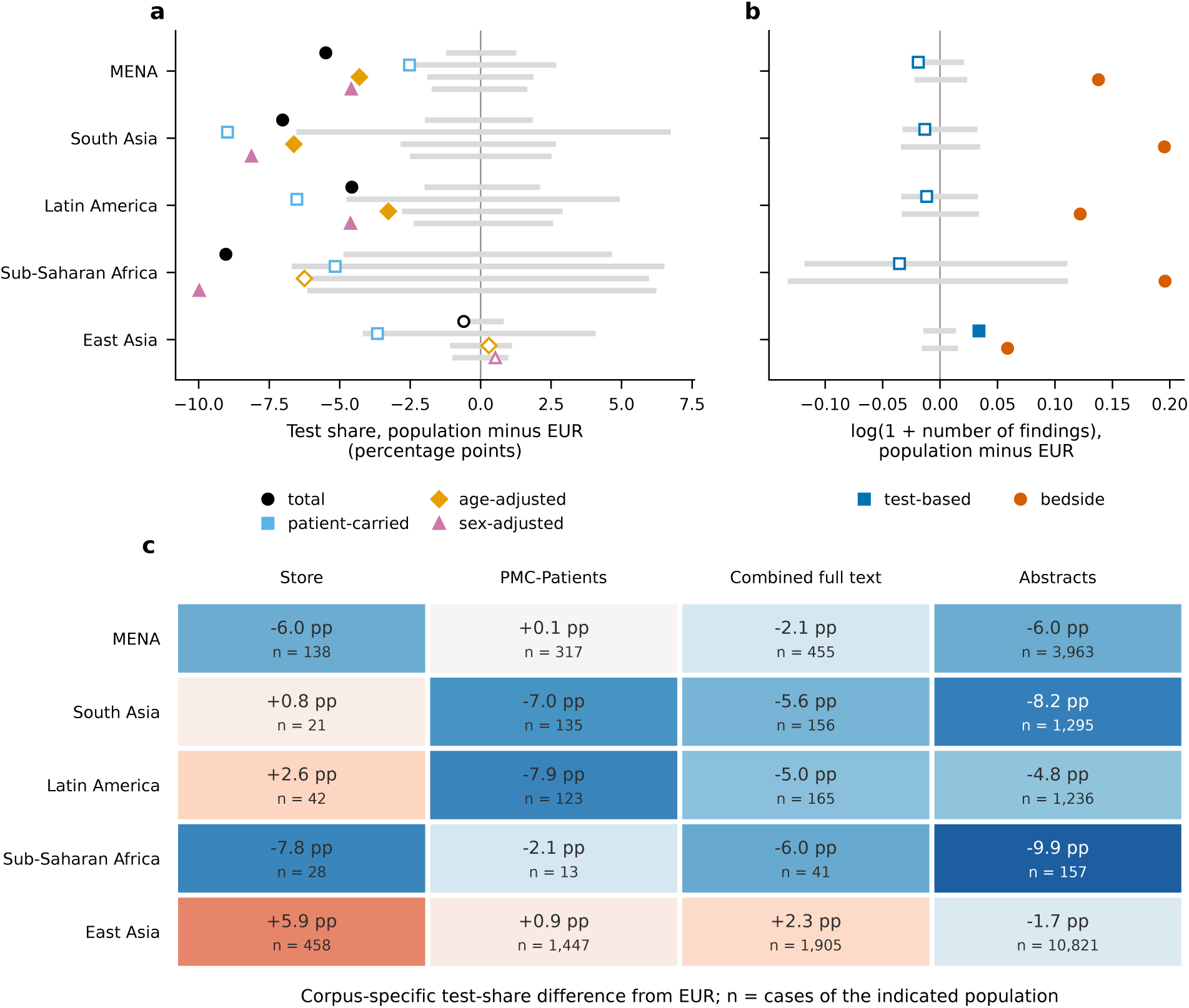
Regional differences in phenotype composition depend on reporting source. (a) Share of test-based findings, regional group minus EUR, in four analysis versions: total (gene *×* corpus strata), patient-carried (author region also fixed), age-adjusted and sex-adjusted. (b) Differences in log(1+*n*) counts, total version. Points in a and b are Mantel-Haenszel differences minus the mean of 2,000 permutations of reporting-group–label blocks within strata. Grey bars show the central 95% of the permutation distribution, centered on its mean; they describe the null distribution. Filled symbols mark *q <* 0.05 within the 45 core outcomes of each version (Supplementary Table S6). (c) Test-share differences within each corpus and the combined full-text corpora, excluding cases without classified findings. Cell values give the difference in percentage points and the number of cases of the indicated regional group in eligible strata. Blue indicates a lower share than EUR and red a higher share. Combined full-text estimates reuse the Store and PMC-Patients cases. Significance tests and full comparison sizes are in Supplementary Table S2e.

The regional pattern depended on the reporting source (Figure 2c). In the combined full-text corpora, the test share remained lower for South Asian (*−*5.6 points, *q* = 0.033) and Latin American cases (*−*5.0, *q* = 0.033). These contrasts were supported by PMC-Patients; Store alone had small comparison groups and positive point estimates for both regions. The two sources differed in which findings carried the difference. In abstracts, all four regional differences came from more bedside findings (+0.12 to +0.20 in log(1 + *n*)), with unchanged test-based counts. In PMC-Patients, the South Asian difference came from fewer test-based findings (*−*0.21, *q* = 0.012) and the Latin American difference from more bedside findings (+0.22, *q* = 0.019; Supplementary Table S25). MENA and sub-Saharan African differences were negative in combined full text but smaller and less precise than in abstracts, and the East Asian estimate changed direction. Full-text support was therefore strongest for the South Asian and Latin American differences (Supplementary Table S2). To separate the source text from the extraction procedure, we processed the abstract and the full text of the same 59 publications with one extraction and mapping procedure (common-workflow comparison). Full-text outputs contained 13.9 more HPO terms per publication (95% interval 11.6 to 16.6), including both test-based and bedside findings. Their mean test-share difference from abstract outputs was *−*0.7 percentage points (95% interval *−*7.1 to 5.7; 53 pairs with defined shares). The source effect was therefore clearer for phenotype depth than for the relative share of test-based findings (Supplementary Table S19, Supplementary Figure S11). In a separate benchmark, profiles extracted from abstracts had a higher test share than the Store profiles curated from the full text of the same publications, by 9.3 points for EUR and 4.7 points for MENA publications (Supplementary Table S2).

Two of the authors independently reviewed the abstract and the full text of 20 of these publications without access to the model output or the regional assignment. The reviewers agreed on test-based versus bedside for 93.4% of the 392 findings both recorded (Cohen’s *κ* = 0.85), and the class we assigned to the HPO term agreed with their common judgement for 92.1% of 355 findings (*κ* = 0.82). Of the HPO classes in the workflow output, 93.8% matched a class recorded by a reviewer. The workflow recovered 79.5% of the classes on which both reviewers agreed (93.9% in abstracts and 77.1% in full texts), and each reviewer recovered 81.3% and 88.0% of the classes recorded by the other. Across the 29 documents with at least three classified findings from the workflow and from each reviewer, the test share of the workflow correlated with the mean of the two reviewers (*r* = 0.85), with a mean difference of +3.5 percentage points (95% interval *−*2.6 to 10.3); in the 20 full texts the difference was +0.6 points (*−*4.8 to 5.9). The workflow and both reviewers identified the same number of individual patients in every document, and no ancestry or place-of-care assignment conflicted (Supplementary Table S2).

The additional bedside findings were principally examination signs, which increased in all five regional comparisons (+0.05 to +0.19 in log(1 + *n*), all *q ≤* 0.0021; Supplementary Table S5). The excess extended across organ systems (Supplementary Figure S1). Lower test shares remained for MENA, South Asian and Latin American cases after separate adjustment for age band or sex (*q ≤* 0.049; Figure 2a, Supplementary Tables S6 and S7). Age- and sex-specific estimates are shown in Supplementary Figure S2.

The aggregate regional differences were distributed across genes: removing any single gene changed a regional test-share contrast by less than one percentage point. Among 342 comparisons of one gene between a regional group and EUR with sufficient cases, no test of finding composition or of an individual finding passed correction for multiple testing. Additional matching on author region, disorder, inheritance or variant class left three to seven supported comparisons, and none remained when care country and stated origin were matched (Supplementary Table S20).

### Care setting is associated with the balance of test-based and bedside findings

We next compared patients of the same stated ancestry cared for in different regions. We refer to care in the countries of the EUR group as care in the EUR geographic group. Pooled over the five non-EUR ancestries, care in the home region was associated with a 4.1-point lower test share than care in the EUR geographic group (*q* = 0.037; 1,633 cases; Supplementary Table S9). Each compared separately with the EUR reference group, in larger sets of cases, the test share was 3.8 points lower under home-region care (*q* = 0.0012) and 2.2 points lower under care in the EUR geographic group (*q* = 0.068). MENA cases contributed 46% of the within-ancestry comparison.

Within MENA ancestry, patients cared for in their home region had a 7.2-point lower share of test-based findings than those cared for in the EUR geographic group (*q* = 0.019; 507 and 317 cases; Figure 3a). This difference combined fewer test-based findings (*−*0.11 in log(1 + *n*), *q* = 0.027) with more bedside findings (+0.10, *q* = 0.096). MENA patients cared for in the EUR geographic group did not differ from the EUR reference group in test share (+0.1 points, *q* = 0.94) or in either count. Pooled over the five ancestries, patients cared for in the EUR geographic group had more bedside findings than the EUR reference group (+0.10, *q* = 0.0012) and the same number of test-based findings (+0.02, *q* = 0.41), whereas patients cared for in their home region had more bedside findings (+0.08) and fewer test-based findings (*−*0.03, both *q* = 0.0012); the test-based deficit was *−*0.07 for MENA and *−*0.12 for South Asian patients (both *q* = 0.003; Supplementary Table S25). South Asian and sub-Saharan African point estimates had the same direction, with few cases receiving EUR-group care. East Asian and Latin American point estimates had the opposite direction (+4.6 and +2.2 points, *q ≥* 0.34). The pooled association therefore coexisted with heterogeneity between ancestries. In the broader regional comparison, adjustment for author region reduced the MENA difference from *−*5.5 to *−*2.5 points (*q* = 0.23), whereas the South Asian and Latin American estimates remained large (*−*9.0 and *−*6.5 points, *q* = 0.056 and 0.061).

**Figure 3.**
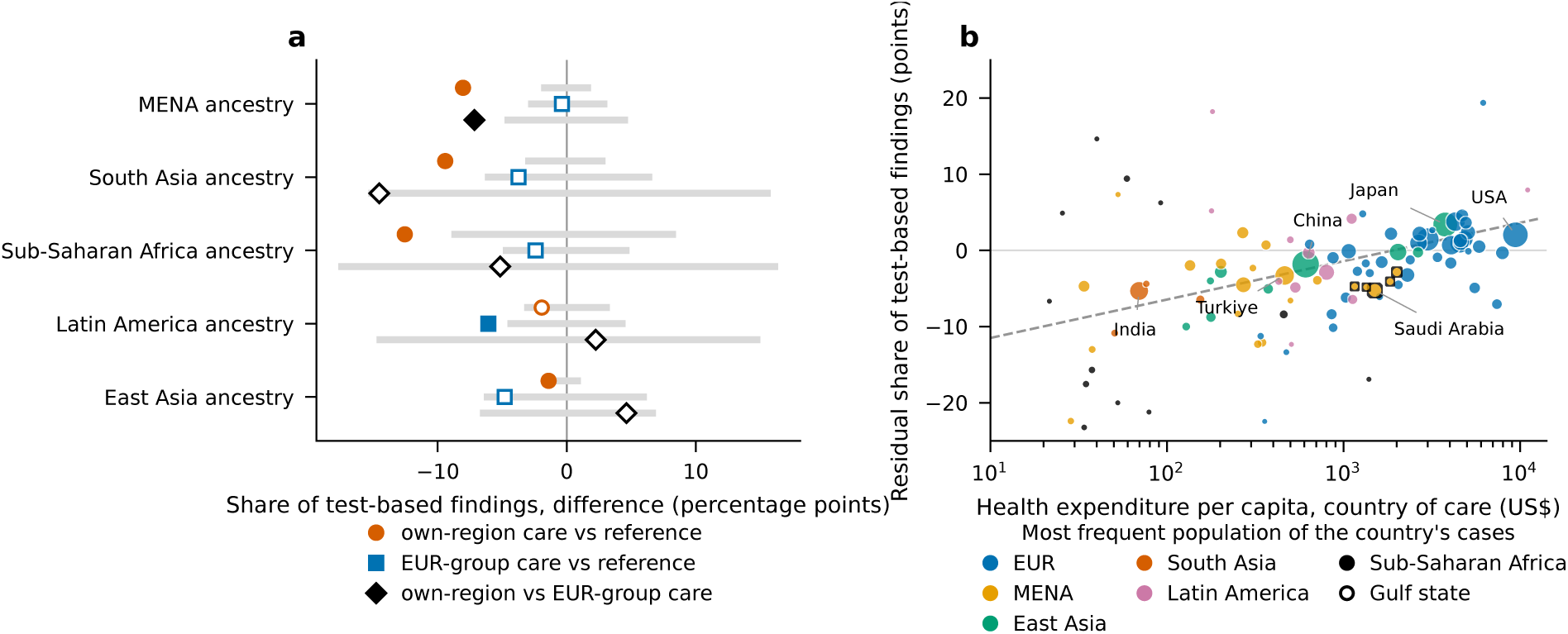
Test-share differences are associated with care setting and country resources. (a) Patients of each stated ancestry cared for in their own region or in the EUR geographic group are compared with the reference (EUR or unstated ancestry receiving EUR-group care) and with each other. PubMed-abstract and PMC-Patients cases with ancestry and place of care stated; points and null-distribution bars as in Figure 2. Filled symbols mark *q <* 0.05 over 15 contrasts (Supplementary Table S9). EUR-group care includes Europe, North America, Australia, New Zealand, Israel and Russia. (b) Countries of care (103 countries, 41,155 cases), placed by health expenditure per capita and mean within-stratum residual test share. Point size reflects case count and colour the most frequent regional group; black outlines identify Gulf countries. The dashed line shows the fixed-effects slope, +5.0 points per 10-fold expenditure (95% interval 4.3 to 6.1), through the case-weighted mean. Intervals use country-resampling weights with original stratum means held fixed. Supplementary Table S10 gives the models and covariates.

National healthcare resources were associated with the same balance of findings. Across 41,155 cases from 103 countries, test share increased by 5.0 percentage points per 10-fold increase in healthcare expenditure per capita (95% interval 4.3 to 6.1, *q* = 0.00075; Figure 3b). Higher expenditure was associated with fewer bedside findings (*q* = 0.00075), with little change in test-based counts (*q* = 0.059). Among these cases, adding expenditure to the model reduced the regional test-share differences, including MENA from *−*5.4 to *−*1.2 points and South Asia from *−*7.8 to +0.5 (Supplementary Table S10). Gulf countries had residual test shares below the fitted relationship despite relatively high expenditure (Supplementary Figure S7), indicating variation in documentation beyond the overall spending gradient.

We then examined what distinguishes the reports. A language model extracted the diagnostic context of each source document, covering how the patient was ascertained and diagnosed, which investigations were described and how the case was reported (39,053 abstracts and 6,792 full-text patient summaries; Methods). In full-text reports, authors stated a resource or access constraint for 15.1% of South Asian and 11.2% of Latin American cases, against 3.3% of EUR cases (differences among cases of the same causative gene, 14.9 points, 95% interval 8.5 to 21.2, and 8.8 points, 3.7 to 14.0). Authors stated that an investigation was not done for 26.5% of South Asian against 16.9% of EUR cases, and genetic testing was performed in a foreign laboratory for 7.0% to 8.3% of MENA, South Asian and Latin American cases against 1.7% of EUR cases. The South Asian deficit of test-based findings in full text was largest for imaging findings (*−*0.16 in log(1 + *n*), 95% interval *−*0.25 to *−*0.06; Supplementary Tables S26 and S27).

The additional bedside findings were not associated with later diagnosis or more advanced disease. In abstracts, MENA and South Asian patients were about 30% younger at diagnosis or report than EUR patients with the same causative gene, their interval from onset to diagnosis was shorter, and advanced disease was reported equally often in all regional groups. A specific clinical diagnosis before genetic testing was no more frequent outside the EUR group, and exome or genome sequencing was more frequent. Abstracts without any examination finding made up 35% of EUR cases and 22% to 26% of MENA, South Asian and Latin American cases. Joint adjustment for 16 features of the report, including its length, type and focus, left the bedside differences in abstracts at +0.14, +0.20 and +0.09 for MENA, South Asian and Latin American cases, against +0.14, +0.20 and +0.11 unadjusted. Adjustment for publication year left test-share differences of *−*4.8, *−*6.4 and *−*4.0 points. Among abstracts published in the same journal, the three differences were *−*3.6, *−*4.9 and *−*2.5 points, against *−*5.7, *−*7.8 and *−*4.8 points overall, and they again came from bedside findings. The association of bedside findings with healthcare expenditure was unchanged by adjustment for the report features (*−*0.09 per 10-fold increase before and after; Supplementary Table S26).

### Bedside restriction worsens causative-gene ranking across regions

We evaluated how the composition of the phenotype profile affects gene identification by ranking 5,193 annotated genes for each eligible case. Among 25,234 cases with both test-based and bedside findings, restricting the profile to bedside findings worsened the causative gene’s rank approximately four-fold in every regional group (geometric mean rank ratios 3.8 to 4.6; Figure 4a). The percentage of cases with the causative gene in the top 10 fell from 42.1% to 19.7% in EUR and from 43.0% to 20.1% in MENA, with comparable reductions across the other groups (Figure 4b, Supplementary Table S13). The same patients therefore became substantially harder to rank when their available phenotype information was restricted. Removing the same number of findings at random worsened the rank 2.2- to 2.8-fold, so bedside restriction worsened ranks a further 1.40- to 1.75-fold beyond random removal in every regional group (all 95% intervals above 1; Supplementary Table S13). Under random subsets of the same size, top-10 recovery was 26.6% in EUR and 26.7% in MENA, against 19.7% and 20.1% under bedside restriction.

**Figure 4.**
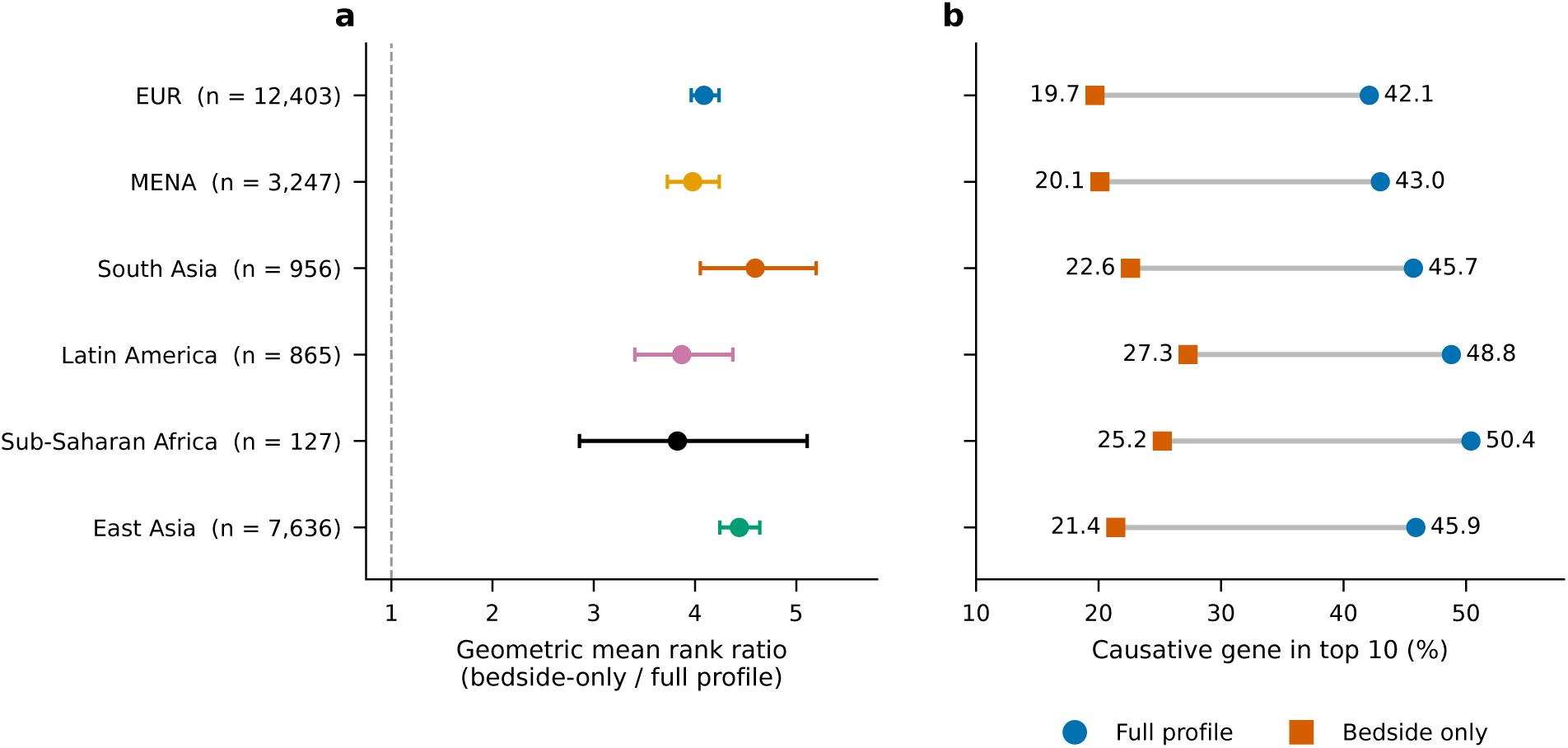
Restricting profiles to bedside findings worsens gene ranking in every regional group. The same 25,234 cases with both bedside and test-based findings were ranked against 5,193 annotated genes using full and bedside-only profiles, with leave-publication-out annotation filtering. (a) Geometric mean of the paired causative-gene rank ratios (bedside-only divided by full profile); a value above 1 indicates a worse rank. Bars are 95% intervals from 1,000 bootstrap resamples of cases within each group. (b) Percentage with the causative gene in the top 10 under each profile. Numbers beside the regional labels give paired sample sizes. Restriction removes all non-bedside terms, including mixed and unclassified terms where present, and changes the number as well as the type of findings. Exact log-rank estimates and regional contrasts are in Supplementary Table S13.

The loss was not specific to our similarity measure. We ranked the same cases and profiles with two widely used diagnostic tools, Exomiser and LIRICAL, run on phenotype data alone.^2,3^ Bedside restriction worsened the causative gene’s rank 4.0- to 5.4-fold and random removal 2.2- to 3.9-fold across tools and regional groups, so bedside restriction worsened ranks a further 1.37- to 2.04-fold beyond random removal (all 95% intervals above 1; Supplementary Table S13). Pooled over regional groups, top-10 recovery fell from 42.7% to 19.4% in Exomiser (default configuration) and from 45.4% to 22.5% in LIRICAL. The per-case rank change in each tool correlated with the change under our measure (Spearman correlation 0.66 to 0.69).

Regional differences in ranking were smaller than this paired change. With full profiles and leave-publication-out annotation filtering, the causative gene ranked better for MENA, South Asian, Latin American and East Asian cases than for EUR cases (*−*0.15 to *−*0.30 log_2_ units, *q ≤* 0.025). Annotations covered 2.6 to 3.8 percentage points more of the findings in MENA, South Asian and East Asian cases (*q ≤* 0.005). Adjustment for author region attenuated the evidence for regional rank differences (all *q ≥* 0.13, except the Latin American bedside-only comparison, *q* = 0.06). These contrasts describe the selected published cases represented in this benchmark.

The restriction effect varied by source. Corpus-specific rank ratios ranged from 4.29 to 5.55 in abstracts and 3.49 to 4.02 in PMC-Patients, whereas Store estimates were more heterogeneous (Supplementary Table S18, Supplementary Figure S10). The smallest was 1.05 (95% publication-bootstrap interval 0.76 to 1.49) among 22 sub-Saharan African Store cases. The loss was therefore consistent in abstracts and PMC-Patients and less uniform in the smaller Store groups.

An annotation-free analysis that ranked genes through their most similar published cases also gave small regional contrasts (rank factors 0.87 to 1.03 relative to EUR; Supplementary Table S14, Supplementary Figure S3). In that analysis, the causative gene ranked first for 10.7% to 45.9% of queries across the Store, PMC-Patients and abstract groups, compared with 2.8% of the 1,260 Saudi and 1.7% of the 121 US routine clinical queries with a source-reported solved diagnosis (Supplementary Table S15). Half of the solved routine records contained no test-based finding (57% of the Saudi and 50% of the US records in the gene-matched comparison). Compared with Saudi literature cases of the same causative gene curated in the same database, Saudi routine records had 0.18 fewer test-based findings per case (0.72 against 0.90; 95% interval 0.03 to 0.33) and the same number of bedside findings (2.15 against 2.16). The causative gene had a median rank of 204 for the 613 Saudi routine queries without a test-based finding and 92 for the 647 with at least one (175 and 84 for the US queries; Supplementary Table S15). In the Saudi queries, each doubling of test-based findings improved the rank by a factor of 0.80 (0.68 to 0.97) at a fixed number of bedside findings. These figures rank all 5,193 genes by phenotype alone and are not diagnostic yields. Together, these results identify the amount of phenotype information and its source as important dimensions of a gene-ranking benchmark.

### Reporting context extends to individual findings, case similarity and frequency annotations

The regional differences extended to individual findings. Across all tested HPO classes, bedside classes were shifted towards higher frequency for MENA, South Asian, Latin American and sub-Saharan African cases, whereas test-based classes centred on the EUR frequencies (Supplementary Figures S4 and S5). The largest shifts were head, face, skin, abdominal and neurodevelopmental findings for MENA and South Asian cases and circulating metabolite, liver, spleen and respiratory findings for East Asian cases.

We next asked how much of the phenotypic similarity between cases with the same causative gene is associated with population. Among cross-publication pairs of such cases, phenotyping depth, curation process, reporting group and author region together accounted for a median 86% of the explained within-gene variation in similarity, and population for approximately 1% (Supplementary Table S17, Supplementary Figure S8). The full model explained a median 6.6% of within-gene variance (range 2.3% to 27.4%). The pairwise population contrasts in similarity are given in Supplementary Tables S11 and S12 and Supplementary Figure S9, and the organ-system co-reporting analysis in Supplementary Table S8 and Supplementary Figure S6.

Frequency annotations of disease phenotypes derive from the same reports. In the HPO disease annotations, 97,804 of 280,730 annotations carried patient counts, and 88,951 of these cited a single publication. Of 296 disorder–phenotype pairs with counts from more than one publication, 79 remained comparable after matching onset, sex and modifiers. From the source publications of four cohorts with three disorders, we recovered explicit counts of affected and assessed patients for 62 cohort-level annotations (15 patients, 236 patient–phenotype assessments). German and Japanese *RPGRIP1* cohorts gave comparable assessments, with nystagmus in all four patients of each cohort and cataract in one German patient, but population and care country could not be separated from study and age differences. Replacing 40 existing frequency weights with the recovered values improved the causative-gene rank in four of 12 clinical queries, worsened it in one, and brought no query into the top 10 (Supplementary Tables S21–S24).

## Discussion

The clinical evidence used for rare disease gene identification varies with care setting, and gene ranking is sensitive to its provenance and completeness. In the published cases studied here, four regional groups had lower shares of test-based abnormalities than the EUR reference because their reports contained more bedside findings. The relative composition of finding types was associated with country healthcare expenditure and, most clearly for those of MENA ancestry, with place of care. Restricting the same patients’ profiles to bedside findings alone worsened causative-gene ranking approximately four-fold across all six regional groups. Exomiser and LIRICAL showed the same loss, and in all three methods it exceeded the loss from removing an equal number of findings at random. These findings connect the representation of clinical phenotypes to diagnostic equity: the information available to interpret genomic findings differs across clinical settings.

The evaluation of phenotype-based diagnostic software therefore needs to be contextualized to the healthcare system reporting the findings. Phenotype-matching methods are evaluated for robustness to incomplete or imprecise patient profiles modelled as random noise;^3^ the incompleteness described here is structured by care setting and is present in the reference data as well as in the patient profile. As phenotype matching contributes key evidence to variant classification^20^ and to patient matchmaking,^6^ benchmarks should include routine clinical profiles and bedside-restricted profiles alongside richly characterized published cases, with performance reported by care setting and phenotype depth. Recording the investigations performed and distinguishing an excluded finding from an untested one would help characterize these inputs; Phenopackets already support excluded findings.^21^ Standardized phenotyping can improve consistency,^22^ while prospective evaluation of additional investigations can establish which information most improves clinical diagnosis in each setting.

The lower test share has two components. More bedside findings account for it in abstracts, along the expenditure gradient, and in patients of non-EUR ancestry wherever they were cared for; the number of test-based findings is unchanged in these comparisons. Fewer test-based findings add to it under care in the home region, for MENA and South Asian patients and pooled over the five ancestries, and in South Asian full-text reports. The authors of these reports record the constraint themselves: a resource or access limit is stated in 15% of South Asian and 11% of Latin American full-text reports and 3% of EUR reports, and genetic testing is sent to a foreign laboratory four times as often as in the EUR group. Within a single report, a stated constraint is not associated with fewer test-based findings, so these statements characterize the setting and not the individual profile. The additional bedside findings are examination signs. They are not explained by later presentation, more advanced disease, the route to the genetic diagnosis, the type or length of the report or its publication year, and the journal accounts for one third to one half of the difference. Reports from these settings document the clinical examination more completely; whether this reflects clinical practice, reporting conventions or the patients themselves cannot be determined from published reports.

Composition followed the resources of the health system. It shifted towards bedside findings with lower national healthcare expenditure and, for patients of MENA ancestry, with care in the home region. Laboratory diagnostics become more available with national income,^12^ and imaging and neurophysiological capacity are concentrated in higher-income countries;^23,24^ insurance coverage and screening programmes also shape which abnormalities are detected.^25,26^ Investigation protocol, referral and the selection of findings for publication also determine composition.

National expenditure captures several correlated features of health systems, and the Gulf-country residuals and the different directions of some within-ancestry comparisons show that expenditure is not the sole explanation. The consequence for diagnosis follows from the restriction analysis: gene ranking depends on test-based findings, and when these findings are absent from a profile the causative gene ranks four- to five-fold worse. Profiles without test-based findings occur in practice: half of the solved routine exome records from Saudi Arabia and the United States contained none, and the causative gene ranked about twice as low for these records as for records with at least one. A record without a test-based finding does not show that no test was performed; it is the profile that a diagnostic tool receives.

Provenance also matters when interpreting regional differences in disease presentation. In the case-similarity analysis, phenotyping depth, curation process, reporting group and author region accounted for most of the explained within-gene variation and population for approximately 1%. Phenotyping and reporting context should therefore be included in genotype–phenotype studies. The decomposition leaves most variation unexplained, including potential effects of variants and founder alleles.^15^ Regional phenotype references require evaluation across care settings before their differences can be attributed to population biology or pathological heterogeneity.

Reported heterogeneity among carriers of the same disease allele has been explained by allele-specific residual function, modifiers and polygenic background, second-locus variation, mosaicism, age, sex and environment.^27–30^ All of these act through the patient; our results identify a component that acts through the diagnostic protocol. Patients with the same causative gene are described with a different mix of test–based and bedside findings according to where they were seen. Before a difference in presentation between two cohorts is attributed to a modifier, a founder allele or a population-specific phenotype, it needs to be checked against the investigations available to each cohort.

The effect has consequences for how disease entities are defined. The ClinGen lumping and splitting framework uses phenotypic expressivity as one of four criteria for deciding whether a gene is associated with one disorder or several,^31^ and the dyadic naming convention rests on a stable gene-plus-phenotype pair.^32^ The organ-system shifts we observe, towards head, face, skin and neurodevelopment where bedside findings dominate, and towards metabolites, liver and respiratory findings where laboratory testing is available (Supplementary Figures S1 and S4), are the kind of pattern that would be read as a difference in expressivity if the two cohorts came from different regions. Curation of gene-disease validity should therefore record the care setting of the cohorts it draws on.

The same effect influences the quality of reference resources. HPO and Orphanet frequency annotations are taken from individual published cohorts, often from a handful of patients, and inherit the investigations performed on that cohort. Abstract-derived profiles also had a higher share of test-based findings than curated full-text profiles of the same publications, whereas abstract and full-text shares were similar when one extraction and mapping procedure was applied to both. A frequency drawn from abstracts can therefore differ from a full-text frequency through curation as well as through the investigations performed. A frequency annotation without the investigation protocol of its source cohort is a frequency conditional on an unknown test regime. In our audit of the HPO disease annotations, published count annotations rarely supplied directly comparable, study-specific denominators. Recovering explicit assessments from source cohorts was feasible, but the exploratory update changed few ranks, and the *RPGRIP1* comparison left population and care country inseparable from study and age differences. These results favour retaining assessment and cohort provenance when improving phenotype references; they do not support population-specific frequencies or a demonstrated diagnostic gain from this update.

The gene-ranking experiment has a specific scope, it evaluates phenotype similarity among already diagnosed cases with a represented causative gene, over the full gene set rather than the candidate genes that survive variant filtering in a diagnostic workflow, and its library and annotations derive from the same literature as most of its queries. Published cases are also selected and described for their characteristic presentation, and excluding the query’s own publication and its co-authors does not remove this selection. Absolute recovery rates therefore describe the benchmark, not clinical performance, and the lower recovery of routine clinical profiles cannot be separated from this selection; the paired within-case comparison does not depend on absolute rates.

Bedside data restriction changes both the number and the type of findings and removes mixed or unclassified terms in 37.1% of paired cases. Removing the same number of findings at random accounted for 58% to 75% of the loss on the logarithmic scale; the remaining 1.40- to 1.75-fold reflects the type of finding removed. Exomiser and LIRICAL reproduced both components, but we ran them without variant data, and their reference data include the publications of the query cases. Leave-publication-out filtering removes annotations supported solely by the query publication, with information content fixed from the full annotation resource. Prospective diagnostic yield and performance in patients whose disease is absent from that resource require separate evaluation. The small regional contrasts in this selected benchmark also leave open performance differences in clinical populations with different referral and diagnostic pathways.

Source selection and extraction further limit interpretation. Abstracts provide most cases and retain a selected subset of full-text findings. The South Asian and Latin American test-share differences persist in combined full-text data, with support concentrated in PMC-Patients; Store alone has sparse comparisons and mixed directions. The MENA association rests more heavily on abstracts. Our source-text audits assessed language-model extraction and mapping with a second language model, and the Store benchmark assessed agreement across abstract and full-text sources. The common-workflow comparison additionally holds extraction and mapping constant, but includes only accessible full texts and has two pairs each from South Asia and sub-Saharan Africa. At least one full-text output included literature comparison patients contrary to the prompt. Independent review of 20 publications by two of the authors supported the finding-class, patient, ancestry and place-of-care assignments, and showed that the workflow missed about one fifth of the full-text findings on which both reviewers agreed. With two to four publications per regional group, this review cannot exclude extraction errors that differ between regions. Both reviewers used language models and expert analysis as described in Methods. Their agreement with each other was higher in the 13 documents that both pre-populated (*κ* = 0.92) than in the 27 documents that one of them first extracted manually (*κ* = 0.79), and the agreement of the workflow with their common judgement was 92% in both sets. The documents were not assigned at random to the two procedures, so this comparison is descriptive.

Most abstract cases were assigned to regional groups using place of care when ancestry was unstated, and reporting groups were approximated by last-author names. Age adjustment combined reported age with onset-based fallback, and some uncertainty calculations held the original stratum centering fixed during resampling. Future validation should use independently phenotyped clinical cohorts across health systems, with ancestry, investigations and diagnostic outcomes collected under a common protocol. Such a design can test whether improving the clinical evidence available for genomic interpretation reduces disparities in rare disease diagnosis.

## Methods

### Study design

We compared the recorded phenotypes of patients with the same disease-causative gene between world populations. Every analysis distinguishes four layers: the curation process that converted a report into HPO terms (the corpus), the reporting group, the region of its institution (author region) and the patient’s population. We estimated regional differences at fixed corpus and assessed them using permutations of reporting-group blocks. These contrasts can include differences in biology, care and reporting.

We report each population effect in two versions. The *total* effect holds the corpus fixed and includes local clinical practice. The *patient-carried* effect also holds author region fixed. These are observational contrasts of recorded phenotypes. Author-region adjustment conditions on the location of the reporting institution; ancestry and place of care are examined separately. The Supplementary Methods specify the extraction, evaluation and analysis procedures.

### Patients and data sources

We combined four sources (Supplementary Table S1). The GA4GH Phenopacket Store v0.1.26 contributed 9,517 cases with curated HPO terms (observed features only).^5^ PMC-Patients V2^33^ contributed 6,792 patients with a germline Mendelian disorder and one causal gene among 14,500 summaries that mention an annotated gene (HPO release 2026-01-08)^1^ with variant vocabulary, and 114,313 PubMed case-report abstracts (1980 to 2026) contributed 45,911.

The PAVS database^34^ contributed 2,576 Saudi routine clinical exome cases,^14,35,36^ 1,278 Saudi literature cases and 124 US routine clinical exome cases.^37^ The 66,198 case entries (46,739 publications, 4,769 genes) are represented as GA4GH Phenopackets^21^ with origin, place of care and provenance as subject extensions. The three literature corpora contain 51,895 entries assigned to the six regional groups; each comparison retains only eligible strata containing both groups. Store and PMC-Patients share 51 publications, whereas the abstract corpus excludes publications in the other corpora. Entries curated from the same publication in different corpora are retained, so the combined count describes case entries.

### Extraction and HPO normalization

For the PMC-Patients and abstract corpora we used Qwen3.8-27B (FP8 weights),^38^ served locally with vLLM v0.28.0, temperature 0 and reasoning disabled. Prompts requested JSON and restricted extraction to information stated in the text; returned JSON was parsed by the client. The model listed each patient with a Mendelian diagnosis, the causal genes, observed findings as verbatim phrases, sex, age, ancestry, place of care and consanguinity.

We mapped each phrase to HPO with a reimplementation of RAG-HPO.^39^ We indexed 62,925 HPO labels, synonyms, definitions and RAG-HPO phrases with BGE-small. Candidate classes were retrieved separately from the phrase and the model’s proposed label, using each class’s best-matching indexed entry, and supplemented with exact matches and parents; the model chose the candidate with the same meaning or the closest more general one.

We evaluated extraction against the supplied text, HPO mapping, and agreement with independently curated full-text phenotypes separately (Supplementary Table S2). A second language model, Claude Sonnet 5.5 (claude-sonnet-5-5), judged 120 abstract cases (20 per regional group, one case per publication; 521 phrases) and an earlier sample of 60 PMC-Patients cases (887 phrases). Region labels and author metadata were withheld from the judges; geographic information within the source text remained visible. Precision was the proportion of extracted phrases judged correct; recall was the number judged correct divided by that number plus the findings the judge identified as missed. Abstract extraction had precision 93.7% and recall 92.2%; recall was 89.1% for test-based and 95.7% for bedside findings. Among correctly extracted abstract phrases, 80.3% of mappings were judged exact and 14.5% correct but broader. The PMC-Patients extraction audit had precision 98.4% and recall 90.4%; its mapping assessment concerned the earlier lexical mapper.

We also ran the abstract workflow on Store publications and compared extracted and curated HPO sets in 1,019 publication–gene units and 400 units containing one patient on each side. This comparison measures agreement between abstract-derived and full-text-derived profiles among units with nonempty profiles on both sides. To separate source text from extraction process, we subsequently applied one source-neutral prompt and mapping procedure to 110 publications sampled before access checks, of which 59 yielded abstract/full-text pairs (41 lacked a PMC full text and 10 retrievals failed). We compared publication-level phenotype unions and a subset with one individual in each model output, using 5,000 publication bootstrap draws. The Supplementary Methods specify sampling, failure handling and mapping provenance.

Two authors (M.A. and P.N.S.) independently reviewed 20 of these publications: up to four per regional group, drawn at random (seed 20261031) from the pairs with both sources available (four each for EUR, MENA, East Asia and Latin America, two each for South Asia and sub-Saharan Africa). The abstract and the full text were presented as 40 separate documents in random order, and model output and regional assignment were withheld. For each document the reviewers recorded every finding of an eligible patient with its HPO class, whether it was present or explicitly absent, and how it was established in that report (history, examination, laboratory, imaging, physiological test, pathology, mixed or unclear), and for each patient the causal gene, allelic state, ancestry and country of care. We compared present HPO classes per document, counting a class as matched when the other side contained the same class, an ancestor or a descendant below the organ-system level. Finding-class agreement used findings recorded as present with a single stated basis, grouped as bedside or test-based. Intervals are from 2,000 bootstrap resamples of publications. For one abstract, neither reviewer recorded a finding with an HPO class. P.N.S. used Claude Opus 5.5 (Anthropic) to pre-populate the review sheets for all 40 documents before manual review of the source documents. M.A. extracted the findings of 27 documents manually and started from findings pre-populated by gpt-6.1-sol (OpenAI, accessed through Codex) for the other 13. M.A. also used the same model to check HPO mappings in all documents, including the 27 extracted manually. Each reviewer checked the proposed entries against the source document, correcting, deleting and adding findings. Neither model produced the workflow output under review. The reviewed workflow output is that of the common-workflow comparison, produced with the same language model as the abstract and PMC-Patients corpora and the source-neutral prompt; the review therefore assesses this procedure and not the corpus-specific extraction runs. The reviewers’ records are available with the archived data.

### Test-based and bedside findings

We classified each HPO class, once and independently of the cases in which it occurs, by how a clinician normally establishes the finding. The language model (Qwen3.8-27B, temperature 0, reasoning disabled) received batches of 25 classes (identifier, label and the first 300 characters of the definition) and assigned one of seven classes defined with examples in the prompt (Supplementary Table S3; full prompt in the Supplementary Methods): symptom or history, clinical examination at the bedside, laboratory, imaging, instrument-based physiological test, pathology, or mixed.

Of the 11,792 HPO classes observed in the corpora, 7,341 were test-based (laboratory, imaging, physiological test, pathology), 3,858 bedside (3,066 clinical-examination signs and 792 symptoms), 569 mixed and 24 unclassified; mixed and unclassified classes enter no count. With *T_i_*, *B_i_*, *S_i_* and *H_i_* the numbers of distinct test-based, bedside, sign and symptom classes among the observed classes of case *i* (*B_i_* = *S_i_* + *H_i_*), the share of test-based findings and the symptom share of bedside findings are

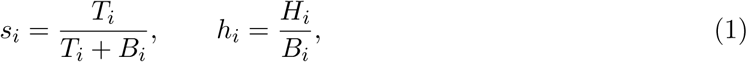

and the count outcomes are log(1+*n*) of each count, overall and within each organ system (a child of *Phenotypic abnormality*, HP:0000118, with findings in at least 200 cases). A case with no classified finding has *s_i_*= 0 (2.5% to 4.8% of cases per population); the pooled place-of-care, interaction, corpus-replication and country-resource analyses exclude such cases. Excluding these cases from the main comparison changed the regional test-share differences by 0.0 to 0.9 percentage points (Supplementary Table S6). The share describes the composition of recorded abnormalities; counts of investigations performed were unavailable.

### Populations, place of care and reporting groups

We assigned each case to one of six populations (Table 1) from the patient origins stated in the source article (Store), the origin stated in the summary (PMC-Patients) or the stated ancestry (26.6% of abstract cases) and otherwise the country of care. Pakistan and Afghanistan were grouped with MENA; Supplementary Table S16 repeats the main comparison with them in South Asia. Author region is the region assigned from the first author’s affiliation or, in abstract retrieval when that affiliation was missing, the first available author affiliation. The EUR geographic group includes Europe, North America, Australia, New Zealand, Israel and Russia; we use the same definition for EUR-group care. A reporting group is the set of publications that share a last author; the 46,739 publications form 24,942 groups.

To separate ancestry from place of care we used abstract and PMC-Patients cases with both stated. For each non-European ancestry we compared patients cared for in their own region and patients cared for in the EUR geographic group with the reference (European or unstated ancestry, cared for in the EUR geographic group) and with each other, separately and pooled over the five ancestries, with ancestry in the stratum key whenever two non-reference groups are compared.

### Comparison between populations

We compared each regional group with cases in the EUR reference group on the Store, PMC-Patients and abstract corpora; PAVS contains no European cohort curated in the same way. Strata *k* were gene *×* corpus (total effect) or gene *×* corpus *×* author region (patient-carried effect), and only strata with both populations were used. With *n*_1_*_k_* and *n*_2_*_k_* cases and outcome means *ȳ*_1_*_k_* and *ȳ*_2_*_k_*, the Mantel-Haenszel difference^40^ is

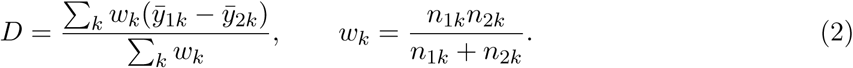

Outcomes were the case-level outcomes above and the presence of each HPO class in the case’s ancestor closure (classes in at least 10 cases).

We permuted population labels between reporting groups within strata,^41^ using one block for each reporting-group–label combination within each stratum. Blocks exchange labels independently across strata, preserving co-assignment within each block. From *R* = 2,000 permutations *D*^(^*^b^*^)^ with mean *D̄* we report the excess *D − D̄* and

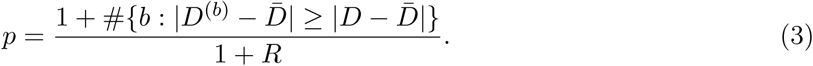

The ancestry and place-of-care contrasts used the same statistic within gene *×* corpus strata. The replication within the full-text corpora used 1,000 permutations and Benjamini-Hochberg *q* over the five populations; the abstract-versus-full-text difference in test share used 5,000 label permutations and 2,000 bootstrap resamples of publication–gene units.

### Age- and sex-matched comparisons

Age and sex were controlled by exact stratification. Age at report, or the HPO onset class when age was missing, gave four bands: infant (below 1 year, including neonates), child (1 to 11 years), adolescent (12 to 17) and adult (18 or older); sex was taken as stated. The age-adjusted version used gene *×* corpus *×* age band as stratum key, so that each patient was compared only with EUR patients of the same gene, corpus and age band; the sex-adjusted version used sex in the same way. Cases without an age band (37% to 45% per population) or without stated sex (28% to 36%) were excluded from these versions (Supplementary Table S4).

To test whether the deficit differs between subgroups, we computed all subgroup estimates from one set of 2,000 joint permutations within these strata, so that the difference between two subgroup excesses (for example males minus females) has its own permutation distribution and p-value (equation (3)).

### Healthcare expenditure of the country of care

We used the 41,155 abstract and PMC-Patients cases with one place-of-care country covered by World Bank indicators (103 countries). The covariate *x_c_* is the country’s mean log_10_ health expenditure per capita in the publication years of its cases; GDP per capita at purchasing power parity and physician density were analysed in separate models. Values came from the publication year or the nearest available year in 2000–2023; every publication had a recorded year. With outcome and covariate demeaned within gene *×* corpus strata (*ỹ_i_*, *x̃_i_*), the slope per 10-fold covariate is

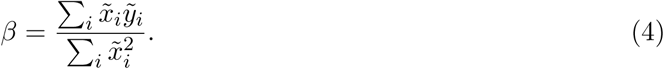

We permuted *x_c_* between countries 2,000 times. The reported 95% intervals use 500 country-resampling weights applied to the originally demeaned outcome and covariate, with the original stratum means held fixed. To measure how much of each population difference the covariate accounts for, we regressed *ỹ_i_* on population indicators (reference EUR) with and without *x̃_i_*.

### Phenotypic similarity and co-reporting

With *N* cases and *N_t_* cases whose ancestor-closed HPO set contains class *t*, the information content is IC(*t*) = *−* log_2_(*N_t_/N* ) and the Resnik similarity^42^ of two classes is *r*(*t, u*) = max*_a∈_*_anc(_*_t_*_)_*_∩_*_anc(_*_u_*_)_ IC(*a*). Cases *i* and *j* with HPO sets *P_i_* and *P_j_* have the symmetric best-match similarity *S_ij_*, normalized by the mean *µ_i_* and standard deviation *σ_i_* of each case’s similarities to all other cases:

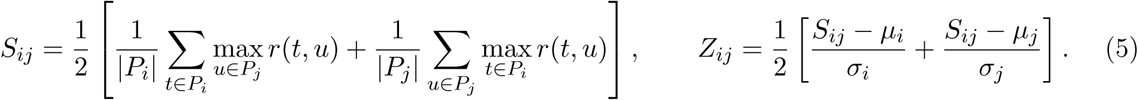

We modelled cross-publication pairs of cases with the same causative gene using gene fixed effects, phenotype depth, corpus combination, reporting group, author region and population. The Supplementary Methods specify this pair model, its reporting-group permutations and fixed-centering bootstrap, the within-gene variance decomposition, and the organ-system co-reporting analysis.

### Gene identification

Each of 51,167 cases of the six populations (Store, PMC-Patients, abstracts) ranked its causative gene among the 5,193 annotated genes by the best-match similarity (equation (5)) between the case’s HPO classes and the gene’s annotation profile, with information content over genes, IC*_G_*(*t*) = *−* ln(*G_t_/G*), where *G_t_* of *G* genes carry *t* or a descendant. Annotations supported only by the case’s own publication were removed for that case (leave-publication-out), while information content remained fixed at its full-annotation value. Cases required a causative gene represented in the annotation set and at least one valid HPO class. Genes were ranked by decreasing similarity, with ties broken by gene symbol; the annotation-free and frequency-aware rankings below use midranks instead (equation (6)), and each rule applies identically to every population and to every profile of a case. Each case was ranked with all its classes, with its bedside classes only and with its test-based classes only. Coverage is the fraction of the case’s classes that equal or lie below a class annotated to its gene below organ-system level; population differences were tested as in equations (2) and (3).

Let 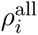 and 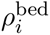 denote the causative-gene ranks with all and bedside findings, respectively. For case *i* with both kinds, the change on restricting the profile to bedside findings is 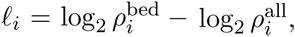, averaged within each population with a 95% confidence interval from 1,000 bootstrap resamples of cases. The paired comparison includes 25,234 cases. The full profile includes mixed and unclassified findings, so bedside restriction removes these as well as test-based findings in 9,353 cases (37.1%). The comparison changes both the number and type of findings. Its rank ratio is 2*^ℓ̄^*, the geometric mean of the paired rank ratios. As a control for the number of findings removed, each paired case was also ranked with a random subset of its findings of the same size as its bedside profile (one draw per case, seeded by the case identifier); the ratio of the bedside-only rank to the random-subset rank isolates the effect of finding type at matched profile size.

The same three profiles of each paired case (all findings, bedside findings, random subset) were also ranked with Exomiser 15.1.0 (phenotype data release 2512) and LIRICAL 2.4.2 (data downloaded on 11 November 2026), without variant data.^2,3^ Exomiser used its phenotype-only preset (OMIM and hiPhive prioritisers) in two configurations: the default, which combines human, mouse and zebrafish phenotypes with protein interactions, and a human-only configuration. Genes were ranked by the Exomiser gene phenotype score. LIRICAL ranks diseases; each gene received the highest post-test probability among its diseases. Ties received midranks, and a causative gene without a positive score received the midrank of all such genes. Cases whose causative gene was absent from a tool’s gene set were excluded for that tool (247 cases for Exomiser, 141 for LIRICAL). Neither tool allows leave-publication-out filtering. The paired statistics were computed as for our measure (Supplementary Methods).

In a second, annotation-free ranking, each case *u* queried all literature cases without its own publication and publications sharing an author, each gene *g* was scored by its most similar library case, 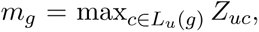 using the normalized similarity *Z* of equation (5). Queries required at least one eligible library case of their causative gene, and the rank of that gene *g_u_* is

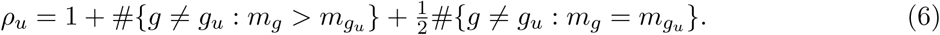

Routine clinical PAVS records were used only as queries and required a source-reported solved diagnosis: 1,260 of 1,601 solved Saudi records were rankable (313 undetermined, 661 unsolved and one unknown-status record were excluded), as were 121 of 124 US records. Clinical records were never members of the library. We compared the solved Saudi routine records with Saudi literature cases of the same causative gene from the same database, and both routine cohorts with the published cases of the other corpora (Supplementary Table S15), in the number of test-based and bedside findings per case, the proportion of cases without a test-based finding and the test share; gene strata were weighted by their number of routine records, and intervals are from 2,000 bootstrap resamples of genes.

### Diagnostic context of the source reports

We extracted the diagnostic context of the source documents with the language model used for phenotype extraction (Qwen3.8-27B, temperature 0), one request per document: the 39,053 abstracts of the abstract corpus and the 6,792 PMC-Patients patient summaries. The prompt requested, as stated in the text only, the report type and focus, the mode of ascertainment, whether a clinical diagnosis preceded the genetic test and on what basis, the genetic methods and testing site, ages at onset, diagnosis and report, disease stage, treatment, consanguinity and affected relatives, the investigation types described with normal or abnormal results, the detail of the physical examination, and verbatim statements that an investigation was not done or that resources or access were limited (Supplementary Methods). The model returned a valid answer for 45,836 of the 45,845 documents. Each case received the answer for its document. Regional groups were compared with EUR among cases of the same causative gene by least squares with gene fixed effects, with 95% intervals from 500 bootstrap resamples of genes; adjusted estimates added report length, 16 report features, publication year or journal fixed effects.

### Source, genetics and frequency sensitivity analyses

We repeated regional phenotype and ranking comparisons separately within each corpus and estimated paired bedside-restriction effects with publication and reporting-group bootstrap intervals. Exploratory gene-specific comparisons required at least ten cases and three publications per group after matching. Besides corpus, separate versions matched author region, care country with stated origin, disease subtype and allelic state, disease-linked inheritance, or reported protein-consequence class. The Supplementary Methods give eligibility, permutation and multiplicity rules and distinguish descriptive variant syntax from molecular mechanism.

We also audited HPO disease-annotation frequencies and their source references. An exploratory update used explicit affected/assessed denominators from four source cohorts for three disorders, preserving unassessed findings and family relationships. Of 18 clinical queries for these disorders, 12 remained after excluding five unsolved or undetermined cases and one case outside the target subtype. A prespecified frequency-weighted best-match similarity compared five reference arms over 4,891 candidate genes, with fixed information content: three arms with identical phenotype support (unweighted, existing frequencies, and updated weights for 40 existing disorder–term pairs), and two arms that separately added 12 new positive associations, with and without frequency weights. Evaluation publications and known matching reporting groups were excluded from all reference arms. Source curation, identity uncertainties, cohort sensitivities and scoring equations are specified in the Supplementary Methods.

### Multiple testing

We computed Benjamini-Hochberg *q*-values^43^ within specified families: for *m* ordered p-values *p*_(1)_ *≤* … ≤ *p*_(*m*)_,

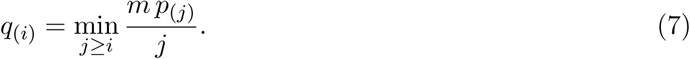

The families (one per outcome group and analysis version) are listed in the Supplementary Methods. Permutation p-values have a floor of 1*/*(1 + *R*), so the smallest observed *q* is 0.0012 among the total case-level outcomes, 0.00075 among the nine country-level tests and 0.0075 among the similarity contrasts. In tables, * marks *q <* 0.05 and ** *q <* 0.01.

### Ethics

This study analysed previously published, de-identified case reports and patient summaries, together with the PAVS database, which aggregates de-identified genotype-phenotype data from published studies. No patients were contacted, no new data were collected from individuals, and no identifiable information was accessed. All data are publicly available. The study therefore did not require approval by an institutional review board or informed consent.

### Use of large language models

Language models served as analysis instruments: Qwen3.8-27B for phenotype extraction, finding classification and extraction of the diagnostic context of the source reports; and Claude Sonnet 5.5 as an extraction judge, as described above. The two reviewers pre-populated their review sheets with Claude Opus 5.5 (40 documents) and gpt-6.1-sol (OpenAI; 13 documents, and checks of HPO mappings) before checking each entry against the source and the source against entries for accuracy and omission. In addition, the authors used Claude (Anthropic), through Claude Code, to draft and edit text and to write and review analysis code. The authors reviewed and edited all content and take full responsibility for the content of the publication.

## Supporting information

Supplementary Methods, Results, Tables and Figures

## Data Availability

All data produced in the present study are available online. The 66,198 phenopackets, case tables and per-test outputs generated during the current study are available in the code repository at https://github.com/bio-ontology-research-group/population-phenotype-differences under CC BY 4.0; records derived from PMC-Patients are additionally subject to the CC BY-NC-SA 4.0 licence of PMC-Patients. An archived release is deposited at Zenodo (https://doi.org/10.5281/zenodo.24740669). The underlying code is available under the BSD 3-Clause licence in the same repository and Zenodo release.

https://zenodo.org/records/24740669

https://github.com/monarch-initiative/phenopacket-store/releases/tag/0.1.26

https://huggingface.co/datasets/zhengyun21/PMC-Patients

https://www.nature.com/articles/s41597-026-08510-7

https://hpo.jax.org/

## Code availability

The underlying code for this study is available under the BSD 3-Clause licence at https://github.com/bio-ontology-research-group/population-phenotype-differences and in the archived Zenodo release at https://doi.org/10.5281/zenodo.24740669.

## Data availability

The 66,198 phenopackets, case tables and per-test outputs generated during the current study are available in the code repository at https://github.com/bio-ontology-research-group/population-phenotype-differences under CC BY 4.0; records derived from PMC-Patients are additionally subject to the CC BY-NC-SA 4.0 licence of PMC-Patients. An archived release is deposited at Zenodo (https://doi.org/10.5281/zenodo.24740669).

## Acknowledgements

This work was supported by funding from King Abdullah University of Science and Technology (KAUST) Office of Sponsored Research (OSR) under Award Nos. URF/1/5041-01-01, REI/1/5235-01-01, REI/1/4938-01-01 and REI/1/5659-01-01. The funder played no role in study design, data collection, analysis and interpretation of data, or the writing of this manuscript. We acknowledge the KAUST Supercomputing Laboratory.

## Author contributions

RH conceived and designed the study. AA developed the software and performed the investigation. MA and PNS curated the data and provided clinical validation. PNS and RH supervised the work. RH acquired funding and wrote the first draft. All authors reviewed and edited the manuscript and approved the final version.

