## Supplementary Methods, Results, Tables and Figures for "The phenotypic evidence used for rare disease gene identification varies with patient healthcare setting"


### Contents



**Supplementary Methods** **2**

- Study design 2
- Case corpora 2
- Language-model extraction and HPO normalization 3
- Evaluation of extraction, mapping and finding classification 4
- Patient population, place of care, age and reporting group 7
- Test-based and bedside findings 8
- Comparison of class frequencies and case-level outcomes 9
- Age- and sex-matched comparisons 9
- Phenotypic similarity and its decomposition 10
- Organ-system co-reporting 11
- Health expenditure of the country of care 11
- Gene identification 13
- Figures of class-level shifts and similarity 15
- Source-specific comparisons and paired extraction 16
- Gene-specific regional comparisons 17
- Frequency provenance and assessment denominators 17
- Exploratory frequency-aware ranking 18
- Multiple testing 20
- Software, code and data 20

**Supplementary Results** **21**

- Finding classes, age and organ systems 21
- Country-level residuals 21
- Curation, reporting group and population in case similarity 21
- Source-specific estimates and common-workflow extraction 22
- Genetic resolution and limits of regional comparisons 22
- Frequency provenance and exploratory ranking 23

**Supplementary Tables** **25**

**Supplementary Figures** **38**

### Supplementary Methods

#### Study design

We estimated differences in the published or recorded phenotypes of patients from two regional groups while holding the curation corpus fixed, and assessed them using permutations of reporting-group blocks. The corpus identifies the process that converted a report into Human Phenotype Ontology (HPO) classes. These regional contrasts can include genetic differences and differences associated with the health system, such as newborn screening,[1] vaccination, referral pathways and the resources of the place of care. To separate these sources, every analysis distinguishes four layers: the curation process (the corpus), the reporting group, the region of the reporting group's institution (author region) and the patient's population.

We report each population effect in two versions. The *total* effect holds the corpus fixed and leaves author region free, so it includes local clinical practice. The *patient-carried* effect also holds author region fixed and draws its exchangeable comparisons from strata with more than one patient-population label within an author region. We interpret it as an author-region-conditioned association. Frequency and case-similarity analyses compare individual cases; the gene-annotation benchmark separately compares cases with annotated gene profiles.

#### Case corpora

We combined four corpora of patients with a single causative gene (Table S1). The curation process differs between corpora and is constant within each.

The GA4GH Phenopacket Store release v0.1.26[2] contributed 9,517 cases from 1,583 publications and 622 genes, with HPO classes curated by the Store team. We used observed phenotypic features only and discarded features recorded as excluded.

PMC-Patients V2[3] contains 250,294 patient summaries from 210,069 open-access articles. We kept 14,500 summaries (12,979 articles) that mention the symbol of a gene annotated in the HPO annotations (HPOA, release 2026-01-08)[4] together with variant vocabulary. A language model (below) decided for each summary whether it describes a patient with a germline monogenic disorder whose causal gene is identified, and extracted the causal genes, observed and explicitly absent findings as verbatim phrases with a proposed HPO label, sex, age, stated origin and consanguinity. Of 7,013 summaries classified as Mendelian, 6,792 had exactly one causal gene after HGNC alias and previous-symbol normalization (6,001 publications, 1,661 genes).

PubMed abstracts provided the largest corpus. We queried PubMed E-utilities for `"case reports"[pt] AND hasabstract AND english[la]` combined with any of the title or abstract words mutation(s), variant(s), homozygous, heterozygous, hemizygous, de novo, exome or genome sequencing, for publication years 1980 to 2026, splitting the query by year and month to stay under the E-utilities record limit. After exclusion of publications represented in the other corpora, the downloaded corpus contained 114,313 abstracts with author affiliations, of which 64,102 mentioned an HPOA gene symbol. The language model listed every patient with a germline Mendelian diagnosis in each abstract, with causal genes, observed findings, sex, age, age at onset, ancestry, place of care, migrant status and consanguinity. Affected relatives described only jointly formed one entry. Four abstracts failed; 42,173 abstracts described Mendelian patients, and 45,911 patients had a single causal gene (39,053 publications, 4,132 genes).

The PAVS database[5] contributed three cohorts: Saudi routine clinical exome cases from two multicentre and institutional studies (2,576 cases),[6–8] Saudi literature cases curated by the PAVS team (1,278 cases, 157 publications) and US routine clinical exome cases (124 cases).[9] The PAVS records derived from the DDG2P gene panel are gene annotations and were excluded.

Store and PMC-Patients share 51 publications. Their separately curated entries were retained; abstract-corpus publications have no overlap with those of Store, PMC-Patients or PAVS. Cross-publication similarity and retrieval analyses exclude same-publication matches, while frequency comparisons stratify by corpus. We did not perform identity linkage of patients across publications or corpora. In total the corpora contain 66,198 case entries from 46,739 distinct publications and 4,769 genes; 65,702 cases had a gene and at least one valid HPO class and entered the similarity analyses. We converted every case to a GA4GH Phenopacket v2;[10] all 66,198 phenopackets pass a strict protobuf parse, with patient origin, place of care, migrant status, onset and provenance stored as subject extensions and countries mapped to GAZ classes.[11,12]

#### Language-model extraction and HPO normalization

Extraction, HPO candidate selection and finding classification used Qwen/Qwen3.8-27B-FP8,[13] served locally with vLLM v0.28.0 through an OpenAI-compatible interface. Requests used temperature 0 and disabled reasoning. Task-specific system and user prompts requested JSON and restricted extraction to stated information. Responses were parsed as JSON after locating the returned object or list. The client retried transport failures up to four times and retained unsuccessful parsing outcomes for resumable processing. Prompt templates and parsing code are released in `pmcp_extract.py`, `qwen_tasks.py` and `store_origin_extract.py`.

PMC-Patients extraction used at most 30,000 characters of each patient summary and 3,000 output tokens. A separate pass extracted ancestry and place of care from the summary with the article title and affiliation countries, using at most 600 output tokens. Abstract extraction used the title, affiliation countries and at most 12,000 abstract characters, with 2,500 output tokens. The prompts excluded somatic tumour mutations, pharmacogenetic findings, risk alleles, aneuploidies and large copy-number syndromes; single-gene deletions and intragenic copy-number variants were eligible. They requested observed abnormalities and excluded disease names, genetic findings, treatments and normal results. PMC-Patients extraction stored explicitly absent findings separately. Only observed findings entered the analyses. Cases were retained after normalizing HGNC approved, alias and previous symbols when exactly one causal gene remained.

Store and PAVS cases carry curated HPO identifiers. For the two language-model corpora we mapped each phrase to HPO release 2026-01-08 with a reimplementation of the RAG-HPO design.[14] The index holds HPO labels, exact, related and narrow synonyms (broad synonyms excluded), the first sentence of each definition and the 3,079 add-on phrases distributed with RAG-HPO, 62,925 entries in total, embedded with BGE-small (bge-small-en-v1.5)[15] and L2-normalized. For each phrase we scored each HPO class by its highest cosine similarity across indexed entries and retrieved the 15 highest-scoring classes separately for the verbatim phrase and the model's proposed label, added classes whose label or exact synonym matches either string after lower-casing and removal of punctuation (score 1), kept the 20 highest-scoring classes and added up to six parents of the five best. A phrase identical to a label or exact synonym was accepted directly; otherwise the model chose one listed candidate with the same meaning or, failing that, the closest more general candidate, and could return none. The selection prompt included each candidate's label, parent labels and up to 160 characters of its definition. Selection responses were restricted to listed candidates; an unlisted identifier was converted to an unmapped result. The output-token limit was $200 + 40b$ for a batch of $b$ phrases (10 phrases in the archived abstract-selection jobs). Phrase–proposed-label pairs were cached and reused, including between the PMC-Patients and abstract corpora. We replaced alternative identifiers by primary identifiers and removed obsolete classes in the term-analysis inputs; mapped classes were deduplicated within a case.

#### Evaluation of extraction, mapping and finding classification

We assessed phrase extraction against the input text, mapping of extracted phrases to HPO, finding classification, and agreement with Store full-text curation as separate tasks (Table S2). For the source-text audits, Claude Sonnet language-model judges received the source text and extracted phrases with their HPO assignments. The abstract sample contained 120 cases, 20 from each of the six regional groups, with one case per publication (random seed 2026), shuffled into four batches of 30. Judges saw titles and abstracts. The earlier PMC-Patients sample contained 60 cases, 20 each from MENA, EASIA and EUR, shuffled into three batches of 20; judges saw the patient-summary text. Population labels, author lists and affiliations were withheld, while geographic cues in the text remained available. The judges were Claude Sonnet 5.5 (`claude-sonnet-5-5`) agents; the verbatim prompts, sampling and batch assignment, inference settings and the absence of an adjudication step are documented in `docs/audit_prompts/` of the code repository.

For each phrase, judges assessed extraction as correct, unsupported by the text, negated or normal, belonging to another person, or not a phenotype. They separately assessed HPO mapping as exact, correct but broader, too specific, wrong or unmapped, and assigned the means by which the finding was established. They also listed missed abnormalities stated in the text and classified each by how it was established. Let $C$ be the number of correctly extracted phrases, $E$ the number of all extracted phrases and $M$ the number of judge-identified missed findings. We computed micro-averaged precision $C/E$ and recall $C/(C + M)$ over phrases, overall and by regional group. Finding-type recall used the judge's per-mention categories for both extracted and missed findings. Mapping proportions used correctly extracted phrases as their denominator. These estimates are conditional on the sampled retained cases and the findings identified by the judge.

The abstract audit contained 488 correct phrases among 521 extracted phrases and 41 missed findings, giving precision 93.7% and recall 92.2%. Of the 488 correct phrases, 392 mappings were exact, 71 broader, 7 too specific and 18 wrong. The PMC-Patients audit contained 873 correct phrases among 887 extracted phrases and 93 missed findings, giving precision 98.4% and recall 90.4%. Its HPO mapping results describe the lexical mapper used in that audit. Test share among extracted findings used correctly extracted phrases; the corresponding source-text share added the judge-identified missed findings. These phrase-level shares are distinct from the main analysis’s per-case shares of unique HPO classes.

Mapper development used 859 correctly extracted PMC-Patients phrases with an audit-derived reference class. The reference was the original class when the judge accepted the mapping as exact, and the judge’s proposed class otherwise. Retrieval recall counted whether this class appeared in the union of the top 15 classes retrieved from the phrase and the proposed label (95% for BGE-small). For the 254 phrases on which the lexical and dense-retrieval mappers disagreed, a separate blind pairwise judgement presented mappings in randomized order. Acceptable mappings included exact and correct broader assignments (84.3% for the dense-retrieval mapper, 51.6% for the lexical mapper). These checks informed mapper selection and constitute development evaluations. The final mapper resolved 92.1% of PMC-Patients phrases and 94.3% of abstract phrases.

We evaluated finding classification by comparing the fixed class assigned to an HPO term with the abstract judge’s per-mention category. Among 450 phrases with categories on both sides, agreement was 94.2% for test-based versus bedside and 84.4% for the exact finding category. These audits measure agreement with a second language model. The audits evaluated findings in retained cases.

Two authors (M.A. and P.N.S.) independently reviewed 20 publications of the common-workflow comparison, each as abstract and as full text (40 documents; Table S2f–h). Publications were drawn at random within regional group (`prepare_human_review.py`, seed 20261031; up to four per group), the 40 documents were shuffled and given neutral identifiers, and model output and regional assignment were withheld. Reviewers recorded each finding of an eligible patient with a source phrase, status (present, explicitly absent or uncertain), HPO class and observation basis in that report (history, examination, laboratory, imaging, physiological test, pathology, mixed or unclear), and each patient or aggregate with causal gene, variant, allelic state, ancestry and country of care. Before scoring we trimmed and lower-cased the controlled fields, wrote one row per HPO identifier where a cell listed several, and kept a single stated basis when the other value in a cell was “unclear” (`clinician_review_normalize.py`); 926 of 950 and 816 of 838 finding rows carried an HPO class in our release. HPO classes recorded as present were compared per document with the exact and lenient rules defined below; the reviewers’ agreed classes are those of either reviewer with a lenient match in the other’s record of the same document, and workflow precision counts a match with a class of either reviewer. Finding-class agreement used classes recorded as present with a single basis, grouped as bedside (history, examination) or test-based (`clinician_validation.py`, `clinician_agreement.py`). The test share of a document under a reviewer’s basis required at least three such findings. Ancestry and care entries were mapped to regional groups with the rule used for the case tables (`clinician_validation_patients.py`). Intervals are from 2,000 bootstrap resamples of publications. Both reviewers and the workflow recorded 43 individual patients, with the same number in each of the 40 documents. Allelic state, ancestry region and care region never conflicted between the workflow and a reviewer; differences were entries stated by one side only (for the care region, 3 documents with a region from P.N.S. only and 11 with a region from the workflow only against M.A., who recorded a care country for 7 patients). For one abstract neither reviewer recorded a finding with an HPO class. P.N.S. used Claude Opus 5.5 (Anthropic) to pre-populate the review sheets for all 40 documents. M.A. extracted the findings of 27 documents manually and started from findings pre-populated by `gpt-6.1-sol` (OpenAI, accessed through Codex) for the other 13. M.A. also used the same model to check HPO mappings in all documents, including the 27 extracted manually. Each reviewer checked the proposed entries against the source document, correcting, deleting and adding findings. In the 27 documents that M.A. first extracted manually, the reviewers agreed on the basis for 91.6% of 251 findings ($\kappa = 0.79$, 95% interval 0.66 to 0.89) and the workflow class agreed with their common judgement for 92.0% of 224 findings ($\kappa = 0.80$, 0.70 to 0.89); in the 13 documents that both reviewers pre-populated, the values were 96.5% of 141 ($\kappa = 0.92$, 0.88 to 0.97) and 92.4% of 131 ($\kappa = 0.84$, 0.68 to 0.94). Ten findings in one sheet carried the identifier of an adjacent document; they were identified by comparing source phrases with the documents and corrected by the reviewer. The corrections are listed with the archived review data. Case eligibility and the frequency statements recorded by one reviewer were not scored, and disagreements between the reviewers were not adjudicated.

For comparison with an independently curated resource, we ran the abstract workflow on Store publications: 1,488 had an abstract, 1,444 were parsed, and 93.7% of 5,477 extracted phrases were mapped. Evaluation retained publication–gene keys present on both sides with at least one valid, nonobsolete HPO class. The publication–gene analysis took the union of observed classes across patients with the same gene within a publication (1,019 units from 1,017 publications). The single-patient analysis retained keys with exactly one nonempty patient profile on each side (400 units). These matching rules condition the evaluation on successful, overlapping profiles. Store and extracted profiles were compared after alternative-identifier normalization and class deduplication.

For predicted classes $P$ and curated classes $G$, exact precision was $|P \cap G|/|P|$ and exact recall $|P \cap G|/|G|$. Lenient precision counted a predicted class with at least one equal, ancestor or descendant class in $G$; lenient recall applied the same rule to each curated class against $P$. Exact matches were accepted directly. For non-exact matches, the ancestor class had to lie below the root and its direct organ-system children. Matching allowed multiple classes on one side to match one class on the other. Counts were pooled across units for micro-averaged precision and recall, and $F_1 = 2\,\text{precision}\,\text{recall}/(\text{precision} + \text{recall})$ used the resulting precision and recall. Regional breakdowns used the modal Store population label for each publication–gene unit. Finding-type recall used the class of the curated term. This benchmark measures agreement between abstract-derived and full-text-curated phenotypes, combining source-text coverage and extraction or mapping differences.

We assessed regional robustness by repeating the test-share contrast separately in Store, PMC-Patients, their combination and the abstract corpus, excluding cases without classified findings. Each contrast used gene × corpus strata and 1,000 permutations between reporting-group–label blocks; the five combined full-text contrasts formed one Benjamini–Hochberg family. For the abstract-versus-Store comparison, we calculated the extracted-minus-curated test share for each publication–gene unit with a defined share on both sides, then compared its mean between each regional group and EUR. We used 5,000 unit-label permutations and 2,000 bootstrap resamples of units within each regional group. These checks assess corpus dependence and source-text selection separately from phrase extraction accuracy.

#### Patient population, place of care, age and reporting group

We assigned each case to one of the six populations defined in Table S1. For the Store, the language model read each source article (Europe PMC open-access full text, 174 Wiley full texts obtained through text and data mining, otherwise the abstract) and listed patient origins; the article label is the majority population of the patients, weighted by their number, and MIXED when the majority was below 70%. For PMC-Patients, origin stated in the patient summary took precedence over the article label. For abstracts, the population is the stated ancestry when given (12,227 cases, 26.6%) and otherwise the population of the country of care (33,684 cases). The South Asian, Latin American and African populations were split from a residual category by country and ethnonym lists applied, in order, to patient origin, ancestry text, place of care and publication-level origin.

Author region is the population region assigned from PubMed affiliation countries. In the abstract retrieval parser, this is the first author's country when that author has an affiliation; otherwise it is the country parsed from the first available author affiliation. A reporting group is the set of publications sharing a last author (lower-cased surname and initials); a publication without an author list forms its own group. The 46,739 publications fall into 24,942 groups; the largest holds 94 publications. Distinct authors with identical names can be merged, and name variants can split one author across groups. The group definition approximates reporting-group dependence.

For the analyses of place of care we classified abstract and PMC-Patients cases by stated origin or ancestry and place of care. EUR-group care uses the full EUR geographic definition: Europe, North America, Australia, New Zealand, Israel and Russia. The setting code gives a stated geographic origin priority over ancestry text. The language model marked place of care as explicit (country, city or hospital named), as the authors' institution (“our hospital”), or as unknown. For each of MENA, South Asia (SASIA), Latin America (LATAM), sub-Saharan Africa (AFR) and EASIA we formed two groups: patients of that ancestry cared for in their own region and patients of that ancestry cared for in the EUR geographic group. The reference group consists of patients of EUR or unstated ancestry cared for in the EUR geographic group. For each population we compared the share of test-based findings in three contrasts: own-region care against the reference, care in the EUR geographic group against the reference, and own-region care against care in the EUR geographic group within the same ancestry. Strata, permutations and outcomes were those of the total version described below. Age at report (or, if absent, the HPO onset class) gave four bands: infant (below 1 year, neonates included), child (1 to 11 years), adolescent (12 to 17) and adult (18 or older); sex was taken as recorded.

#### Test-based and bedside findings

Finding classes were assigned per HPO class, once, independently of the cases and texts in which the class occurs. The language model (settings above, at most 3,000 output tokens) received the 11,792 HPO classes observed in the corpora in batches of 25, each given as identifier, label and the first 300 characters of its definition, with the prompt below. It assigned one of seven classes (Table S3). We call laboratory, imaging, physiological-test and pathology classes *test-based*; clinical-examination classes *signs* and symptom or history classes *symptoms*; and signs and symptoms together *bedside*. Mixed classes (569) and the 24 classes for which the model returned no valid class enter no count. In the independent review of 20 publications, the assigned class agreed with the reviewers' common judgement for 92.1% of 355 findings ($\kappa = 0.82$; Table S2).

```
For each Human Phenotype Ontology term below, say how a clinician would normally establish that a patient has it.

Classes:
- symptom_history: reported by the patient/family or taken from the history (pain, fatigue, developmental milestones, seizures witnessed, feeding difficulty).
- clinical_exam: seen or measured at the bedside without special equipment beyond simple tools (dysmorphic features, skin findings, hypotonia, ataxia on examination, hepatomegaly by palpation, height/weight, blood pressure, fever).
- laboratory: requires a laboratory test on blood, urine, CSF or other fluid (chemistry, metabolites, hormones, enzymes, cell counts, immunoglobulins, lymphocyte subsets, antibodies).
- imaging: requires radiography, ultrasound, echocardiography, CT, MRI or other imaging.
- physiological_test: requires an instrument-based functional test (ECG, Holter, EEG, EMG/nerve conduction, audiometry, ERG, visual fields, spirometry, polysomnography, slit-lamp or fundus examination by an ophthalmologist).
- pathology: requires biopsy, histology, microscopy of tissue or cells, or muscle/skin/liver biopsy findings.
- mixed: commonly established in more than one of these ways, or a broad grouping term.

Also say whether establishing the term usually requires a DECISION TO ORDER a test (true for laboratory, imaging, physiological_test, pathology; false for symptom_history and clinical_exam; for mixed decide by the most common route).

Return a JSON list with one object per term, in the same order: [{"id": "HP:...", "class": "...", "needs_test": true|false}]

Terms:
<one line per class: identifier | label | definition>
```

For each case $i$ we counted the distinct test-based classes $T_i$, signs $E_i$ and symptoms $H_i$ among its observed classes, with $B_i = E_i + H_i$. The case-level outcomes are

$$s_i = \frac{T_i}{T_i + B_i}, \qquad h_i = \frac{H_i}{B_i}, \qquad \log(1 + T_i), \quad \log(1 + B_i), \quad \log(1 + E_i), \quad \log(1 + H_i), \tag{S1}$$

together with $\log(1 + n)$ counts of each of the six finding classes ($s_i = 0$ when $T_i + B_i = 0$; $h_i$ only for cases with $B_i \geq 1$). For each organ system, a child of *Phenotypic abnormality* (HP:0000118) with findings in at least 200 cases, we computed $\log(1 + n)$ counts of all, test-based and bedside findings among the observed classes that lie below that system. Signs and symptoms were compared between populations in the total, patient-carried, age-adjusted and sex-adjusted versions (15 tests each) and in seven ancestry and place-of-care contrasts (21 tests; Table S5).

#### Comparison of class frequencies and case-level outcomes

Each population was compared with EUR on the Store, PMC-Patients and abstract corpora. PAVS was left out because it contains no EUR cohort with the same curation. Strata were gene × corpus (total) or gene × corpus × author region (patient-carried); only strata containing both populations were used. Within stratum $k$ with $n_{1k}$ and $n_{2k}$ cases and outcome means $\bar{y}_{1k}$ and $\bar{y}_{2k}$ we combined strata with Mantel-Haenszel weights:[16]

$$D = \frac{\sum_k w_k(\bar{y}_{1k} - \bar{y}_{2k})}{\sum_k w_k}, \qquad w_k = \frac{n_{1k}n_{2k}}{n_{1k} + n_{2k}}, \tag{S2}$$

The outcomes were the presence of each HPO class in the case's ancestor closure (classes below *Phenotypic abnormality* in at least 10 cases; closure from the HPO classified with ELK[17] via OntoFUNC[18,19]), the case-level outcomes and the organ-system outcomes. Age and sex were handled by exact stratification, described in the next subsection.

Labels were permuted between reporting-group–label blocks within strata:[20] within a stratum, each group contributes one block per label it carries, and blocks exchange labels. Exchanges are drawn independently for each stratum; a reporting group spanning several strata can receive different permuted labels in those strata. From $B = 2{,}000$ permutations with statistics $D^{(b)}$ and mean $\bar{D}$ we report the excess $D - \bar{D}$, the central 95% of $D^{(b)} - \bar{D}$ (the grey null-distribution bars in the figures, distinct from confidence intervals for the effect estimate) and

$$p = \frac{1 + \#\{b : |D^{(b)} - \bar{D}| \geq |D - \bar{D}|\}}{1 + B}. \tag{S3}$$

For HPO classes, $z_t = (D_t - \bar{D}_t)/\mathrm{sd}(D_t^{(b)})$; the global test compares $\sum_t z_t^2$ with its permutation distribution, and the family-wise error of class $t$ is the fraction of permutations whose maximum $|z|$ over classes reaches $|z_t|$.

#### Age- and sex-matched comparisons

In the age-adjusted version the stratum key was gene × corpus × age band, so that every patient was compared only with EUR patients of the same gene, curation corpus and age band; the sex-adjusted version used gene × corpus × sex in the same way. Age bands come from the age at report or, when it was missing, from the HPO onset class (neonatal, infantile and congenital onset: infant; childhood: child; juvenile: adolescent; adult, young adult, middle-age and late onset: adult); prenatal onset and unknown age were left without a band. Sex was taken as stated. Cases without a band or without stated sex were dropped from the respective versions; Table S4 gives the share of cases with known age and sex and the composition by age band and sex. We also repeated each comparison within each age band and each sex (Table S6, Figure S2).

To test whether the deficit in the share of test-based findings differs between subgroups, the subgroup estimates were computed from one set of 2,000 joint permutations of labels between reporting groups within gene × corpus × age band (or sex) strata. With $D_a$ the Mantel-Haenszel difference restricted to subgroup $a$ and $\bar{D}_a$ its permutation mean, the interaction contrast between subgroups $a$ and $r$ (adults or females) is

$$\Delta_{a,r} = (D_a - \bar{D}_a) - (D_r - \bar{D}_r), \tag{S4}$$

with the two-sided permutation p-value of its joint null distribution, centred at its mean, and Benjamini-Hochberg $q$ over the 20 contrasts (Table S7).

#### Phenotypic similarity and its decomposition

All similarity analyses compare individual cases with each other.[21,22] With $N = 65{,}702$ cases and $N_t$ cases whose ancestor-closed class set contains class $t$, the information content is $\mathrm{IC}(t) = -\log_2(N_t/N)$ and the Resnik similarity[23] of classes $t$ and $u$ is $r(t,u) = \max_{a \in \mathrm{anc}(t) \cap \mathrm{anc}(u)} \mathrm{IC}(a)$. For cases with class sets $P_i$ and $P_j$,

$$S_{ij} = \frac{1}{2} \left[ \frac{1}{|P_i|} \sum_{t \in P_i} \max_{u \in P_j} r(t,u) + \frac{1}{|P_j|} \sum_{u \in P_j} \max_{t \in P_i} r(t,u) \right]. \tag{S5}$$

Because cases with many or very general classes are similar to many others, we normalized each similarity by the mean $\mu_i$ and standard deviation $\sigma_i$ of case $i$'s similarities to all other cases, $Z_{ij} = \frac{1}{2}[(S_{ij} - \mu_i)/\sigma_i + (S_{ij} - \mu_j)/\sigma_j]$, and report all similarity effects in these $z$ units.

For each of the 15 pairs of populations A and B we took all pairs of cases of the same gene, both drawn from A or B and restricted to genes represented in both populations, from different publications, and fitted by ordinary least squares

$$Z_{ij} = \alpha_g + \theta_1(\lambda_i + \lambda_j) + \theta_2 \lambda_i \lambda_j + \theta_3 |\lambda_i - \lambda_j| + \gamma_{c(i,j)} + \delta G_{ij} + \eta_1 a_{ij}^{A} + \eta_2 a_{ij}^{=} + \eta_3 a_{ij}^{?} + b_n n_{ij}^{A} + b_s E_{ij} + \varepsilon_{ij}, \tag{S6}$$

where $\alpha_g$ are gene fixed effects (fitted by demeaning within gene), $\lambda_i$ is the log number of classes of case $i$, $\gamma_{c(i,j)}$ an effect for each combination of the two cases' corpora (baseline: two abstract cases), $G_{ij}$ indicates the same reporting group, $a_{ij}^{A}$ counts cases with author region A, $a_{ij}^{=}$ indicates the same known author region, $a_{ij}^{?}$ indicates an unknown author region, $n_{ij}^{A} \in \{0, 1, 2\}$ counts A cases and $E_{ij}$ indicates the same population. A-A pairs differ from A-B pairs by $b_n + b_s$ and B-B pairs from A-B pairs by $b_s - b_n$. Confidence intervals come from 200 bootstrap resamples of reporting groups, each pair weighted by the product of its cases' resampling multiplicities. The response and design columns retain their original within-gene centering during these weighted fits.[24]

For the variance decomposition (Table S17) we also computed, for the patient-carried model, the share of the variance of $Z_{ij}$ between genes, the within-gene $R^2$ of the full model, and for each layer its $R^2$ alone and the drop in $R^2$ when it is removed from the full model, with intervals from 50 reporting-group resamples using the same fixed centering. Unique contributions are conditional drops in model fit; contributions of correlated layers need not add to the full explained variance. The two contrasts were tested by permuting population labels between reporting groups as above. For the total effect, strata are gene $\times$ corpus and the model omits the author-region terms; for the patient-carried effect, strata are gene $\times$ corpus $\times$ author region and the model includes them. We used 1,000 permutations and report the excess of the observed contrast over the permutation mean with the two-sided p-value defined above. The units in Table S11 are the exchangeable blocks. To compare each population P with all others at once, we repeated the decomposition with every other population pooled into one group and tested P-P pairs against P-rest pairs $(b_n + b_s)$ in the same way (Table S12).

#### Organ-system co-reporting

Nodes are the organ systems (children of HP:0000118) with findings in at least 200 cases, either as such (22 nodes) or split into their test-based and bedside findings (42 nodes); a case has a node when one of its HPO classes lies below the organ system (with the matching finding class in the split network). For each population, node indicators $x_{iv}$ were centred within gene $\times$ corpus strata, separately for each population, so that gene composition cannot create an edge; the edge strength is the correlation $r_{uv}$ of the centred indicators over the population's cases. The EUR backbone in Figure S6 uses all EUR cases.

For population P against EUR, on strata with both populations, the edge statistic is $\operatorname{atanh} r_{uv}^{P} - \operatorname{atanh} r_{uv}^{\mathrm{EUR}}$, tested with 2,000 permutations of labels between reporting groups within strata; $q$ is computed over the edges of one comparison. The global test compares $\sum_{uv} z_{uv}^2$, with $z_{uv}$ the edge statistic standardized by its permutation mean and standard deviation, with its permutation distribution (Table S8).

#### Health expenditure of the country of care

To test whether the share of test-based findings follows the resources of the place of care, we took abstract and PMC-Patients cases of the six populations with a single place-of-care country found in the World Bank indicators (41,155 cases, 103 countries, 3,713 gene $\times$ corpus strata with at least two cases; Taiwan, 422 cases, has no World Bank data). Covariates were current health expenditure per capita (SH.XPD.CHEX.PC.CD), GDP per capita at purchasing power parity (NY.GDP.PCAP.PP.CD) and physicians per 1,000 people (SH.MED.PHYS.ZS), in the publication year or the nearest available year between 2000 and 2023, entered as $\log_{10}$. Cases with no classified finding or a missing or nonpositive covariate were excluded separately for each indicator; only gene $\times$ corpus strata with at least two retained cases entered the model. Every publication had a recorded year. Each country's covariate $x_c$ is the mean of its cases' values, so that the covariate is a property of the country.

With outcome $y_i$ and covariate $x_{c(i)}$ demeaned within gene × corpus strata ($\tilde{y}_i$, $\tilde{x}_i$), the slope per 10-fold covariate is $\beta = \sum_i \tilde{x}_i \tilde{y}_i / \sum_i \tilde{x}_i^2$. The covariate values were permuted between countries 2,000 times (each country keeping its cases), with $p = (1 + \#\{b : |\beta^{(b)}| \geq |\beta|\})/(1 + B)$, and the reported 95% intervals use 500 country-resampling weights applied to the originally demeaned outcome and covariate. For country multiplicities $w_i$, each resampled slope was $\sum_i w_i \tilde{x}_i \tilde{y}_i / \sum_i w_i \tilde{x}_i^2$; stratum means were held at their original values. A second model regressed $\tilde{y}_i$ on demeaned population indicators (reference EUR) without and with $\tilde{x}_i$ to measure how much of each population difference the covariate accounts for (Table S10). The points in main Figure 3b are country means of the within-stratum residual share of test-based findings.

#### Diagnostic context of the source reports

The diagnostic context was extracted with Qwen3.8-27B (FP8 weights, vLLM v0.28.0, temperature 0, reasoning disabled, at most 1,500 output tokens), one request per document (`context_extract.py`). The documents were the 39,053 abstracts of the abstract corpus and the 6,792 PMC-Patients patient summaries, truncated at 80,000 characters; 45,836 of 45,845 requests returned valid JSON. The 1,583 Store publications were also retrieved (665 open-access full texts from the PMC BioC service, 843 PubMed abstracts, 75 without text; `context_fetch.py`) and processed in the same way; their answers are archived and do not enter the estimates reported here. The prompt instructed the model to use only what the text states and to answer “not stated” otherwise, and requested one JSON object with: report type, number of patients and report focus; clinical specialty; ascertainment (symptoms, newborn screening, family screening, prenatal or incidental finding); whether a specific disease, a disease group or no clinical diagnosis preceded the genetic test, with a quotation and the basis of that diagnosis; genetic methods, first genetic test and testing site; ages at onset, first evaluation, genetic diagnosis and report, stated diagnostic delay and earlier misdiagnosis; disease stage, death and treatment before the report; consanguinity and affected relatives; for nine investigation types (blood or urine laboratory, metabolic or enzyme assay, brain imaging, other imaging, cardiac tests, neurophysiology, biopsy or histology, ophthalmological examination, hearing test) whether abnormal, normal, both or no results are described; the number of normal results; whether an investigation is stated as not done and whether a limit of resources, cost, insurance, distance or access is stated, each with a verbatim quotation; the detail of the physical examination, dysmorphology, growth measurements and developmental assessment; and level of care, referral and evaluation abroad.

Each case received the answer for its source document (`context_analysis.py`). Among cases of the five regional groups with sufficient cases (EUR, MENA, South Asia, Latin America, East Asia), we estimated regional differences from EUR by least squares with gene fixed effects for $\log(1 + B)$, $\log(1 + T)$ and the test share, and for each extracted item, with 95% percentile intervals from 500 bootstrap resamples of genes. Adjusted estimates added (i) report length in $\log_2$ words; (ii) 16 report features entered jointly (the first block of Table S27); (iii) publication year, as a linear term and by restriction to 2015 or later; and (iv) journal fixed effects, absorbed together with the gene effects by alternating projections (abstracts; 2,169 journals from PubMed). A stated constraint was assigned to an investigation or to treatment by keyword patterns applied to its quotation; quotations matching both or neither were left unassigned. The slope of each outcome on $\log_{10}$ health expenditure per capita of the country of care was estimated with gene fixed effects, without and with the 16 report features: for bedside findings in abstracts −0.09 (95% interval −0.10 to −0.07) and −0.09 (−0.11 to −0.08), and in full-text summaries −0.07 (−0.11 to −0.03) and −0.05 (−0.09 to −0.01).

#### Gene identification

Phenotype-based variant interpretation compares a patient's phenotype with annotated gene phenotypes. Cases required a gene represented in the HPO gene annotations and at least one valid HPO class. For the resulting 51,167 cases of the six populations in Store, PMC-Patients and the abstract corpus, we ranked the causative gene among the 5,193 genes of the HPO gene annotations (genes_to_phenotype.txt, release 2026-01-08). A gene's profile $A_g$ is its set of annotated classes. Information content is computed over genes, $\mathrm{IC}_G(t) = -\ln(G_t/G)$, where $G_t$ of $G$ genes carry $t$ or a descendant, and the score of gene $g$ for case $i$ is the symmetric best-match average of Resnik similarity between $P_i$ and $A_g$ (equation as in the case-to-case similarity, with $\mathrm{IC}_G$). Genes are ranked by decreasing score, ties broken by gene symbol. For the random-removal control, each paired case was additionally ranked with a random subset of its mapped classes of the same size as its bedside profile, drawn once per case from a generator seeded by the case identifier (`gda_impact.py rank -random-control`); the subsets retained on average 46% to 52% of each population's test-based classes. The paired statistics were computed for the random subset as for the bedside-only profile (Table S13, continued).

To test whether the loss depends on our similarity measure, the three profiles of each of the 25,234 paired cases (all classes, bedside classes, random subset; `export_profiles.py`, which reproduced the class counts of the random-removal run in every case) were ranked with Exomiser and LIRICAL on phenotype data alone (`tool_restriction_run.py`). Exomiser 15.1.0 was run with phenotype data release 2512 (HPO release 2025-05-06) and its phenotype-only preset (`preset-phenotype-only-analysis.yml`: OMIM prioritiser and hiPhive prioritiser, no inheritance modes, no VCF), unchanged for the default configuration (human, mouse and zebrafish phenotypes and protein interactions) and with `runParams: 'human'` for the human-only configuration. The command-line tool requires a genome assembly, so the hg19 data release 2512 was configured, and no variant data were read. Each profile was passed as a phenopacket containing only the HPO classes. Genes were ranked by decreasing gene phenotype score, read at full precision from the Parquet output, among the 34,829 genes that Exomiser enumerates. LIRICAL 2.4.2 was run with `prioritize` on the HPO classes alone, without a VCF, on the data retrieved by `lirical download` on 11 November 2026 (HPO release 2026-09-01, phenotype.hpoa 2026-09-02). Each of the 4,961 genes linked by mim2gene_medgen to an OMIM disease in phenotype.hpoa received the highest post-test probability among its diseases, and genes were ranked by decreasing value. In both tools, tied genes received midranks, and a causative gene without a positive score received the midrank of all genes without a positive score. Cases whose causative gene was outside the tool's gene set were excluded for that tool (Exomiser 247 cases of 29 genes, largely non-coding RNA genes; LIRICAL 141 cases of 48 genes). Class identifiers that were not current in a tool's HPO release (Exomiser 107 classes in 427 cases; LIRICAL 19 classes in 66 cases) were passed unchanged. Neither tool can exclude the query publication from its reference data, so absolute ranks are optimistic and only the paired ratios are interpreted. The paired statistics were computed as for the random-removal control (`tool_restriction.py`; Table S13, continued). LIRICAL scored the causative gene in every included case. In Exomiser the causative gene had no positive score under at least one profile in 408 cases (default) and 1,853 cases (human only), more often under the bedside-only profile (343 and 1,518 cases) than under the random subset (209 and 1,025) or the full profile (25 and 251). Without these cases the pooled ratio of the bedside-only rank to the random-subset rank was 1.48 (95% interval 1.44 to 1.52) in the default and 1.57 (1.53 to 1.60) in the human-only configuration, against 1.51 and 1.68 with them. Per-case $\log_2$ rank changes on bedside restriction correlated with those of our measure (Spearman correlation 0.66 for Exomiser default, 0.69 for Exomiser human only and 0.66 for LIRICAL), as did the $\log_2$ ranks under the full profile (0.72, 0.73 and 0.60). For leave-publication-out, each annotation (gene, class) is traced through the disease identifiers of genes_to_phenotype.txt to its references in phenotype.hpoa; annotations whose only reference is the case's own PubMed identifier are removed from all affected genes before ranking that case. An annotation was removed only when its complete traced reference set consisted of that single PMID; annotations with additional or untraced support remained. Information content was computed once from the full gene-annotation set and retained after profile exclusions.

Each case was ranked with all its classes ($\rho_i^{\text{all}}$), with its bedside classes only ($\rho_i^{\text{bed}}$) and with its test-based classes only ($\rho_i^{\text{test}}$). Coverage is

$$c_i = \frac{1}{|P_i|} \sum_{t \in P_i} \mathbb{1}\left[\exists\, a \in A_g^- : a \in \text{anc}(t)\right], \tag{S7}$$

where $A_g^-$ is the leave-publication-out profile of the causative gene without organ-system classes and the root. For cases with both test-based and bedside classes, the change from retaining only bedside findings is $\ell_i = \log_2 \rho_i^{\text{bed}} - \log_2 \rho_i^{\text{all}}$, averaged within each population with a 95% confidence interval from 1,000 bootstrap resamples of cases. The paired subset contains 25,234 cases. Full profiles include mixed and unclassified classes, which are also removed by bedside restriction in 9,353 paired cases (37.1%). Consequently this comparison changes both phenotype count and composition. The factor $2^{\bar{\ell}}$ summarizes the geometric mean of the paired rank ratios. Population differences from EUR in $\log_2$ ranks, the top-10 indicator, coverage and $\ell_i$ were tested with Mantel-Haenszel differences and 2,000 permutations between reporting groups (total and patient-carried versions), with Benjamini-Hochberg $q$ over the 30 tests of each version (Table S13).

In the annotation-free ranking, each case $q$ was used as a query against a library of the Store, PMC-Patients, PAVS Saudi literature and abstract cases from all populations. Library cases from the query's publication or from any publication sharing an author with it were removed, leaving the library $L_q$. Every gene $g$ was scored by its best-matching library case using the z-normalized best-match-average Resnik similarity $Z_{ij}$ defined above, $m_g = \max_{c \in L_q,\, \mathrm{gene}(c)=g} Z_{qc}$, and the outcome was the rank of the causative gene $g_q$, $\rho_q = 1 + \#\{g \neq g_q : m_g > m_{g_q}\} + \frac{1}{2}\#\{g \neq g_q : m_g = m_{g_q}\}$. Queries came from all corpora, including the two PAVS clinical cohorts; a query was used only when its own gene had at least one library case. Routine clinical queries additionally required a source-reported solved diagnosis. The Saudi collection contained 1,601 solved, 313 undetermined, 661 unsolved and one unknown-status record; 1,260 solved queries were rankable. All 124 US records were reported solved, of which 121 were rankable. Clinical records were never members of the reference library. Source status was retained without new clinical variant classification. Solved routine records were compared with published cases of the same causative gene (`routine_records.py`; Table S15, continued): for each gene, the mean of the routine records minus the mean of the published cases, averaged over genes with weights equal to the number of routine records, with intervals from 2,000 bootstrap resamples of genes. The saved ranks of the routine queries were summarized by the number of test-based findings in the query, and $\log_2$ rank was regressed on $\log_2(1+T)$ and $\log_2(1+B)$ with a bootstrap of genes.

The statistic is the mean, over gene × query-corpus strata containing queries from both populations, of the difference in mean $\log_2 \rho_q$ between population X and EUR; $2^{\text{difference}}$ is the factor by which ranks differ. Labels were permuted between (reporting group, population) blocks within gene × corpus (total) or gene × corpus × author region (patient-carried), 2,000 times. We report the excess of the observed difference over each permutation mean; in the patient-carried version this excess is the part of the difference that remains when author region is held fixed.

#### Figures of class-level shifts and similarity

For Figure S4 we took the Mantel-Haenszel $z$-score of every tested HPO class (Supplementary Methods, class-level tests) and grouped the classes by the finding class assigned to them by the language model (bedside or history: clinical examination, symptom or history; test-based: laboratory, imaging, physiological test, pathology; mixed classes omitted). Panel b uses the 140 most frequent HPO classes two to three levels below the root; a grouping class is labelled test-based or bedside when more than 60% of the observed classes below it are of one kind. Of these, the 24 classes with the largest $|z|$ among those with $q < 0.05$ in at least one population are shown. For each population we also drew the classes with class-level Benjamini-Hochberg $q < 0.05$ and the *is a* links between them after transitive reduction, radially from the root (Figure S5).

The country map (Figure S7) colours each country of care by the mean of its cases’ within-stratum residual share of test-based findings (gene × corpus fixed effects, as in the health-expenditure model), for countries with at least 20 cases, drawn on Natural Earth 1:110m country boundaries. For the population similarity network (Figure S9) each population is a node sized by its number of cases and coloured by its within- versus outside-population excess similarity; an arrow from A to B marks a contrast of A-A against A-B pairs with $q < 0.1$ (solid for $q < 0.05$), coloured by sign and with width proportional to the excess, separately for the total and patient-carried versions. Main Figures 2 to 4 and Figures S1, S2, S6, S8 and S3 were drawn with `gim_figures.py`; Figure S9 and Figure S5 with `network_figs.py`.

#### Source-specific comparisons and paired extraction

We repeated the regional comparisons separately within Store, PMC-Patients and abstracts, retaining gene strata with both regional groups and, in the adjusted version, the same author region. Cases without a classified finding were excluded from the phenotype-composition comparisons. The outcomes were test share and $\log(1+n)$ bedside and test-based counts; ranking outcomes were $\log_2$ full-profile rank, $\log_2$ bedside-only rank and their paired difference. Each version used 2,000 reporting-group permutations and Benjamini–Hochberg correction over 45 tests separately for the phenotype and ranking families (three outcomes, five regional contrasts and three corpora). For each of the 18 corpus–region groups, we estimated the geometric mean paired rank ratio and the change in top-10 recovery, with 2,000 bootstrap resamples of publications and a separate reporting-group bootstrap. Cases were the same 25,234 paired cases used in the combined benchmark; no new patients were added. Comparisons between corpus-specific estimates were descriptive because their gene and case distributions differ.

To examine the effect of source text under a common extraction process, we sampled publications from the 400 archived units with one Store patient and one abstract-derived patient. We selected at most 30 publications per region, one gene per publication, using seed 20261029 before checking full-text availability. The resulting 110-publication sample yielded 59 usable abstract/full-text pairs; 41 publications lacked a PMC full text and 10 retrievals failed. We used the article's abstract and the abstract plus its main-text XML, including tables. Sources exceeding 90,000 characters were flagged for separate processing rather than truncated. This experiment did not systematically retrieve external supplementary files.

Both views received the same source-neutral extraction prompt and target gene. The prompt requested primary patients or explicitly described aggregates, excluded literature comparison cases, and preserved observed and explicitly excluded findings separately. It requested stated variant, inheritance, origin and care information without inferring ancestry from country. Qwen3.8-27B used temperature 0, reasoning disabled and a 16,000-token output limit. We retained raw responses, input and prompt hashes, parsing status and completion reason; only responses ending normally with the required patient/phenotype structure were accepted. Transport or parsing failures were retried up to three times and were not scored as empty phenotype profiles. All 118 document views completed successfully. Schema acceptance did not establish clinical correctness.

The paired experiment used the same frozen BGE candidate index and Qwen HPO selector for both views, with exact-label bypass, batches of ten phrases and the selection settings above. We reused 232 cached mappings and completed all 1,407 distinct phrase mappings, covering 1,649 extracted mentions. Nine previously unseen terms were assigned observation classes. The legacy selector retained final identifiers and parse status but did not archive raw selection responses or completion reasons. We analysed the union of observed mapped terms within each publication and a sensitivity subset in which both model outputs contained exactly one individual. This subset uses output cardinality, not independently confirmed patient identity. Empty mapped profiles were retained for count outcomes; a share required at least one classified term in each view. Paired intervals used 5,000 publication bootstrap draws. Regional source interactions used 4,999 publication-label permutations and required at least five finite paired observations in each group; Benjamini–Hochberg correction included all eligible regional interaction tests separately for the full sample and the one-individual subset.

Two of the authors (P.N.S. and M.A.) independently reviewed 20 of these publications; the review is described under Evaluation of extraction, mapping and finding classification (Table S2f–h).

#### Gene-specific regional comparisons

We compared each gene separately between a regional group and EUR, requiring at least ten cases and three distinct publications in each group after restricting to overlapping strata. All versions held corpus fixed. Additional versions matched author region; care country among cases with stated origin or ancestry whose regional label was not care-derived; explicit disease identifier and allelic state; disease identifier and HPO-linked inheritance; or HGVS protein-consequence class and allelic state. A disease-linked inheritance annotation describes the disorder and does not establish segregation in the patient. Protein classes describe the reported HGVS syntax, such as substitution, frameshift or stop, without assigning pathogenicity or molecular mechanism. Exact-variant matching preferred genomic expressions and otherwise used coding expressions, with no normalization across transcripts or genome builds.

Outcomes were test share, bedside and test-based counts, and the presence of individual HPO terms after asserted *is a* closure. Term tests excluded the root and its direct organ-system children and required at least five positive and five negative cases and positive observations in at least three publications. We used 4,999 reporting-group permutations (seed 20261030). Each analysis version controlled Benjamini–Hochberg $q$ separately across all eligible composition tests and all eligible term tests. Support thresholds were held fixed in the subtype, inheritance and variant analyses. A descriptive influence analysis recomputed each uncentered gene/corpus-stratified regional test-share contrast after removing one gene at a time.

#### Frequency provenance and assessment denominators

We audited every row of HPO disease annotations from release 2026-01-08, preserving count, categorical, percentage and missing frequencies separately. We recorded all cited PMIDs and whether a frequency had one PMID, multiple or mixed references, or no PMID. A publication–disease match to the case collection was treated as a candidate provenance link, not proof that those patients formed the frequency denominator. Study-specific count comparisons required the same disorder, HPO term, onset, sex and modifier and positive phenotypic annotations. Population or care provenance was assigned only from source cohort descriptions; author affiliation alone did not establish patient origin or care.

Before frequency ranking, we selected Netherton syndrome (*SPINK5*), mitochondrial DNA depletion syndrome 6 (*MPV17*), Kabuki syndrome 1 (*KMT2D*) and Leber congenital amaurosis 6 (*RPGRIP1*) for source review. Selection considered count-bearing reference support, varied phenotypes and existing clinical queries; *SPINK5* had no eligible query and remained a provenance case study. Excluding evaluation publications and their last-author reporting groups left 97 candidate publications: 35 full texts were retrieved, 51 lacked PMC full text and 11 retrievals failed. A Qwen proposal pass requested cohort membership, stated population and care, affected and assessed counts, and supporting text. Its revised prompt recognized the historical *MLL2* name and explicit binary patient tables. Prompt-development examples were not independent validation data. Integer-count bounds, cohort-link resolution and quotation matching were technical checks; none alone qualified a frequency for use.

We constructed an exploratory annotation set from four source cohorts with interpretable patient tables or explicit cohort-wide assessment statements (Table S21). Each record retains the disorder, HPO mapping, source location, affected numerator, assessed denominator, unknown count, patient and family identifiers, population as stated, care country and source discrepancies. Unmentioned findings and blank cells remained unknown. We restricted Kabuki annotations to the authors’ causal *KMT2D* subset, separated *KDM6A* and distinct *KMT2D* disorders, and retained the authors’ variant classifications without making new clinical classifications. Two missense assignments in one cohort relied on computational evidence, motivating a reported-truncating-variant sensitivity. The *MPV17* cohort was restricted to hepatocerebral disease; the *RPGRIP1* cohort to the described LCA families. Follow-up patients were counted once, relatives retained family identifiers, and conflicting assessment statements were deferred. These annotations were checked against the sources during this analysis; independent clinician review remains pending.

For a separate within-disorder provenance comparison, we recovered explicit nystagmus and cataract assessments for four unrelated German *RPGRIP1* LCA patients (PMID 30576320, Tables 1 and 3) and compared them with the four Japanese patients. We retained patient counts and family membership. Because observed status was concordant within each Japanese family for both traits, we also reported family-level fractions with exact 95% binomial intervals across independent families. These fractions describe the selected families, not patient prevalence. Reported population and care country were fully determined by study, so we did not fit an adjusted population effect. The German source was reviewed after the first ranking evaluation and was kept separate from its frozen annotation set.

#### Exploratory frequency-aware ranking

The initial evaluation list contained 18 clinical queries for the three disorders with available cases. Source-status and subtype checks excluded five unsolved or undetermined cases and one solved *MPV17* neuropathy case outside the hepatocerebral target. The remaining 12 queries comprised eight *KMT2D*, three *RPGRIP1* and one *MPV17* case from three publications. The two original US supplementary tables consistently assigned *KMT2D* to all five relevant IDs but contained discordant within-gene phenotype/age/variant links; we preserved the original gene-level queries and prespecified a stringent sensitivity retaining only the one concordant US record, leaving eight queries. We did not reconstruct identity from phenotype similarity. Curated and evaluation cohorts had distinct publications, reporting groups and stated care locations, and no shared reported coding variant was identified. These checks do not provide private-identifier linkage or cross-transcript variant equivalence.

We constructed disease profiles from positive phenotypic OMIM annotations with gene mappings, excluding NOT annotations, the excluded-frequency category, obsolete terms and annotations citing any evaluation publication or known matching last-author group. A pooled reference was removed when any component matched the exclusion, because its contributions could not be separated. The resulting reference contained 6,550 disease profiles mapped to 4,891 candidate genes, after removal of 799 annotation rows. Kabuki syndrome 1 was mapped to *KMT2D* in every arm; we removed the frozen resource's additional *KDM6A* mapping for that identifier, retaining *KDM6A*'s other disorder profiles. Gene-frequency information content was computed from the filtered, unweighted union of disease terms per gene and held fixed across all arms.

For query terms $P$ and disease terms $D$, the frequency-aware score was

$$S_f(P, D) = \frac{1}{2} \left[ \frac{1}{|P|} \sum_{p \in P} \max_{d \in D} r(p, d) + \frac{\sum_{d \in D} f_d \max_{p \in P} r(d, p)}{\sum_{d \in D} f_d} \right]. \tag{S8}$$

The gene score was the maximum over its mapped disease profiles. Equal weights recover unweighted best-match-average similarity. We used midranks for ties, retaining best and worst tied ranks in the outputs. Query phenotypes, candidate genes and information content were identical across comparisons.

Existing frequency weights used annotations without onset, sex or modifier restrictions. A unique count $k/n$ gave the Jeffreys-smoothed weight $(k + 0.5)/(n + 1)$. Duplicate identical values counted once; conflicting values remained unresolved rather than being pooled without cohort identity. The ontology's frequency-category intervals were 100%, 80–99%, 30–79%, 5–29%, 1–4% and 0%; midpoints served as scoring representatives, with both endpoints evaluated separately. Percentages retained their stated value. Missing or unresolved frequencies received weight 1, with 0.5 as a sensitivity. Updated weights replaced existing weights for the same exact disorder–term pair using source-checked assessed counts; old and new counts were not added because source patients could overlap. Pooling the two Kabuki cohorts was exploratory, given their different ages and ascertainment. We evaluated family-balanced contributions, the reported-truncating *KMT2D* subset, and deletion of each source cohort. Family balancing gave each family's patients total weight one before excluding unknown assessments, so an unassessed relative did not become a negative observation.

The primary comparison preserved phenotype support and changed only frequency weights. Separate arms added new associations with at least one explicitly positive observation, with and without frequency weights; all-zero rows never added positive associations. We report all query ranks, reciprocal ranks, top-10 status and cohort/gene summaries. Paired uncertainty used 5,000 publication bootstrap draws; only three publications contribute, so these intervals are descriptive and do not establish generalizable diagnostic benefit. The scoring specification was fixed before inspecting ranks. This experiment evaluates one frequency-weighted similarity rule on sparse, already diagnosed clinical profiles.

#### Multiple testing

We report Benjamini-Hochberg $q$-values,[25] $q_{(i)} = \min_{j \geq i} m\, p_{(j)}/j$ for $m$ ordered p-values, computed within specified families: core case-level outcomes (share of test-based findings and the counts of test-based, bedside and each finding class; 9 outcomes × 5 populations = 45 tests) separately for each version (total, patient-carried, age-adjusted, sex-adjusted); organ-system outcomes, separately for each version and for each age or sex subset (87 to 294 tests); core outcomes within the age and sex subsets (270 tests); the 20 age and sex interaction contrasts; the sign and symptom outcomes (15 tests per version and 21 place-of-care tests); the co-reporting edges of each comparison; the gene-ranking outcomes against annotations (30 tests per version); the 60 similarity contrasts; the 12 within- versus outside-population contrasts; the 15 setting contrasts and, separately, the 15 pooled setting tests; the 10 annotation-free gene-identification tests; the 10 global class tests; the 9 country-level health-expenditure tests; and the 5 full-text replication tests. The global co-reporting tests, the abstract-versus-full-text bias test and the sensitivity analysis of Table S16 report uncorrected p-values. Class-level $q$-values are computed over the classes of one comparison.

The smallest attainable permutation p-value is 1/2001 (class, outcome, recovery and country-level tests) or 1/1001 (similarity contrasts). When many tests in a family reach this floor, their $q$-value is bounded below by the floor multiplied by the family size and divided by the number of tests at the floor; the smallest observed $q$ is 0.0012 in the total outcome family, 0.0047 in the age and sex subset family, 0.00075 in the country-level family and 0.0075 in the similarity family. The full-text replication and the abstract-versus-full-text comparison used 1,000 and 5,000 permutations. In the tables, * marks $q < 0.05$ and ** $q < 0.01$.

#### Software, code and data

The analyses were run in Python with numpy, scipy and statsmodels; figures used matplotlib, networkx and graphviz; HPO mapping used sentence-transformers. Version ranges are listed in the repository's requirements file, and the exact command for every result is recorded with the code.

All scripts are available under the BSD 3-Clause licence at https://github.com/bio-ontology-research-group/population-phenotype-differences. The 66,198 phenopackets, case tables and per-test outputs are released under CC BY 4.0; records derived from PMC-Patients are additionally subject to the CC BY-NC-SA 4.0 licence of PMC-Patients. An archived release is deposited at Zenodo (https://doi.org/10.5281/zenodo.24740669).

### Supplementary Results

#### Finding classes, age and organ systems

The bedside excess consisted mainly of examination signs. Signs were more frequent in all five populations ($+0.05$ to $+0.19$ in $\log(1+n)$, all $q \leq 0.0021$), symptoms less so ($+0.01$ to $+0.05$), and South Asian reports gave a smaller share of their bedside findings to symptoms ($-4.7$ points, $q = 0.0037$; Supplementary Table S5). Bedside findings were more frequent for MENA patients in 16 of 21 organ systems and for South Asian patients in 14 of 19 (Figure S1).

The deficit holds within age bands and sexes. MENA and South Asian reports describe younger patients (adults 23% and 26%, against 43% of EUR patients; Supplementary Table S4), but the lower test share remained for MENA, South Asian and Latin American patients ($q \leq 0.049$), and for sub-Saharan African patients in the sex-adjusted comparison ($q = 0.0024$; age-adjusted $q = 0.081$), when each patient was compared only with EUR patients of the same gene, corpus and age band or sex (main Figure 2a; Supplementary Tables S6 and S7). The deficit was present in both sexes for MENA, South Asian and Latin American patients, nominally larger in males without a sex interaction at $q < 0.05$ (MENA $-3.7$ points, $q = 0.21$); the only age interaction was a larger East Asian deficit in infants than in adults ($-6.5$ points, $q = 0.010$; Figure S2).

The same difference organizes individual findings. Across all tested HPO classes, bedside classes were shifted towards higher frequency for MENA, South Asian, Latin American and sub-Saharan African patients, whereas test-based classes centred on the EUR frequencies (Figure S4a). The classes with the largest shifts were head, face, skin, abdominal and neurodevelopmental findings for MENA and South Asian patients and circulating metabolite, liver, spleen and respiratory findings for East Asian patients (Figure S4b; Figure S5). Co-reporting of organ systems differed globally for South Asian, African, East Asian and, with finding classes split, MENA reports ($p = 0.0015$ to $0.018$), but no single co-reporting edge differed at $q < 0.05$ (Figure S6, Supplementary Table S8).

#### Country-level residuals

Country-level residual test shares are mapped in Figure S7. Gulf states lay below the fitted expenditure relationship: with spending per capita comparable to central and southern European countries, their residual test shares ranged from 2.8 to 5.2 percentage points below zero (Saudi Arabia $-5.2$, 573 cases).

#### Curation, reporting group and population in case similarity

We compared within-population and between-population similarity among patients with the same causative gene. In all 15 pairs of populations, curation and reporting group had the larger effects (Figure S8): two Store cases were a median 2.4 $z$ units (range 0.3 to 3.6 over 14 pairs) more similar than two abstract cases, two cases from one reporting group 0.6 units more similar than cases from different groups, and the same-population term lay between $-0.5$ and $+0.1$, with no confidence interval above zero.

Population contrasts were smaller (Figure S9, Table S11). MENA patients were more alike among themselves than MENA and EUR patients ($+0.17\ z$, $q = 0.0075$), and East Asian patients more alike among themselves than East Asian and EUR patients ($+0.23$, $q = 0.0075$). Against all other populations pooled, only East Asian patients were more alike among themselves ($+0.22$, $q = 0.012$), and this excess fell to $+0.07$ ($q = 0.35$) with author region held fixed (Table S12).

The full pair model explained a median 6.6% of within-gene similarity variance (range 2.3% to 27.4%). The sum of the unique contributions of depth, curation, reporting group and author region, divided by the full within-gene $R^2$, had a median of 86% (range 68% to 92%); the corresponding population contribution had a median of approximately 1% (range 0% to 28%; Table S17). These proportions refer to the explained component of within-gene variation.

#### Source-specific estimates and common-workflow extraction

The source-specific benchmark partitioned all 25,234 paired cases into 18 corpus–region groups (Table S18; Figure S10). Rank ratios exceeded one in every group, with the African Store interval including one. Ratios were larger in abstracts than in Store for five of the six regions. The complete regional phenotype and ranking comparisons, including author-region-conditioned estimates and all 180 tests, are released with their denominators and multiplicity families. These estimates preserve each source's eligible cases and do not standardize case mix between corpora.

The 59 accessible paired publications comprised 14 EUR, 13 MENA, 22 EASIA, six LATAM, two SASIA and two AFR publications. Full-text model outputs contained more findings of both types, while the test-share difference had an interval spanning zero (Table S19; Figure S11). The one-individual-output sensitivity retained 48 publications, with 42 defined share pairs. No eligible regional source-interaction test passed correction. Four abstract outputs had empty mapped profiles. Among 55 nonempty abstract profiles, mean exact term retention in the full-text output was 76.6%, and ancestor-compatible retention was 85.4%. These are concordance measures between sources. A full-text output for PMID 35386260 included previously published comparison patients; it was retained in the audit. Two authors independently reviewed 20 of the 59 publications (Table S2f–h); in these, the workflow and both reviewers identified the same number of patients in every document.

#### Genetic resolution and limits of regional comparisons

No gene-specific composition or HPO-term test passed Benjamini–Hochberg correction in any supported analysis version (Table S20). The smallest composition $q$ was 0.0684 for *CYP17A1* in EASIA, which remains an exploratory candidate. Conditioning on author region reduced 342 corpus-matched comparisons to three; disorder/allelic-state matching supported six, disorder/inheritance matching seven and protein-consequence/allelic-state matching four. Care-country matching with stated origin supported none. Thirty-six exact variant/allelic profiles occurred across regions, but none yielded a comparison meeting the fixed case and publication thresholds after corpus matching. These results delimit the genetic resolution of the current collection; they do not establish absence of genetic contributions to regional presentation.

Removing one gene changed regional test-share contrasts by at most 0.14 points for MENA, 0.26 for SASIA, 0.24 for LATAM, 0.94 for AFR and 0.11 for EASIA. The largest contributions involved *HBB*, *ATP7B* or *CYP17A1*. Thus the aggregate differences were not attributable to one gene, despite sparse support for detailed within-gene adjustment.

#### Frequency provenance and exploratory ranking

HPOA contained 280,730 rows: 97,804 with counts, 118,685 with frequency categories, 109 with percentages and 64,132 without frequencies. Count annotations cited 7,711 distinct PMIDs. Of these annotations, 88,951 had one reference that was a PMID, 8,262 had multiple or mixed references including a PMID, and 591 had no PMID. A publication–disease match linked 20,497 count annotations to the existing case collection, without establishing denominator membership. Although 296 disorder–phenotype pairs had counts attached to multiple single PMIDs, only 79 groups remained comparable after matching onset, sex and modifiers. The four selected disorders contained one such group, Kabuki cryptorchidism, with three recorded proportions all equal to one. Population and independent cohort provenance were not established for these references.

The proposal pass on 35 accessible papers produced 294 candidate statements satisfying integer count bounds; 285 resolved to a proposed cohort identifier and 256 had a normalized supporting quotation in the source. Source review nevertheless identified subtype mixing and inclusion of genetically unresolved patients. The accepted exploratory set therefore used source-checked patient assessments from four interpretable cohorts, rather than treating proposal acceptance as annotation validity. These four cohorts supplied 62 source-cohort frequency rows, 236 patient–phenotype assessments and 15 patients (Table S21). They covered 52 distinct disorder–term pairs, of which 40 already occurred in the filtered reference and 12 supplied new positive associations. No disorder had contrasting population or care-country groups in this set, preventing a within-disorder estimate of their effects on frequency.

An additional *RPGRIP1* source supplied four genetically assigned LCA cases of German origin with explicit assessments (Table S24). Nystagmus was present in all four patients in each source; cataract was present in one German patient, aged 47, and absent in all four Japanese patients. The Japanese cases belonged to two families, including monozygotic twins, and were substantially younger in the reported assessments. Family-level intervals were wide and overlapping. The recovered denominators permit a source comparison, while the lack of within-study population or care variation prevents separating a population effect from study, age and ascertainment.

In the 12-query ranking experiment, replacing existing weights improved four ranks, worsened one and left seven unchanged (Tables S22 and S23). Mean reciprocal rank changed from 0.005040 to 0.005050; no query reached the top ten in either arm. For two *RPGRIP1* queries and one *KMT2D* query, the gene's maximum score came from another mapped disorder profile, leaving that score insensitive to the intended-disorder update. Adding associations was evaluated separately and also produced no top-ten result. Category endpoints, a lower missing-frequency weight, family balancing, the reported-truncating *KMT2D* subset and source-cohort deletion did not produce top-ten recovery.

The stringent identity subset retained eight queries and likewise had no top-ten result. These sparse queries and three source publications support an exploratory assessment of this weighting rule, with source curation and identity limitations explicitly retained.

### Supplementary Tables

**Table S1:** Cases by data source (corpus) and patient population. Curation: who converted the report into HPO classes; language model: Qwen3.8-27B extraction with HPO mapping. EUR, Europe, North America, Australia, New Zealand, Israel and Russia; MENA, Middle East and North Africa including Turkey, Iran, Pakistan and Afghanistan; EASIA, East and South-East Asia; SASIA, India, Sri Lanka, Bangladesh, Nepal, Bhutan and Maldives; LATAM, Latin America and the Caribbean; AFR, sub-Saharan Africa; Other, unknown, mixed or other origin. PubMed abstracts provide 69% of cases and most cases of every population outside Europe and North America.

| Corpus | Curation | Cases | Publications | Genes | EUR | MENA | EASIA | SASIA | LATAM | AFR | Other |
| --- | --- | ---: | ---: | ---: | ---: | ---: | ---: | ---: | ---: | ---: | ---: |
| Phenopacket Store v0.1.26 | Store curators | 9,517 | 1,583 | 622 | 4,411 | 693 | 854 | 41 | 87 | 41 | 3,390 |
| PMC-Patients V2 | language model | 6,792 | 6,001 | 1,661 | 1,932 | 597 | 2,129 | 219 | 205 | 27 | 1,683 |
| PubMed abstracts | language model | 45,911 | 39,053 | 4,132 | 20,820 | 4,732 | 12,076 | 1,464 | 1,384 | 183 | 5,252 |
| PAVS Saudi literature | PAVS curators | 1,278 | 157 | 454 | | 1,278 | | | | | |
| PAVS Saudi clinical | clinical records | 2,576 | 3 | 1,446 | | 2,576 | | | | | |
| PAVS US clinical | clinical records | 124 | 1 | 96 | 124 | | | | | | |
| Total | | 66,198 | 46,739 | 4,769 | 27,287 | 9,876 | 15,059 | 1,724 | 1,676 | 251 | 10,325 |

**Table S2:** Extraction performance. (a) Audit of 120 PubMed-abstract cases by Claude Sonnet with regional labels and author metadata withheld (20 per population, one patient per publication, 521 extracted phrases), judged against the title and abstract. Precision: extracted findings that the patient has according to the text; recall: findings stated in the text that were extracted, overall and for test-based and bedside findings; mapping: share of correctly extracted phrases with an exact, correct but broader, or wrong or too specific HPO class; test share: share of test-based findings among correctly extracted phrases and after adding judge-identified missed findings. (b) Earlier audit of 60 PMC-Patients cases (887 phrases); mapping categories refer to the lexical mapper used at the time of that audit. All values in percent.

**(a)** PubMed abstracts

| | | | Recall | | | Mapping | | | Test share | |
|---|---|---|---|---|---|---|---|---|---|---|
| Population | Phrases | Precision | All | Test-based | Bedside | Exact | Broader | Wrong or too specific | Extracted | In text |
| EUR | 72 | 90.3 | 87.8 | 81.6 | 100.0 | 76.9 | 13.8 | 9.2 | 61.5 | 66.2 |
| MENA | 88 | 96.6 | 86.7 | 78.4 | 91.8 | 78.8 | 16.5 | 4.7 | 34.1 | 37.8 |
| SASIA | 96 | 94.8 | 94.8 | 90.7 | 100.0 | 83.5 | 14.3 | 2.2 | 53.8 | 56.2 |
| LATAM | 88 | 93.2 | 98.8 | 97.4 | 100.0 | 76.8 | 17.1 | 6.1 | 45.1 | 45.8 |
| AFR | 99 | 89.9 | 90.8 | 90.6 | 91.1 | 80.9 | 13.5 | 5.6 | 53.9 | 54.1 |
| EASIA | 78 | 97.4 | 95.0 | 95.5 | 94.4 | 84.2 | 11.8 | 3.9 | 55.3 | 55.0 |
| All | 521 | 93.7 | 92.2 | 89.1 | 95.7 | 80.3 | 14.5 | 5.1 | 50.2 | 52.0 |

**(b)** PMC-Patients summaries

| | EASIA | EUR | MENA | All |
|---|---|---|---|---|
| Extraction precision | 98.5 | 97.2 | 99.3 | 98.4 |
| Recall of findings stated in the text | 92.0 | 92.3 | 87.1 | 90.4 |
| Recall of test-based findings | 90.8 | 92.4 | 79.8 | |
| Recall of bedside findings | 91 to 93 in each region | | | |
| Mapping exact | 74.6 | 72.9 | 79.9 | 75.9 |
| Mapping broader but correct | 8.1 | 11.7 | 8.1 | 9.0 |
| Mapping too specific | 5.4 | 2.5 | 2.7 | 3.7 |
| Mapping wrong | 5.7 | 4.6 | 6.4 | 5.6 |
| Unmapped | 6.3 | 8.3 | 3.0 | 5.7 |

**Table S2 (continued).** (c) Benchmark against Phenopacket Store curation: the abstract workflow run on the PubMed abstracts of the Store publications, compared with the curators' HPO classes assigned from the full text. Exact: identical class; lenient: equal, ancestor or descendant, ignoring classes at or above the organ-system level. Micro-averaged over units; classes: mean number of curated and extracted classes per unit. (d) By Store population label (publication units): lenient precision and recall, lenient recall by finding class, and the share of test-based findings among curated and extracted classes (percent) with their difference (abstract minus full text). (e) Test-share gap within corpora: population minus EUR in percentage points, Mantel-Haenszel difference within gene $\times$ corpus strata, two-sided p from 1,000 permutations between reporting groups (p shown when below 0.2); Benjamini-Hochberg $q$ over the five populations in the Store + PMC-Patients corpus: SASIA and LATAM 0.033, EASIA 0.067, MENA and AFR 0.20. Population difference in the abstract-minus-full-text test share (bootstrap 95% CI, permutation p): MENA minus EUR $-4.7$ points ($-11.1$ to $+2.0$, $p = 0.15$), LATAM minus EUR $-10.9$ ($p = 0.13$).

**(c)** Overall

| Unit | $n$ | Precision exact | Precision lenient | Recall exact | Recall lenient | F1 lenient | Classes curated / extracted |
| --- | --- | --- | --- | --- | --- | --- | --- |
| Publication $\times$ gene | 1,019 | 0.39 | 0.65 | 0.09 | 0.23 | 0.34 | 17.8 / 4.3 |
| Patient (single-patient units) | 400 | 0.38 | 0.62 | 0.13 | 0.26 | 0.36 | 11.3 / 4.0 |

**(d)** By population (publication units)

| | | Lenient | | Lenient recall | | | Test share (%) | | |
| --- | --- | --- | --- | --- | --- | --- | --- | --- | --- |
| Population | Units | Precision | Recall | Test-based | Signs | Symptoms | Full text | Abstract | Difference |
| EUR | 256 | 0.66 | 0.20 | 0.21 | 0.18 | 0.22 | 43.5 | 52.8 | $+9.3$ |
| MENA | 140 | 0.66 | 0.23 | 0.21 | 0.20 | 0.31 | 34.6 | 39.5 | $+4.7$ |
| SASIA | 12 | 0.76 | 0.34 | 0.32 | 0.31 | 0.78 | 44.4 | 41.4 | $-3.0$ |
| LATAM | 20 | 0.56 | 0.22 | 0.18 | 0.19 | 0.37 | 42.5 | 40.9 | $-1.5$ |
| AFR | 7 | 0.64 | 0.21 | 0.15 | 0.24 | 0.22 | 44.6 | 45.2 | $+0.7$ |
| EASIA | 188 | 0.66 | 0.27 | 0.29 | 0.26 | 0.24 | 45.8 | 54.9 | $+8.3$ |
| All | 1,019 | 0.65 | 0.23 | 0.24 | 0.20 | 0.25 | 41.9 | 50.5 | $+8.3$ |

**(e)** Test-share gap by corpus

| Population | Store | PMC-Patients | Store and PMC-Patients | PubMed abstracts |
| --- | --- | --- | --- | --- |
| MENA | $-6.0$ ($p = 0.11$) | $+0.1$ | $-2.1$ ($p = 0.20$) | $-6.0$ ($p \leq 0.002$) |
| SASIA | $+0.8$ | $-7.0$ ($p = 0.004$) | $-5.6$ ($p = 0.012$) | $-8.2$ ($p \leq 0.002$) |
| LATAM | $+2.6$ | $-7.9$ ($p = 0.001$) | $-5.0$ ($p = 0.013$) | $-4.8$ ($p \leq 0.002$) |
| AFR | $-7.8$ ($p = 0.11$) | $-2.1$ | $-6.0$ ($p = 0.19$) | $-9.9$ ($p \leq 0.002$) |
| EASIA | $+5.9$ ($p = 0.039$) | $+0.9$ | $+2.3$ ($p = 0.040$) | $-1.7$ ($p \leq 0.002$) |

**Table S2 (continued).** Independent review by two authors (R1: P.N.S.; R2: M.A.) of 20 publications, each as abstract and full text. (f) Test-based versus bedside: agreement and Cohen's $\kappa$ for findings recorded as present with a single basis. (g) HPO classes recorded as present, lenient matching per document: share of each reviewer's classes matched in the other's record, workflow precision against the classes of either reviewer, and workflow recall of the classes on which both agreed. (h) Test share per full-text document (percentage points): workflow minus the mean of the two reviewers, and R1 minus R2. Intervals: 95%, 2,000 bootstrap resamples of publications. Across the 29 abstract and full-text documents with at least three classified findings from the workflow and from each reviewer, the test share of the workflow correlated with the mean of the two reviewers ($r = 0.85$) and exceeded it by 3.5 points (−2.6 to 10.3).

**(f)** Finding class

| Comparison | Findings | Agreement (%) | $\kappa$ |
|---|---:|---:|---:|
| R1 versus R2 | 392 | 93.4 (88.6 to 96.8) | 0.85 (0.76 to 0.92) |
| Workflow class versus basis agreed by R1 and R2 | 355 | 92.1 (88.5 to 95.5) | 0.82 (0.73 to 0.89) |
| Workflow class versus R1 | 802 | 91.1 (87.8 to 94.1) | 0.81 (0.73 to 0.88) |
| Workflow class versus R2 | 635 | 85.7 (80.3 to 90.5) | 0.71 (0.60 to 0.80) |

**(g)** HPO classes

| | Classes | | Matched in the other (%) | | Workflow (%) | |
|---|---:|---:|---:|---:|---:|---:|
| Source | R1 | R2 | R1 | R2 | Precision | Recall |
| Abstract | 107 | 97 | 86.0 | 93.8 | 96.9 | 93.9 |
| Full text | 619 | 568 | 80.5 | 87.0 | 93.1 | 77.1 |
| Both | 726 | 665 | 81.3 | 88.0 | 93.8 | 79.5 |

**(h)** Test share in full text

| Regional group | Documents | Workflow minus reviewers | R1 minus R2 |
|---|---:|---:|---:|
| EUR | 4 | +6.0 (4.1 to 8.6) | −4.9 (−11.2 to 0.6) |
| MENA | 4 | +4.3 (−3.1 to 11.6) | +11.0 (−0.7 to 29.7) |
| SASIA | 2 | −4.8 (−16.2 to 6.7) | 0.0 (−6.7 to 6.8) |
| LATAM | 4 | +1.2 (−15.9 to 19.8) | +1.3 (−19.8 to 22.0) |
| AFR | 2 | +1.4 (−1.8 to 4.6) | +9.3 (−3.5 to 22.0) |
| EASIA | 4 | −6.8 (−19.6 to 5.5) | −3.3 (−19.2 to 8.0) |
| All | 20 | +0.6 (−4.8 to 5.9) | +1.7 (−4.8 to 8.6) |

**Table S3:** Finding classes assigned to the 11,792 HPO classes observed in the corpora. Definitions and examples are those of the classification prompt (Supplementary Methods). Groups: test-based and bedside findings as used in all analyses; mixed and unclassified classes enter no count.

| Finding class | Definition (examples) | HPO classes | Group |
|---|---|---:|---|
| Symptom or history | Reported by the patient or family or taken from the history (pain, fatigue, developmental milestones, witnessed seizures, feeding difficulty) | 792 | bedside (symptom) |
| Clinical examination | Seen or measured at the bedside without special equipment beyond simple tools (dysmorphic features, skin findings, hypotonia, ataxia, hepatomegaly by palpation, height and weight, blood pressure, fever) | 3,066 | bedside (sign) |
| Laboratory | Test on blood, urine, cerebrospinal or other fluid (chemistry, metabolites, hormones, enzymes, cell counts, immunoglobulins, lymphocyte subsets, antibodies) | 2,123 | test-based |
| Imaging | Radiography, ultrasound, echocardiography, CT, MRI or other imaging | 2,858 | test-based |
| Physiological test | Instrument-based functional test (ECG, Holter, EEG, electromyography and nerve conduction, audiometry, electroretinography, visual fields, spirometry, polysomnography, slit-lamp or fundus examination) | 1,086 | test-based |
| Pathology | Biopsy, histology, microscopy of tissue or cells | 1,274 | test-based |
| Mixed | Commonly established in more than one way, or a broad grouping class | 569 | none |
| Unclassified | No valid class returned | 24 | none |

**Table S4:** Age and sex of the patients by population (Phenopacket Store, PMC-Patients and PubMed abstracts). Age band from age at report or, when missing, the HPO onset class. Percentages of age bands among patients with a known band; male among patients with stated sex. Patients without a band or without stated sex were dropped from the age- or sex-matched comparisons.

| | | Age band | | | | | Sex | |
|---|---:|---:|---:|---:|---:|---:|---:|---:|
| Population | Patients | Known (%) | Infant | Child | Adolescent | Adult | Known (%) | Male (%) |
| EUR | 27,163 | 55 | 14 | 31 | 12 | 43 | 66 | 50.7 |
| MENA | 6,022 | 58 | 18 | 44 | 14 | 23 | 65 | 53.7 |
| SASIA | 1,724 | 63 | 21 | 39 | 14 | 26 | 69 | 57.6 |
| LATAM | 1,676 | 58 | 12 | 34 | 13 | 41 | 71 | 49.3 |
| AFR | 251 | 57 | 18 | 29 | 16 | 37 | 64 | 56.2 |
| EASIA | 15,059 | 58 | 14 | 31 | 10 | 44 | 72 | 53.7 |

**Table S5:** Signs and symptoms by population. Signs: clinical-examination findings; symptoms: symptom or history findings. Population minus EUR (or first minus second group in the place-of-care contrasts): Mantel-Haenszel difference minus the permutation mean in $\log(1+n)$ signs and symptoms and in the share of symptoms among bedside findings (cases with at least one bedside finding). Strata: gene $\times$ corpus (total), additionally author region (patient-carried), age band (age-adjusted) or sex (sex-adjusted); place-of-care contrasts as in Table S9. $q$ (in brackets): Benjamini-Hochberg within each version (15 tests) and within the place-of-care family (21 tests); * $q < 0.05$, ** $q < 0.01$.

| Contrast | $\log(1 + \text{signs})$ | $\log(1 + \text{symptoms})$ | Symptom share of bedside |
| --- | ---: | ---: | ---: |
| *total* | | | |
| MENA vs EUR | $+0.123^{**}$ (0.0012) | $+0.042^{**}$ (0.0012) | $-0.014$ (0.099) |
| SASIA vs EUR | $+0.185^{**}$ (0.0012) | $+0.053^{**}$ (0.0012) | $-0.047^{**}$ (0.0037) |
| LATAM vs EUR | $+0.117^{**}$ (0.0012) | $+0.038^{**}$ (0.005) | $-0.014$ (0.33) |
| AFR vs EUR | $+0.192^{**}$ (0.0021) | $+0.017$ (0.59) | $-0.019$ (0.46) |
| EASIA vs EUR | $+0.051^{**}$ (0.0012) | $+0.012^{*}$ (0.04) | $-0.010$ (0.096) |
| *patient-carried* | | | |
| MENA vs EUR | $+0.027$ (0.62) | $-0.028$ (0.57) | $-0.014$ (0.66) |
| SASIA vs EUR | $+0.239^{*}$ (0.015) | $-0.011$ (0.93) | $-0.040$ (0.66) |
| LATAM vs EUR | $+0.148^{*}$ (0.015) | $+0.027$ (0.66) | $-0.023$ (0.67) |
| AFR vs EUR | $+0.057$ (0.62) | $+0.018$ (0.85) | $-0.007$ (0.94) |
| EASIA vs EUR | $+0.082$ (0.2) | $+0.036$ (0.57) | $+0.001$ (0.98) |
| *age-adjusted* | | | |
| MENA vs EUR | $+0.133^{**}$ (0.0015) | $+0.036^{*}$ (0.033) | $-0.019$ (0.17) |
| SASIA vs EUR | $+0.182^{**}$ (0.0015) | $+0.042$ (0.088) | $-0.053$ (0.052) |
| LATAM vs EUR | $+0.111^{**}$ (0.0015) | $+0.051^{*}$ (0.026) | $+0.008$ (0.65) |
| AFR vs EUR | $+0.300^{**}$ (0.0015) | $+0.058$ (0.094) | $-0.028$ (0.31) |
| EASIA vs EUR | $+0.057^{**}$ (0.0015) | $+0.008$ (0.38) | $-0.012$ (0.16) |
| *sex-adjusted* | | | |
| MENA vs EUR | $+0.129^{**}$ (0.0012) | $+0.042^{**}$ (0.0012) | $-0.012$ (0.31) |
| SASIA vs EUR | $+0.210^{**}$ (0.0012) | $+0.060^{**}$ (0.0012) | $-0.049^{*}$ (0.027) |
| LATAM vs EUR | $+0.117^{**}$ (0.0012) | $+0.057^{**}$ (0.0019) | $-0.011$ (0.47) |
| AFR vs EUR | $+0.290^{**}$ (0.0012) | $+0.070^{*}$ (0.035) | $-0.020$ (0.47) |
| EASIA vs EUR | $+0.040^{**}$ (0.0019) | $+0.006$ (0.42) | $-0.008$ (0.3) |
| *setting* | | | |
| MENA ancestry: MENA vs EUR care | $+0.083$ (0.11) | $+0.056$ (0.15) | $+0.010$ (0.81) |
| MENA ancestry, MENA care vs reference | $+0.124^{**}$ (0.0026) | $+0.035^{*}$ (0.01) | $-0.027$ (0.059) |
| MENA ancestry, EUR care vs reference | $+0.026$ (0.42) | $-0.001$ (0.96) | $-0.008$ (0.81) |
| SASIA ancestry, own-region care vs reference | $+0.167^{**}$ (0.0026) | $+0.015$ (0.6) | $-0.052^{*}$ (0.048) |
| AFR ancestry, own-region care vs reference | $+0.131$ (0.11) | $+0.094$ (0.13) | $+0.060$ (0.42) |
| LATAM ancestry, own-region care vs reference | $+0.124^{**}$ (0.0026) | $+0.014$ (0.58) | $-0.042$ (0.11) |
| EASIA ancestry, own-region care vs reference | $+0.062^{**}$ (0.0026) | $-0.000$ (0.96) | $-0.024^{**}$ (0.0084) |

**Table S6:** Test-based findings by population. (a) Share of test-based findings, population minus EUR, in percentage points, by analysis version. Mantel-Haenszel difference within gene × corpus strata (Store, PMC-Patients, PubMed abstracts) minus the mean of 2,000 permutations of population labels between reporting groups. Patient-carried: strata additionally by author region. Age- and sex-adjusted: age band or sex added to the strata. Infant to female: analyses within subsets. $n$ and groups: population cases and reporting groups in the total analysis. $q$: Benjamini-Hochberg within the family of the version (total, patient-carried, age-adjusted, sex-adjusted: 45 tests each; age and sex subsets: 270 tests); * $q < 0.05$, ** $q < 0.01$.

| | | | | | Adjusted | | Age band | | | | Sex | |
|---|---|---|---|---|---|---|---|---|---|---|---|---|
| Population | $n$ | Groups | Total | Patient-carried | Age | Sex | Infant | Child | Adolescent | Adult | Male | Female |
| MENA | 4,650 | 11,921 | $-5.5^{**}$ | $-2.5$ | $-4.3^{**}$ | $-4.6^{**}$ | $-6.7^{*}$ | $-4.9^{**}$ | $-1.2$ | $-2.7$ | $-6.6^{**}$ | $-2.2$ |
| SASIA | 1,494 | 7,802 | $-7.0^{**}$ | $-9.0$ | $-6.6^{**}$ | $-8.1^{**}$ | $-7.3$ | $-8.1^{**}$ | $-11.9^{*}$ | $-3.0$ | $-9.8^{**}$ | $-5.8^{*}$ |
| LATAM | 1,465 | 7,972 | $-4.6^{**}$ | $-6.5$ | $-3.3^{*}$ | $-4.6^{**}$ | $+0.3$ | $-4.1$ | $-12.6^{*}$ | $-2.0$ | $-6.0^{**}$ | $-3.2$ |
| AFR | 209 | 2,311 | $-9.0^{**}$ | $-5.2$ | $-6.2$ | $-10.0^{**}$ | $+3.8$ | $-9.5$ | $+5.2$ | $-11.9$ | $-11.4^{*}$ | $-8.0$ |
| EASIA | 13,145 | 15,492 | $-0.6$ | $-3.7$ | $+0.3$ | $+0.5$ | $-5.5^{**}$ | $+0.6$ | $+2.9$ | $+1.3$ | $+0.4$ | $+0.7$ |

*(b) Finding classes.* Difference in $\log(1+n)$ counts ($\times 100$), population minus EUR, total (T) and patient-carried (PC) versions; * $q < 0.05$, ** $q < 0.01$ (Benjamini-Hochberg within the 45 core outcomes of each version).

| | MENA | | SASIA | | LATAM | | AFR | | EASIA | |
|---|---|---|---|---|---|---|---|---|---|---|
| | T | PC | T | PC | T | PC | T | PC | T | PC |
| Laboratory | $+1.8$ | $+1.7$ | $+1.0$ | $-4.2$ | $+1.4$ | $-0.8$ | $-0.3$ | $-1.1$ | $+2.6^{**}$ | $+1.2$ |
| Imaging | $-1.2$ | $-4.3$ | $+0.6$ | $+6.7$ | $+0.7$ | $-0.9$ | $-1.2$ | $+0.7$ | $+1.8^{**}$ | $+1.0$ |
| Physiological test | $-1.5$ | $-5.9^{*}$ | $+0.1$ | $+2.4$ | $-0.9$ | $-5.0$ | $+0.7$ | $+2.7$ | $-0.8$ | $-1.0$ |
| Pathology | $-2.4^{**}$ | $+0.0$ | $-3.8^{**}$ | $-5.1$ | $-1.8$ | $-1.0$ | $-3.4$ | $-2.7$ | $+0.4$ | $-4.0$ |
| Signs (clinical exam) | $+12.3^{**}$ | $+2.6$ | $+18.5^{**}$ | $+23.9^{*}$ | $+11.7^{**}$ | $+14.7^{*}$ | $+18.9^{**}$ | $+5.7$ | $+5.2^{**}$ | $+8.5$ |
| Symptoms (history) | $+4.2^{**}$ | $-2.8$ | $+5.3^{**}$ | $-1.1$ | $+3.8^{**}$ | $+2.7$ | $+1.8$ | $+1.9$ | $+1.2$ | $+3.5$ |

**Table S6 (continued).** (c) Sensitivity to cases with no classified finding. Share of test-based findings, population minus EUR in percentage points (total version: Mantel-Haenszel difference within gene × corpus strata minus the mean of 2,000 permutations between reporting groups), with the main convention that a case whose observed classes are all mixed or unclassified has a share of 0, and after excluding such cases (`population_model.py terms -require-classified`). Cases: cases of the indicated population in eligible strata. $p$: two-sided permutation p-value (floor 0.0005).

| | All cases ($s_i = 0$ if no classified finding) | | | Cases with a classified finding | | |
|---|---|---|---|---|---|---|
| Population | Cases | Difference | $p$ | Cases | Difference | $p$ |
| MENA | 4,650 | -5.5 | 0.0005 | 4,418 | -5.6 | 0.0005 |
| South Asia | 1,494 | -7.0 | 0.0005 | 1,451 | -7.9 | 0.0005 |
| Latin America | 1,465 | -4.6 | 0.0005 | 1,401 | -4.9 | 0.0005 |
| Sub-Saharan Africa | 209 | -9.0 | 0.0005 | 198 | -9.0 | 0.0005 |
| East Asia | 13,145 | -0.6 | 0.1524 | 12,726 | -1.2 | 0.0065 |

**Table S7:** Share of test-based findings by age band and sex, joint analysis. Population minus EUR in percentage points, Mantel-Haenszel difference within gene × corpus × age band (or sex) strata minus the permutation mean, from one set of 2,000 joint permutations per population and variable; $n$: number of population cases in the subgroup. Interactions: difference of two subgroup excesses (age band minus adults; males minus females) with Benjamini-Hochberg $q$ over the 20 interaction contrasts in brackets. Subgroup analyses with separate permutations and their intervals are in Table S6 and Figure S2.

| | Subgroup difference from EUR | | | | | | Interaction (q) | | | |
|---|---|---|---|---|---|---|---|---|---|---|
| Population | Infant | Child | Adolescent | Adult | Male | Female | Infant − adult | Child − adult | Adolescent − adult | Male − female |
| MENA | −7.4 | −4.8 | −2.5 | −2.9 | −6.8 | −3.1 | −4.5 (0.33) | −1.9 (0.6) | +0.4 (0.96) | −3.7 (0.21) |
| $n$ | 356 | 692 | 176 | 452 | 1,167 | 1,020 | | | | |
| SASIA | −6.4 | −7.5 | −10.6 | −3.1 | −10.5 | −7.3 | −3.2 (0.61) | −4.3 (0.4) | −7.4 (0.33) | −3.1 (0.4) |
| $n$ | 137 | 230 | 80 | 197 | 451 | 341 | | | | |
| LATAM | +0.1 | −4.5 | −12.4 | −2.7 | −6.3 | −4.1 | +2.8 (0.7) | −1.8 (0.7) | −9.7 (0.33) | −2.2 (0.6) |
| $n$ | 70 | 192 | 63 | 291 | 426 | 440 | | | | |
| AFR | +3.3 | −11.2 | +3.5 | −12.1 | −14.7 | −4.9 | +15.5 (0.35) | +0.9 (0.96) | +15.6 (0.33) | −9.7 (0.33) |
| $n$ | 13 | 30 | 14 | 35 | 63 | 43 | | | | |
| EASIA | −6.1 | +0.0 | +2.5 | +0.4 | +0.0 | +0.1 | $-6.5^{*}$ (0.01) | −0.4 (0.92) | +2.1 (0.56) | −0.0 (0.96) |
| $n$ | 742 | 1,627 | 427 | 2,962 | 4,190 | 3,626 | | | | |

**Table S8:** Organ-system co-reporting, population against EUR. Global test: sum of squared standardized edge excesses (difference of Fisher-transformed within-gene correlations, minus the permutation mean), against 2,000 permutations of labels between reporting groups. No single edge reached $q < 0.05$ in any comparison. Cases: cases in strata with both populations (population cases in brackets).

| Population | Cases | Strata | Global statistic | Permutation mean | $p$ |
|---|---|---|---|---|---|
| *organ systems (22 nodes)* | | | | | |
| MENA | 21,389 (4,650) | 1,697 | 263 | 231 | 0.11 |
| SASIA | 12,519 (1,494) | 838 | 311 | 231 | 0.012 |
| LATAM | 12,901 (1,465) | 737 | 260 | 231 | 0.15 |
| AFR | 3,562 (209) | 142 | 638 | 231 | 0.018 |
| EASIA | 34,222 (13,145) | 2,372 | 317 | 231 | 0.003 |
| *test/bedside split (42 nodes)* | | | | | |
| MENA | 21,389 (4,650) | 1,697 | 1037 | 861 | 0.0015 |
| SASIA | 12,519 (1,494) | 838 | 1118 | 860 | 0.015 |
| LATAM | 12,901 (1,465) | 737 | 905 | 860 | 0.25 |
| AFR | 3,562 (209) | 142 | 1078 | 853 | 0.18 |
| EASIA | 34,222 (13,145) | 2,372 | 1023 | 860 | 0.0045 |

**Table S9:** Ancestry and place of care. Share of test-based findings, difference in percentage points between the first and second group, in PubMed-abstract and PMC-Patients cases with ancestry and place of care stated. Reference: patients of EUR or unstated ancestry cared for in the EUR geographic group. Mantel-Haenszel difference within gene $\times$ corpus strata minus the permutation mean, 2,000 permutations of labels between reporting groups. $n$: cases in the comparison (cases in the first group). $q$: Benjamini-Hochberg over the 15 per-ancestry contrasts, and for the pooled rows over the 15 pooled tests (three contrasts, five outcomes; `setting_pooled.py`). [a]Strata gene $\times$ corpus $\times$ ancestry, so that the comparison is within one ancestry. The per-ancestry rows set the test share of a case without a classified finding to 0, as in the main comparison; the pooled rows exclude such cases, which explains small differences between the two parts (for example MENA own-region care −8.0 against −7.4 points).

| Ancestry | Contrast | Difference | $q$ | $n$ (first group) |
| --- | --- | ---: | ---: | ---: |
| *pooled over all five non-European ancestries* ($q$ within the pooled family) | | | | |
| all | own-region care vs reference | −3.8 | 0.0012 | 26,123 (8,248) |
| | EUR care vs reference | −2.2 | 0.068 | 9,065 (1,116) |
| | own-region care vs EUR care[a] | −4.1 | 0.037 | 1,633 (1,166) |
| *per ancestry* ($q$ over the 15 contrasts) | | | | |
| MENA | own-region care vs reference | −8.0 | 0.0037 | 11,944 (1,673) |
| | EUR care vs reference | −0.4 | 0.81 | 5,017 (581) |
| | own-region care vs EUR care | −7.2 | 0.019 | 824 (507) |
| SASIA | own-region care vs reference | −9.4 | 0.0037 | 5,367 (512) |
| | EUR care vs reference | −3.7 | 0.36 | 1,345 (83) |
| | own-region care vs EUR care | −14.5 | 0.16 | 81 (51) |
| AFR | own-region care vs reference | −12.5 | 0.015 | 1,528 (62) |
| | EUR care vs reference | −2.4 | 0.42 | 3,235 (202) |
| | own-region care vs EUR care | −5.2 | 0.66 | 53 (20) |
| LATAM | own-region care vs reference | −1.9 | 0.36 | 7,164 (529) |
| | EUR care vs reference | −6.1 | 0.029 | 2,299 (205) |
| | own-region care vs EUR care | +2.2 | 0.81 | 110 (72) |
| EASIA | own-region care vs reference | −1.4 | 0.029 | 22,906 (5,810) |
| | EUR care vs reference | −4.8 | 0.27 | 1,950 (91) |
| | own-region care vs EUR care | +4.6 | 0.34 | 680 (600) |

**Table S10:** Country-level resources of the place of care. Upper part: slope per 10-fold increase of each covariate, with gene $\times$ corpus fixed effects, 41,155 PubMed-abstract and PMC-Patients cases in 103 countries (105 for GDP); 95% confidence intervals from a bootstrap over countries; $q$: Benjamini-Hochberg over the nine tests, covariate permuted between countries 2,000 times. Lower part: population differences from EUR in the share of test-based findings (points) and in $\log(1 + n)$ bedside findings, without and with health expenditure in the model.

| Covariate (per 10-fold) | Test share (points) | $\log(1 + n)$ test-based | $\log(1 + n)$ bedside |
| --- | ---: | ---: | ---: |
| Health expenditure per capita | +5.0 [4.3, 6.1], $q = 0.00075$ | +0.019 [0.003, 0.035], $q = 0.059$ | −0.112 [−0.145, −0.093], $q = 0.00075$ |
| GDP per capita (PPP) | +9.6 [7.0, 11.9], $q = 0.00075$ | +0.038 [0.004, 0.068], $q = 0.025$ | −0.214 [−0.268, −0.165], $q = 0.00075$ |
| Physicians per 1,000 | +9.2 [5.2, 12.7], $q = 0.00075$ | +0.029 [−0.027, 0.086], $q = 0.058$ | −0.220 [−0.281, −0.149], $q = 0.00075$ |

| Population | Test share (points)<br>without → with expenditure | Bedside, $\log(1 + n)$<br>without → with |
| --- | :---: | ---: |
| MENA | −5.4 → −1.2 | +0.140 → +0.063 |
| SASIA | −7.8 → +0.5 | +0.178 → +0.028 |
| LATAM | −4.6 → −1.3 | +0.123 → +0.063 |
| AFR | −7.4 → −3.7 | +0.171 → +0.104 |
| EASIA | −1.6 → +1.0 | +0.058 → +0.011 |

**Table S11:** Population contrasts in case-to-case similarity. Excess $z$-similarity of A-A pairs over A-B pairs and of B-B pairs over A-B pairs, relative to the mean of 1,000 permutations of population labels between reporting groups. Total: strata gene × corpus; patient-carried: strata gene × corpus × author region. Pairs: within-gene, cross-publication pairs used in the model; units: exchangeable blocks of a reporting group's cases. $q$: Benjamini-Hochberg over the 60 contrasts; * $q < 0.05$, ** $q < 0.01$ (smallest observed $q$ 0.0075).

| | | | Total | | | Patient-carried | | |
|---|---|---|---|---|---|---|---|---|
| A-B | Pairs | Genes | A-A vs A-B | B-B vs A-B | Units | A-A vs A-B | B-B vs A-B | Units |
| MENA-EUR | 680,145 | 1,920 | $+0.17^{**}$ | +0.02 | 17,167 | +0.12 | −0.01 | 4,636 |
| EUR-EASIA | 1,140,700 | 2,041 | −0.07 | $+0.23^{**}$ | 26,841 | −0.06 | +0.06 | 2,237 |
| MENA-EASIA | 266,579 | 1,613 | −0.07 | $+0.15^{**}$ | 11,841 | −0.03 | +0.09 | 511 |
| EUR-SASIA | 436,332 | 822 | −0.00 | +0.10 | 9,955 | +0.06 | −0.15 | 1,074 |
| MENA-SASIA | 31,247 | 746 | +0.06 | −0.04 | 3,240 | $+0.11^{*}$ | $-0.19^{*}$ | 133 |
| EASIA-SASIA | 149,427 | 753 | $+0.18^{*}$ | −0.03 | 6,909 | $+0.28^{**}$ | −0.21 | 188 |
| EUR-LATAM | 486,873 | 715 | −0.06 | −0.01 | 10,066 | −0.08 | +0.02 | 1,573 |
| MENA-LATAM | 30,171 | 624 | +0.04 | −0.05 | 2,745 | +0.01 | +0.02 | 183 |
| EASIA-LATAM | 162,198 | 673 | +0.08 | −0.01 | 6,623 | −0.04 | −0.04 | 244 |
| SASIA-LATAM | 6,437 | 370 | +0.05 | −0.02 | 1,388 | −0.24 | +0.24 | 43 |
| EUR-AFR | 238,533 | 145 | +0.02 | −0.41 | 2,506 | $+0.15^{*}$ | −0.69 | 1,064 |
| MENA-AFR | 10,527 | 140 | $+0.65^{**}$ | −0.48 | 691 | $+0.59^{**}$ | $-0.62^{**}$ | 135 |
| EASIA-AFR | 50,375 | 130 | $+0.65^{**}$ | −0.54 | 1,575 | $+0.66^{*}$ | −0.53 | 46 |
| SASIA-AFR | 1,478 | 86 | $+0.69^{*}$ | −0.46 | 295 | +0.10 | −0.07 | 34 |
| LATAM-AFR | 1,458 | 82 | +0.32 | −0.43 | 275 | +0.43 | −0.53 | 50 |

**Table S12:** Within-population versus outside similarity. Excess $z$-similarity of P-P pairs over pairs of P with all other populations pooled, relative to the permutation mean (1,000 permutations between reporting groups). $q$: Benjamini-Hochberg over the 12 tests.

| | Total | | Patient-carried | |
|---|---|---|---|---|
| Population P | Excess | $q$ | Excess | $q$ |
| EASIA | +0.216 | 0.012 | +0.071 | 0.35 |
| MENA | +0.058 | 0.19 | +0.078 | 0.19 |
| LATAM | +0.004 | 0.96 | +0.168 | 0.13 |
| SASIA | +0.040 | 0.72 | −0.208 | 0.19 |
| AFR | −0.500 | 0.46 | −0.747 | 0.066 |
| EUR | −0.038 | 0.46 | −0.024 | 0.60 |

**Table S13:** Ranking of the causative gene against the HPO gene annotations (5,193 genes, leave-publication-out). Upper part: within each population, cases with both test-based and bedside findings; loss: mean $\log_2$ rank with bedside findings only minus $\log_2$ rank with all findings, 95% bootstrap interval over cases; top 10: percentage of cases with the causative gene in the top 10. Lower part: population minus EUR, Mantel-Haenszel difference within gene × corpus (total) or gene × corpus × author region (patient-carried) strata minus the permutation mean (2,000 permutations between reporting groups); negative $\log_2$ rank differences mean better ranks. $q$ (in brackets): Benjamini-Hochberg over the 30 tests of each version; * $q < 0.05$, ** $q < 0.01$. Population cases in brackets after the population.

| Population | Cases | Loss ($\log_2$ rank) | Top 10, all (%) | Top 10, bedside only (%) |
| --- | --- | --- | --- | --- |
| EUR | 12,403 | +2.03 [1.99, 2.08] | 42.1 | 19.7 |
| MENA | 3,247 | +1.99 [1.90, 2.08] | 43.0 | 20.1 |
| SASIA | 956 | +2.20 [2.02, 2.38] | 45.7 | 22.6 |
| LATAM | 865 | +1.95 [1.77, 2.13] | 48.8 | 27.3 |
| AFR | 127 | +1.94 [1.51, 2.35] | 50.4 | 25.2 |
| EASIA | 7,636 | +2.15 [2.09, 2.21] | 45.9 | 21.4 |

| Population | $\log_2$ rank, all | $\log_2$ rank, bedside only | $\log_2$ rank, test-based only | Top 10, all | Coverage | Loss |
| --- | --- | --- | --- | --- | --- | --- |
| *total* | | | | | | |
| MENA (4,643) | $-0.15^{*}$ (0.025) | $-0.29^{**}$ (0.0015) | −0.02 (0.86) | +0.013 (0.2) | $+0.026^{**}$ (0.0015) | −0.06 (0.35) |
| SASIA (1,493) | $-0.30^{**}$ (0.0037) | $-0.41^{**}$ (0.0015) | −0.12 (0.28) | +0.024 (0.15) | $+0.031^{**}$ (0.0046) | −0.14 (0.2) |
| LATAM (1,465) | $-0.30^{**}$ (0.0015) | $-0.45^{**}$ (0.0015) | $-0.29^{**}$ (0.0037) | +0.021 (0.2) | +0.014 (0.25) | −0.12 (0.27) |
| AFR (209) | −0.01 (0.97) | −0.51 (0.37) | +0.08 (0.87) | +0.031 (0.77) | +0.004 (0.88) | −0.37 (0.099) |
| EASIA (13,138) | $-0.28^{**}$ (0.0015) | $-0.30^{**}$ (0.0015) | $-0.16^{**}$ (0.0015) | $+0.026^{**}$ (0.0015) | $+0.038^{**}$ (0.0015) | +0.01 (0.87) |
| *patient-carried* | | | | | | |
| MENA (840) | −0.24 (0.24) | −0.23 (0.45) | −0.06 (0.74) | +0.014 (0.67) | +0.022 (0.37) | +0.07 (0.71) |
| SASIA (114) | −0.20 (0.67) | −0.31 (0.67) | −0.06 (0.85) | +0.043 (0.67) | +0.030 (0.67) | −0.23 (0.67) |
| LATAM (229) | −0.51 (0.14) | −0.83 (0.06) | −0.56 (0.14) | +0.041 (0.67) | +0.057 (0.14) | −0.18 (0.67) |
| AFR (99) | +0.31 (0.67) | −0.28 (0.67) | +0.18 (0.71) | −0.041 (0.67) | −0.024 (0.67) | −0.36 (0.67) |
| EASIA (632) | +0.17 (0.67) | −0.06 (0.85) | +0.56 (0.13) | −0.026 (0.67) | −0.003 (0.88) | −0.07 (0.85) |

**Table S13 (continued).** Random-removal control. For the same paired cases, geometric mean of the paired causative-gene rank ratios (95% interval from 1,000 bootstrap resamples of cases) for the bedside-only profile relative to the full profile, for a random subset of the same size as the bedside profile relative to the full profile, and for the bedside-only profile relative to the random subset. Top ten: percentage of cases with the causative gene in the top 10 under the full profile, the bedside-only profile and the random subset.

| Population | Cases | Bedside only | Random subset | Bedside vs random | Top ten, full | Top ten, bedside | Top ten, random |
| --- | --- | --- | --- | --- | --- | --- | --- |
| EUR | 12,403 | 4.09 (3.95–4.24) | 2.50 (2.43–2.58) | 1.63 (1.58–1.69) | 42.1 | 19.7 | 26.6 |
| MENA | 3,247 | 3.98 (3.71–4.25) | 2.52 (2.39–2.66) | 1.58 (1.47–1.68) | 43.0 | 20.1 | 26.7 |
| East Asia | 7,636 | 4.44 (4.24–4.63) | 2.60 (2.50–2.70) | 1.71 (1.63–1.79) | 45.9 | 21.4 | 29.2 |
| South Asia | 956 | 4.59 (4.07–5.27) | 2.63 (2.36–2.91) | 1.75 (1.53–1.99) | 45.7 | 22.6 | 31.3 |
| Latin America | 865 | 3.87 (3.41–4.39) | 2.77 (2.48–3.07) | 1.40 (1.24–1.59) | 48.8 | 27.3 | 31.2 |
| Sub-Saharan Africa | 127 | 3.83 (2.86–5.25) | 2.19 (1.67–2.87) | 1.75 (1.25–2.50) | 50.4 | 25.2 | 36.2 |

**Table S13 (continued).** Bedside restriction and random removal in Exomiser and LIRICAL. The same paired cases and profiles as above were ranked with Exomiser 15.1.0 (phenotype-only preset; hiPhive with all species and protein interactions, or with human data only) and LIRICAL 2.4.2 (phenotype only), excluding cases whose causative gene is outside the tool's gene set. Columns as in the random-removal control; Pooled: all regional groups together.

| Tool | Population | Cases | Bedside only | Random subset | Bedside vs random | Top ten, full | Top ten, bedside | Top ten, random |
|---|---|---|---|---|---|---|---|---|
| Exomiser hiPhive (all species, PPI) | EUR | 12,264 | 4.76 (4.57–4.96) | 3.14 (3.03–3.25) | 1.52 (1.46–1.58) | 42.0 | 19.2 | 25.0 |
| | MENA | 3,231 | 4.57 (4.23–4.93) | 3.11 (2.92–3.34) | 1.47 (1.37–1.58) | 41.9 | 19.4 | 25.2 |
| | East Asia | 7,555 | 5.02 (4.77–5.31) | 3.31 (3.17–3.45) | 1.51 (1.44–1.60) | 43.4 | 19.2 | 24.9 |
| | South Asia | 953 | 4.81 (4.18–5.60) | 3.02 (2.67–3.41) | 1.60 (1.38–1.84) | 42.8 | 18.8 | 26.2 |
| | Latin America | 858 | 5.36 (4.61–6.35) | 3.93 (3.42–4.54) | 1.37 (1.16–1.60) | 50.1 | 23.1 | 30.4 |
| | Sub-Saharan Africa | 126 | 4.38 (3.16–6.30) | 2.62 (1.92–3.62) | 1.67 (1.16–2.42) | 42.9 | 22.2 | 25.4 |
| | Pooled | 24,987 | 4.83 (4.70–4.98) | 3.20 (3.12–3.28) | 1.51 (1.47–1.55) | 42.7 | 19.4 | 25.2 |
| Exomiser hiPhive (human only) | EUR | 12,264 | 5.20 (5.00–5.39) | 3.06 (2.97–3.17) | 1.70 (1.64–1.76) | 44.2 | 20.1 | 26.8 |
| | MENA | 3,231 | 4.91 (4.57–5.32) | 3.00 (2.82–3.20) | 1.64 (1.53–1.76) | 44.5 | 20.2 | 27.0 |
| | East Asia | 7,555 | 5.27 (5.02–5.55) | 3.11 (2.99–3.25) | 1.70 (1.61–1.77) | 45.5 | 19.8 | 26.9 |
| | South Asia | 953 | 5.15 (4.47–5.88) | 3.05 (2.69–3.43) | 1.69 (1.46–1.94) | 45.3 | 19.4 | 27.4 |
| | Latin America | 858 | 5.42 (4.68–6.34) | 3.72 (3.27–4.23) | 1.46 (1.25–1.70) | 51.0 | 23.7 | 31.5 |
| | Sub-Saharan Africa | 126 | 4.46 (3.28–6.26) | 2.64 (1.94–3.76) | 1.69 (1.19–2.35) | 42.1 | 20.6 | 23.8 |
| | Pooled | 24,987 | 5.18 (5.06–5.33) | 3.09 (3.02–3.16) | 1.68 (1.63–1.72) | 44.9 | 20.1 | 27.0 |
| LIRICAL (phenotype-only) | EUR | 12,310 | 4.15 (4.01–4.28) | 2.59 (2.51–2.68) | 1.60 (1.55–1.66) | 45.4 | 23.6 | 30.7 |
| | MENA | 3,231 | 4.46 (4.16–4.79) | 2.84 (2.69–3.03) | 1.57 (1.48–1.68) | 48.1 | 23.1 | 29.6 |
| | East Asia | 7,610 | 4.47 (4.28–4.68) | 2.74 (2.63–2.86) | 1.63 (1.56–1.72) | 44.5 | 20.8 | 27.8 |
| | South Asia | 955 | 4.45 (3.95–5.03) | 2.76 (2.47–3.13) | 1.61 (1.42–1.84) | 42.9 | 19.9 | 27.9 |
| | Latin America | 860 | 4.01 (3.51–4.59) | 2.90 (2.56–3.31) | 1.38 (1.21–1.57) | 47.1 | 23.5 | 29.7 |
| | Sub-Saharan Africa | 127 | 4.45 (3.27–6.09) | 2.18 (1.69–2.86) | 2.04 (1.44–2.75) | 43.3 | 23.6 | 31.5 |
| | Pooled | 25,093 | 4.29 (4.18–4.39) | 2.68 (2.63–2.74) | 1.60 (1.56–1.64) | 45.4 | 22.5 | 29.5 |

**Table S14:** Causative-gene recovery by nearest-case phenotype similarity, population X versus EUR. Difference: mean over gene × query-corpus strata of the difference in mean $\log_2$ rank (negative: X recovered better); factor: $2^{\text{difference}}$. Excess: difference minus the mean of 2,000 permutations of labels between reporting groups within gene × corpus (total) or gene × corpus × author region (patient-carried). $q$: Benjamini-Hochberg over the 10 recovery tests (smallest observed $q$ 0.010).

| | | | | | Total | | Patient-carried | |
|---|---|---|---|---|---|---|---|---|
| X | Strata | Queries | Difference | Factor | Excess | $q$ | Excess | $q$ |
| MENA | 1,694 | 21,375 | −0.104 | 0.93 | −0.097 | 0.17 | −0.052 | 0.080 |
| EASIA | 2,371 | 34,220 | −0.147 | 0.90 | −0.145 | 0.010 | +0.003 | 0.88 |
| SASIA | 835 | 12,513 | −0.180 | 0.88 | −0.174 | 0.13 | −0.034 | 0.21 |
| LATAM | 737 | 12,901 | −0.205 | 0.87 | −0.195 | 0.11 | −0.010 | 0.88 |
| AFR | 142 | 3,562 | +0.042 | 1.03 | +0.064 | 0.88 | +0.005 | 0.98 |

**Table S15:** Causative-gene recovery by population and query corpus (unadjusted). Hits@1 and Hits@10: percentage of queries with the causative gene at rank 1 or within the top 10. Library: Store, PMC-Patients, PAVS Saudi literature and PubMed-abstract cases, excluding the query's publication and publications sharing an author. Clinical queries require a source-reported solved diagnosis.

| Population | Query corpus | Queries | Hits@1 | Hits@10 | Median rank |
|---|---|---:|---:|---:|---:|
| EUR | Phenopacket Store | 4,053 | 18.9 | 47.0 | 14 |
| | PMC-Patients | 1,914 | 10.8 | 48.6 | 11 |
| | PubMed abstracts | 20,408 | 13.9 | 49.1 | 11 |
| | PAVS US clinical | 121 | 1.7 | 14.0 | 125 |
| MENA | Phenopacket Store | 559 | 14.1 | 36.3 | 24 |
| | PMC-Patients | 586 | 12.1 | 48.0 | 12 |
| | PubMed abstracts | 4,582 | 13.1 | 44.3 | 15 |
| | PAVS Saudi literature | 977 | 5.7 | 21.2 | 74 |
| | PAVS Saudi clinical | 1,260 | 2.8 | 15.6 | 143.5 |
| EASIA | Phenopacket Store | 805 | 27.7 | 59.1 | 6 |
| | PMC-Patients | 2,110 | 16.2 | 54.9 | 8 |
| | PubMed abstracts | 11,852 | 17.5 | 54.6 | 8 |
| SASIA | Phenopacket Store | 39 | 28.2 | 56.4 | 6 |
| | PMC-Patients | 216 | 14.4 | 51.4 | 10 |
| | PubMed abstracts | 1,438 | 16.6 | 50.3 | 10 |
| LATAM | Phenopacket Store | 81 | 35.8 | 54.3 | 7 |
| | PMC-Patients | 202 | 16.8 | 48.0 | 11 |
| | PubMed abstracts | 1,364 | 17.4 | 54.7 | 8 |
| AFR | Phenopacket Store | 37 | 45.9 | 78.4 | 2 |
| | PMC-Patients | 27 | 11.1 | 48.1 | 13 |
| | PubMed abstracts | 178 | 10.7 | 51.7 | 9 |

**Table S15 (continued).** Solved routine clinical records against published cases of the same causative gene. (b) Findings per case; differences are routine minus published, weighted by the number of routine records per gene (95% intervals from 2,000 bootstrap resamples of genes). The Saudi literature cases were curated in the same database as the routine records; the other published cases were annotated by the procedures of their corpora. (c) Rank of the causative gene for routine queries by the number of test-based findings in the query, and the factor by which the rank changes per doubling of $1 + T$ and $1 + B$ in a joint linear model of $\log_2$ rank (gene bootstrap).

**(b)** Findings per case (routine / published, and difference)

| Routine records | Published reference | Genes | Records | Test-based | Bedside | No test-based finding (%) |
|---|---|---:|---:|---:|---:|---:|
| Saudi | All published | 785 | 1,549 | 0.72 / 2.09 | 2.07 / 2.79 | 57 / 26 |
| | | | | −1.38 (−1.52 to −1.25) | −0.72 (−0.90 to −0.55) | +31 (28 to 34) |
| Saudi | EUR | 686 | 1,374 | 0.71 / 2.06 | 2.08 / 2.23 | 58 / 23 |
| | | | | −1.35 (−1.53 to −1.18) | −0.15 (−0.37 to 0.06) | +35 (32 to 38) |
| Saudi | MENA | 566 | 1,234 | 0.74 / 2.11 | 2.08 / 3.12 | 57 / 26 |
| | | | | −1.38 (−1.58 to −1.19) | −1.04 (−1.39 to −0.73) | +31 (26 to 36) |
| Saudi | Saudi literature (PAVS) | 241 | 650 | 0.72 / 0.90 | 2.15 / 2.16 | 56 / 49 |
| | | | | −0.18 (−0.33 to −0.03) | −0.02 (−0.30 to 0.26) | +7 (1 to 13) |
| US | All published | 95 | 123 | 0.90 / 1.72 | 2.49 / 3.15 | 50 / 35 |
| | | | | −0.82 (−1.10 to −0.54) | −0.66 (−1.12 to −0.14) | +14 (6 to 23) |
| US | EUR | 92 | 120 | 0.88 / 1.71 | 2.50 / 2.67 | 50 / 34 |
| | | | | −0.84 (−1.15 to −0.52) | −0.17 (−0.70 to 0.36) | +16 (7 to 26) |

**(c)** Rank of the causative gene in routine queries

| | No test-based finding | | At least one | | Rank factor per doubling | |
|---|---:|---:|---:|---:|---:|---:|
| Queries | $n$ | Median rank | $n$ | Median rank | Test-based | Bedside |
| Saudi routine | 613 | 204 | 647 | 92 | 0.80 (0.68 to 0.97) | 1.59 (1.39 to 1.81) |
| US routine | 59 | 175 | 62 | 84 | 0.88 (0.58 to 1.33) | 1.78 (1.06 to 2.96) |

### Supplementary Figures

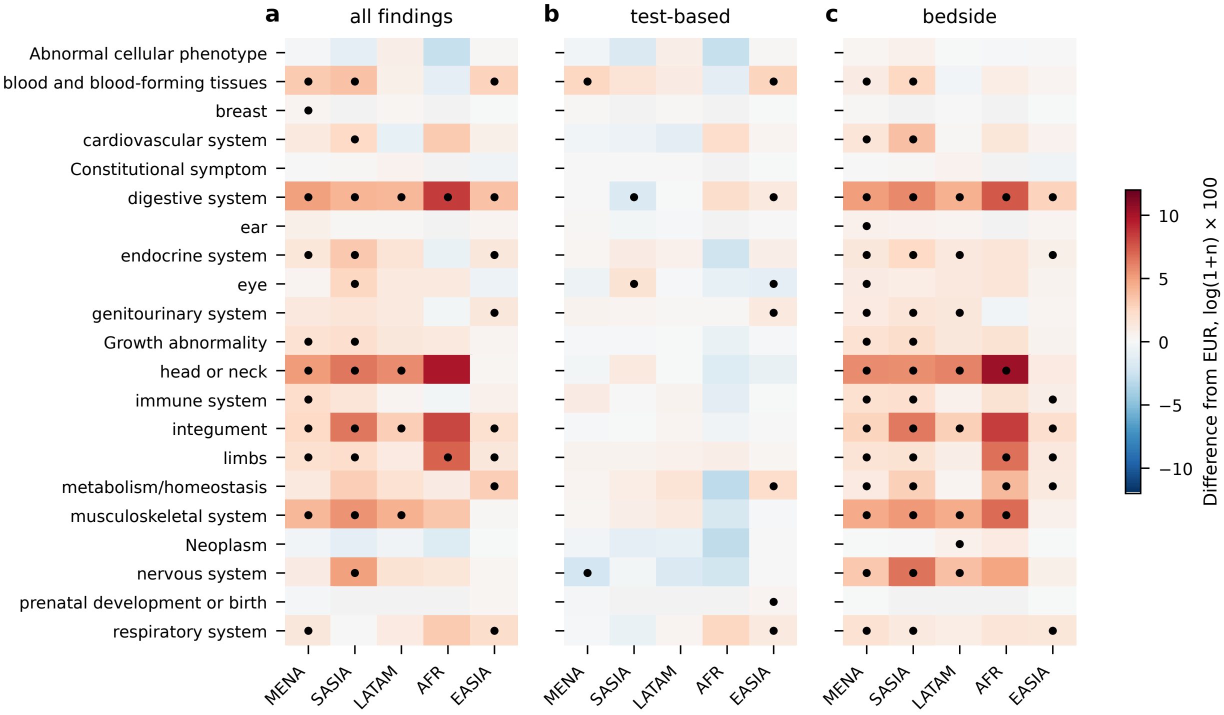


**Figure S1:** The bedside excess spans organ systems. Difference from EUR in $\log(1+n)$ counts ($\times 100$) of (a) all, (b) test-based and (c) bedside findings per organ system (children of *Phenotypic abnormality* with findings in at least 200 cases), total version: Mantel-Haenszel difference within gene $\times$ corpus strata minus the permutation mean. Dots mark $q < 0.05$ (Benjamini-Hochberg over the 294 organ-system outcomes of the total version). Grey: organ system below the case threshold for that population.

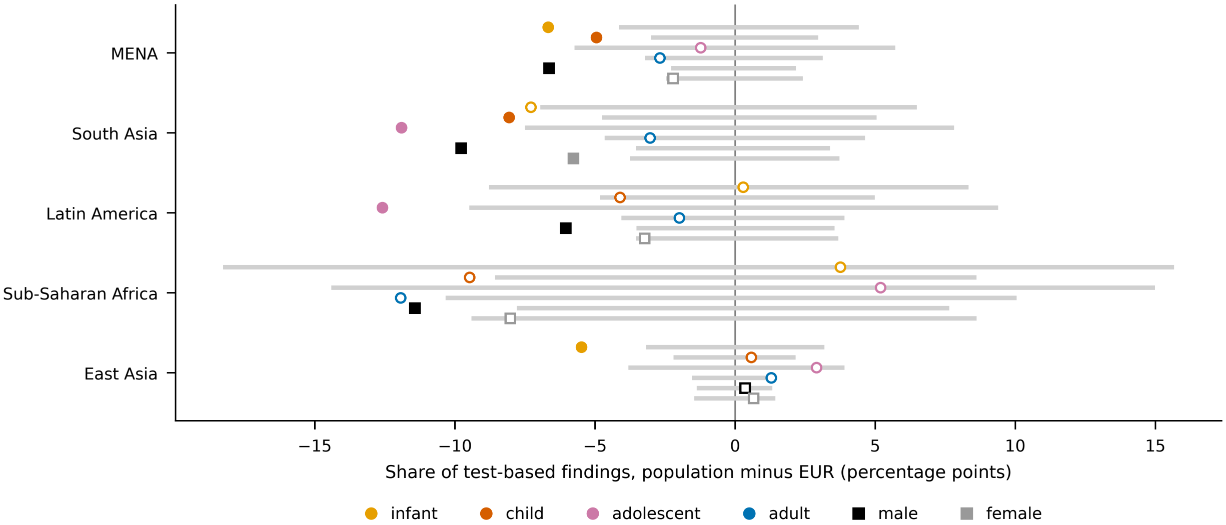


**Figure S2:** Share of test-based findings by age band and sex. Population minus EUR in percentage points, analysed separately within each age band and each sex (gene $\times$ corpus strata within the subgroup): Mantel-Haenszel difference minus the permutation mean (points) and central 95% of 2,000 permutations of labels between reporting groups (grey bars). Filled symbols: $q < 0.05$ (Benjamini-Hochberg over the 270 subgroup outcomes). Interaction tests are in Table S7.

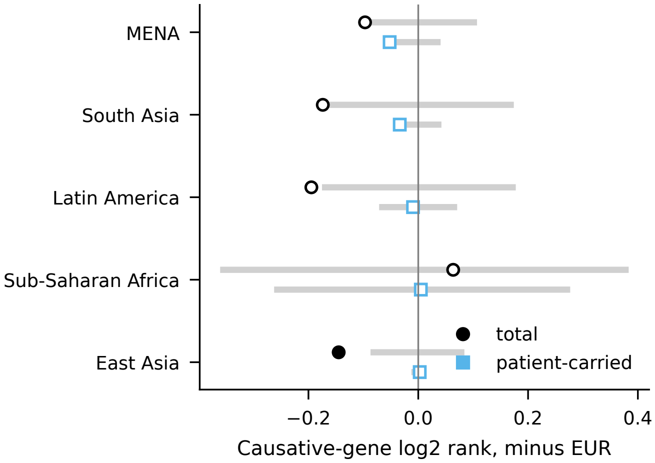


**Figure S3:** Causative-gene recovery by nearest-case phenotype similarity. Mean within gene $\times$ query-corpus difference in $\log_2$ rank of the causative gene for each population against EUR (negative: better), minus the permutation mean, in the total (circles) and patient-carried (squares) versions. Grey bars: central 95% of 2,000 permutations of labels between reporting groups. Filled symbols: $q < 0.05$ (Benjamini-Hochberg over the 10 recovery tests; Table S14).

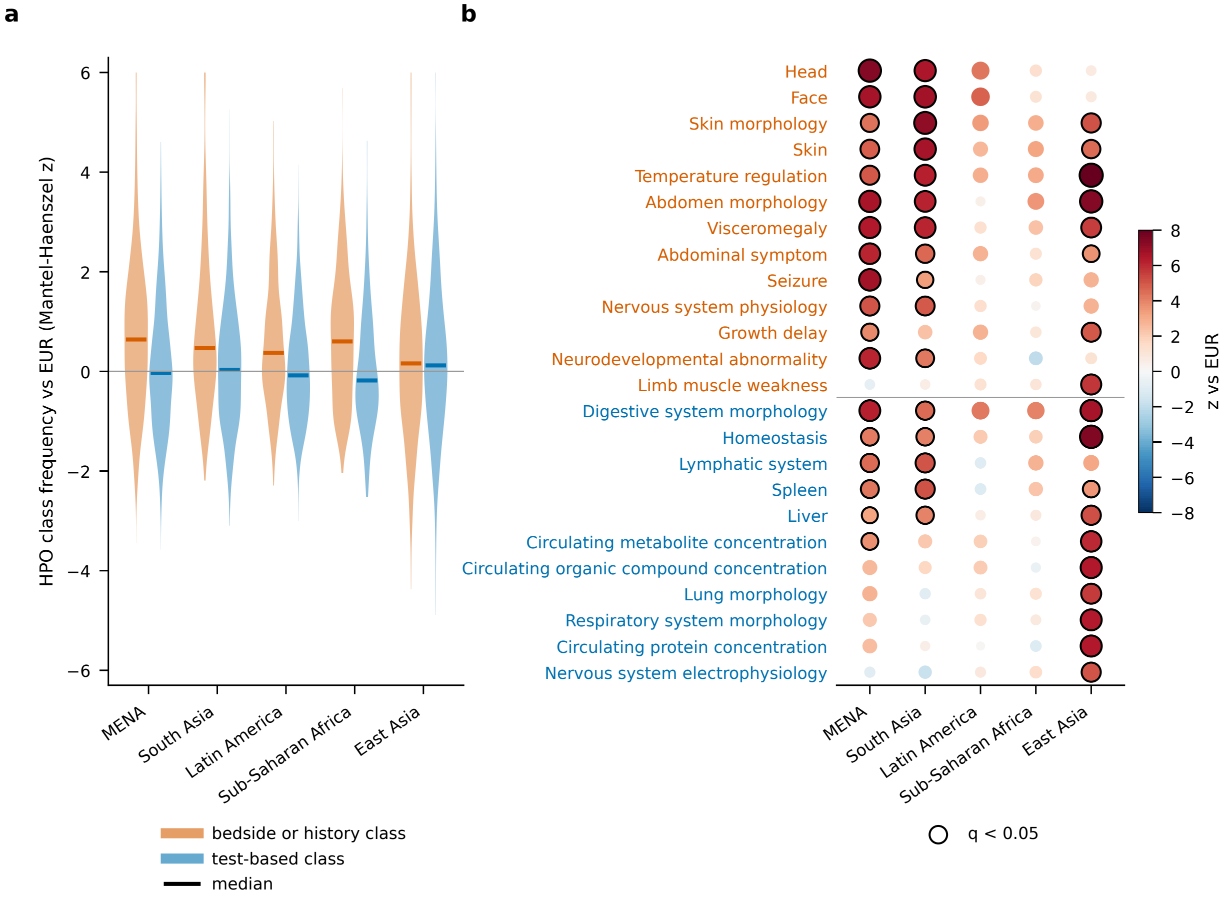


**Figure S4:** Individual findings shift along the bedside and test-based axis. (a) Mantel-Haenszel $z$-scores of every tested HPO class against EUR cases (total version), for classes whose findings are bedside or history (orange) or test-based (blue); bars mark medians, values beyond $\pm 6$ are drawn at $\pm 6$. Bedside and history classes: MENA 1,120, South Asia 775, Latin America 829, sub-Saharan Africa 316, East Asia 1,476; test-based classes: 1,885, 1,405, 1,416, 476 and 2,548. (b) The 24 grouping classes two to three levels below the root with the largest $|z|$ among those with $q < 0.05$ in at least one population; colour and size give $z$, black outline $q < 0.05$ (Benjamini-Hochberg over the classes of one comparison). Row labels are coloured by finding class (orange, bedside or history; blue, test-based), assigned when more than 60% of the observed classes below the grouping class are of one kind.

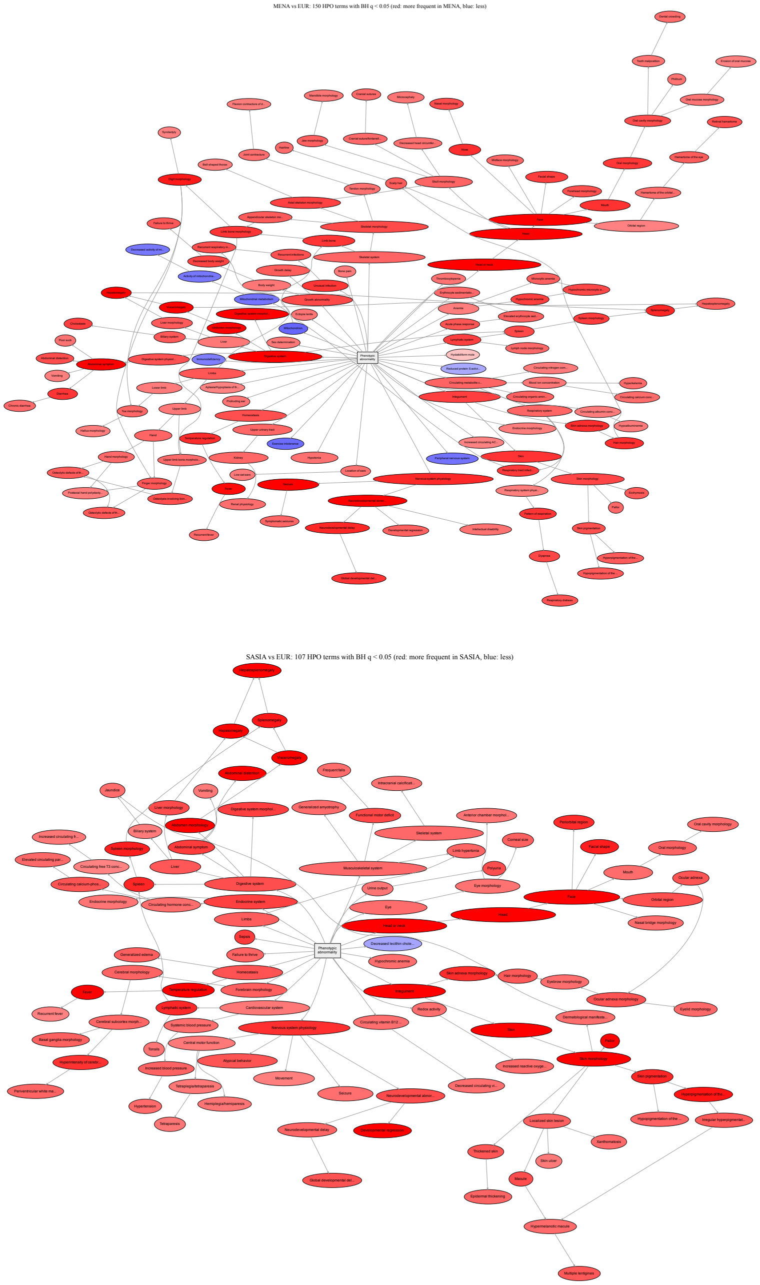


**Figure S5:** HPO classes with class-level Benjamini-Hochberg $q < 0.05$ against EUR (total version) and the *is a* links between them after transitive reduction, drawn radially from the root, for MENA (150 classes, top) and South Asian (107 classes, bottom) reports; the East Asian subgraph (231 classes) follows on the next page. Latin American and sub-Saharan African reports have no class at $q < 0.05$.

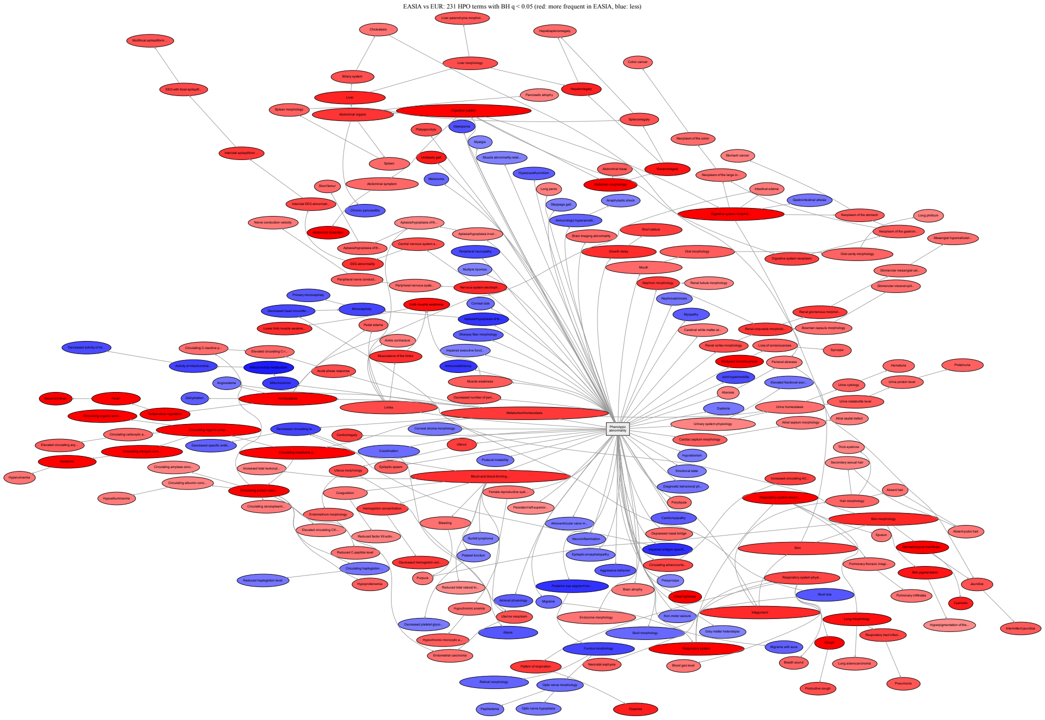


Figure S5 (continued). East Asian reports (231 classes).

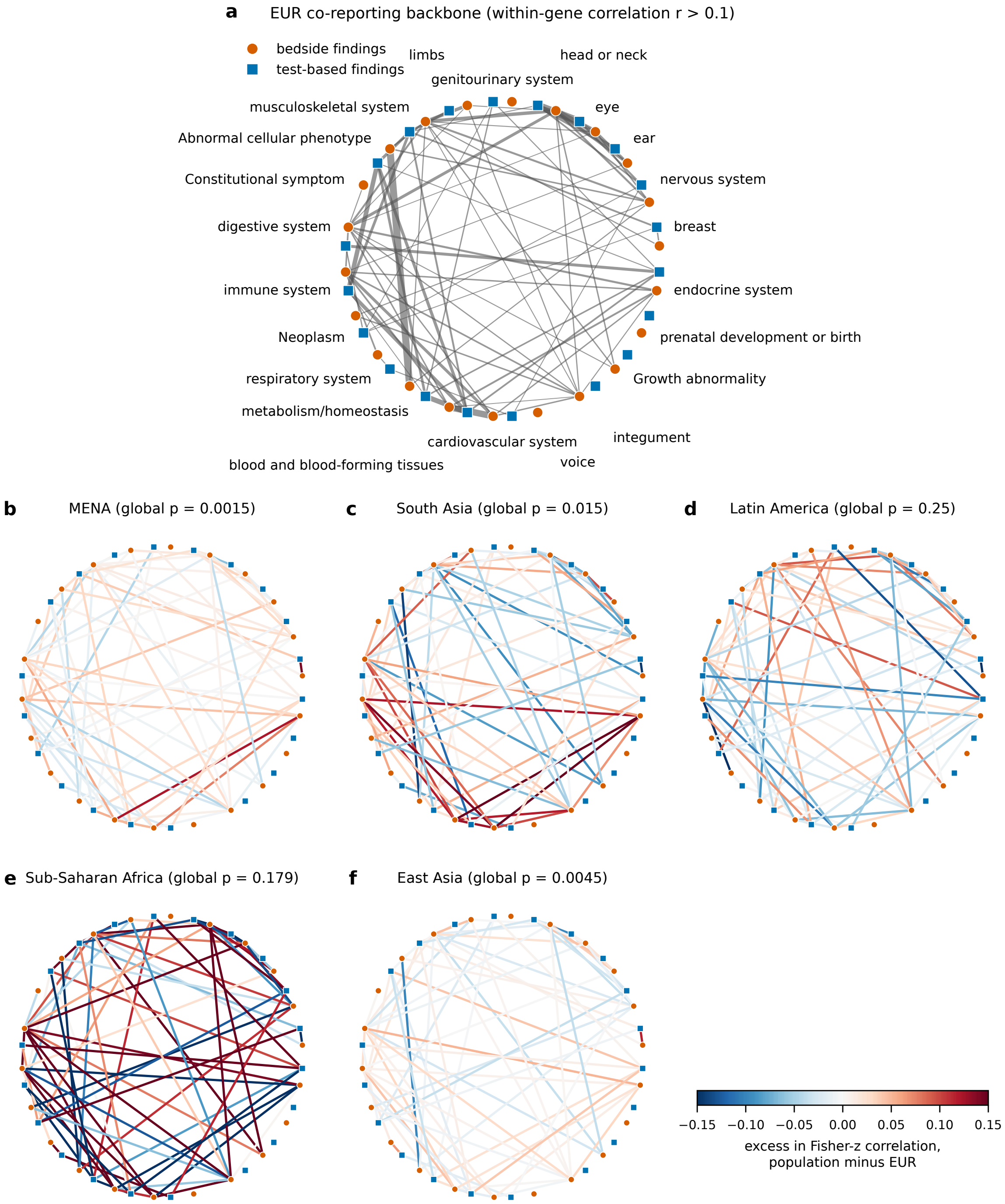


**Figure S6:** Organ-system co-reporting. Nodes: organ systems split into bedside (circles) and test-based (squares) findings, placed around a circle with the two nodes of one organ system adjacent. (a) EUR backbone: edges with a within-gene co-reporting correlation above 0.1 among all EUR cases; width proportional to the correlation. (b to f) The same edges coloured by the excess of the population over EUR in Fisher-transformed correlation (red: reported together more often). Global $p$ from the permutation test over all 861 edges (Table S8); no single edge reached $q < 0.05$.

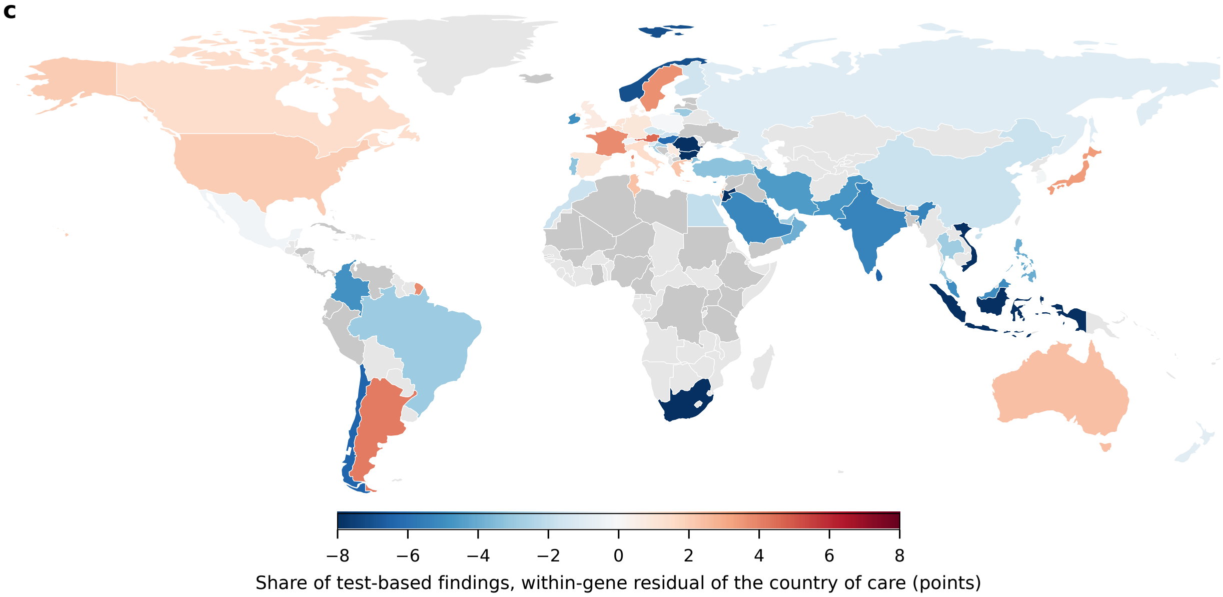


**Figure S7:** Country-level residual share of test-based findings. Countries of care are coloured by mean within-stratum residual test share in percentage points (gene $\times$ corpus fixed effects; 65 countries with at least 20 cases, 63 resolved at map scale). Darker grey marks countries with 1 to 19 cases; light grey marks countries with no cases.

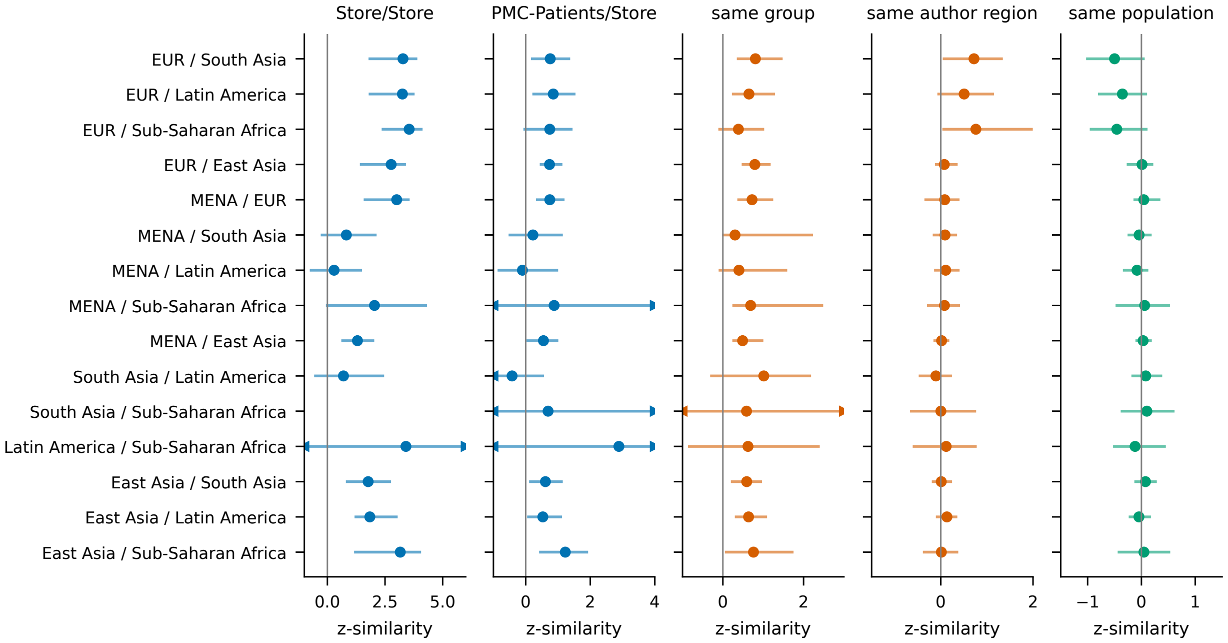


**Figure S8:** Curation and reporting group dominate the similarity between cases of the same gene, for all 15 pairs of populations. Selected coefficients of one ordinary least-squares model of $z$-similarity per pair of populations, for within-gene, cross-publication case pairs, with gene fixed effects and depth terms (patient-carried model, author-region terms included). Curation coefficients are relative to two abstract cases (Store/Store is absent where a pair has no Store cases of both populations); the same-group coefficient compares two cases from one reporting group (shared last author) with two cases from different groups; same population is the population indicator of the model. Bars: 95% confidence intervals from 200 bootstrap resamples of reporting groups; arrows mark intervals beyond the axis range.

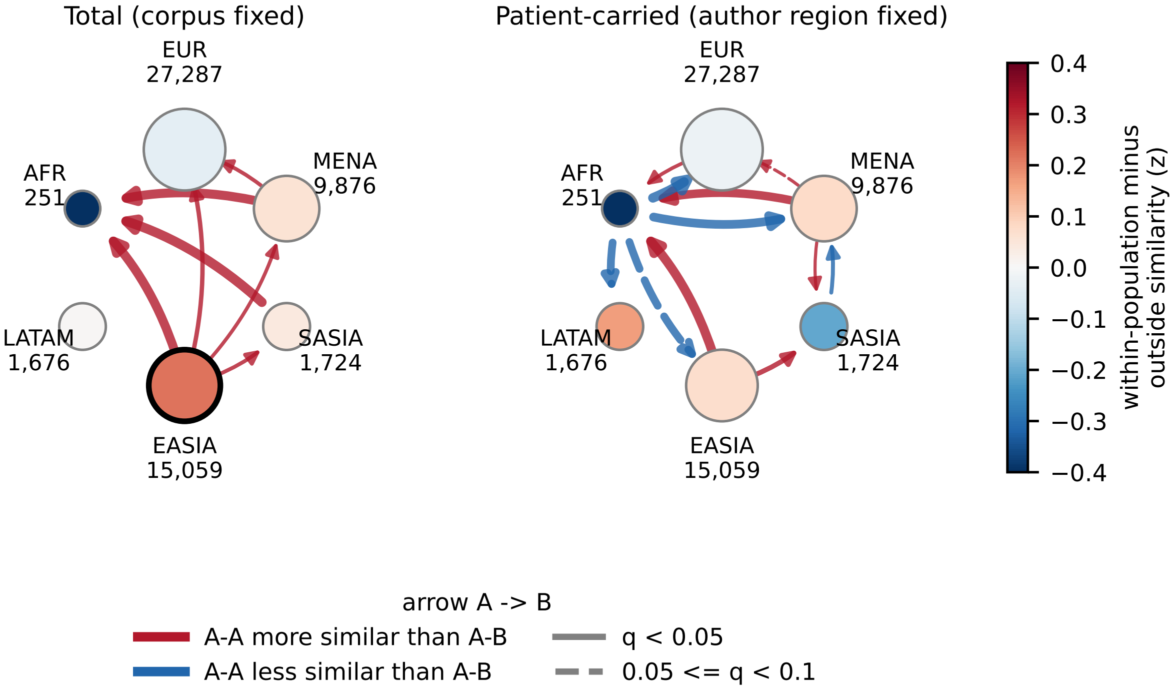


**Figure S9:** Phenotypic similarity between regional groups. Nodes are the six populations, sized by the number of cases (given beside each node) and coloured by the excess $z$-similarity of within-population pairs over pairs with all other populations pooled (black ring: $q < 0.05$). An arrow from A to B shows that A-A pairs are more (red) or less (blue) similar than A-B pairs, with width proportional to the excess; solid, $q < 0.05$; dashed, $0.05 \leq q < 0.1$ (Benjamini-Hochberg over 60 contrasts). Left: total version; right: patient-carried version.

**Table S16:** Sensitivity of the MENA and South Asian test-share differences to the placement of Pakistan and Afghanistan. The main analysis groups these countries with MENA. Here the 403 cases whose stated origin (or, where the population was assigned from the place of care, whose place of care) is Pakistan or Afghanistan are moved to South Asia (SASIA), and the total-version Mantel-Haenszel difference in the share of test-based findings against EUR (percentage points, minus the mean of 2,000 permutations between reporting groups within gene $\times$ corpus strata) is recomputed. $n$: cases in the comparison (cases of the population); `sensitivity_pakistan.py`.

| Labelling | Population | Difference (points) | $p$ | $n$ |
| --- | --- | ---: | ---: | ---: |
| Pakistan and Afghanistan in MENA (main) | MENA | −5.5 | 0.0005 | 21,389 (4,650) |
| | SASIA | −7.0 | 0.0005 | 12,519 (1,494) |
| Pakistan and Afghanistan in SASIA | MENA | −5.6 | 0.0005 | 20,874 (4,361) |
| | SASIA | −6.5 | 0.0005 | 13,467 (1,783) |

**Table S17:** Variance decomposition of within-gene case-to-case similarity. For each population pair, the pair model of the Supplementary Methods (patient-carried version) was fitted to the $z$-similarity of all cross-publication pairs of cases with the same gene. Between genes: share of the variance of $Z_{ij}$ explained by the gene fixed effects. Within genes: $R^2$ of the full model after removing gene means; unique: drop in $R^2$ when the layer is removed from the full model (95% intervals from 50 bootstrap resamples of reporting groups for the population term). Share: the unique contributions of the four phenotyping layers (depth, curation process, reporting group, author region) and of population, each divided by the full within-gene $R^2$. Pairs: cross-publication case pairs; `population_model.py pairs -r2-only`, `r2_summary.py`.

| | | | Between | Within | Unique within-gene $R^2$ | | | | | Share of $R^2$ | |
|---|---|---|---|---|---|---|---|---|---|---|---|
| Pair | Pairs | Genes | genes | $R^2$ | Depth | Curation | Group | Author | Population [95% CI] | Phenotyping | Population |
| EASIA-AFR | 50,375 | 130 | 0.19 | 0.044 | 0.0161 | 0.0153 | 0.0008 | 0.0025 | 0.0056 [0.0012, 0.0176] | 80% | 12.8% |
| EASIA-LATAM | 162,198 | 673 | 0.25 | 0.028 | 0.0149 | 0.0093 | 0.0006 | 0.0007 | 0.0000 [0.0000, 0.0005] | 90% | 0.0% |
| EASIA-SASIA | 149,427 | 753 | 0.26 | 0.023 | 0.0135 | 0.0057 | 0.0005 | 0.0002 | 0.0004 [0.0000, 0.0019] | 88% | 1.7% |
| EUR-AFR | 238,533 | 145 | 0.12 | 0.274 | 0.0015 | 0.2375 | 0.0001 | 0.0046 | 0.0002 [0.0000, 0.0045] | 89% | 0.1% |
| EUR-EASIA | 1,140,700 | 2041 | 0.22 | 0.072 | 0.0048 | 0.0553 | 0.0006 | 0.0004 | 0.0001 [0.0000, 0.0025] | 84% | 0.1% |
| EUR-LATAM | 486,873 | 715 | 0.19 | 0.135 | 0.0030 | 0.1186 | 0.0006 | 0.0018 | 0.0008 [0.0000, 0.0041] | 92% | 0.6% |
| EUR-SASIA | 436,332 | 822 | 0.19 | 0.148 | 0.0027 | 0.1275 | 0.0009 | 0.0016 | 0.0006 [0.0001, 0.0030] | 90% | 0.4% |
| LATAM-AFR | 1,458 | 82 | 0.25 | 0.057 | 0.0108 | 0.0202 | 0.0005 | 0.0103 | 0.0140 [0.0014, 0.0726] | 73% | 24.3% |
| MENA-AFR | 10,527 | 140 | 0.23 | 0.075 | 0.0121 | 0.0394 | 0.0014 | 0.0037 | 0.0210 [0.0034, 0.0497] | 76% | 28.1% |
| MENA-EASIA | 266,579 | 1613 | 0.28 | 0.037 | 0.0121 | 0.0135 | 0.0004 | 0.0007 | 0.0001 [0.0000, 0.0008] | 72% | 0.2% |
| MENA-EUR | 680,145 | 1920 | 0.22 | 0.114 | 0.0039 | 0.0946 | 0.0009 | 0.0005 | 0.0000 [0.0000, 0.0009] | 87% | 0.0% |
| MENA-LATAM | 30,171 | 624 | 0.32 | 0.066 | 0.0223 | 0.0322 | 0.0006 | 0.0021 | 0.0010 [0.0001, 0.0060] | 86% | 1.6% |
| MENA-SASIA | 31,247 | 746 | 0.33 | 0.059 | 0.0211 | 0.0263 | 0.0004 | 0.0028 | 0.0020 [0.0003, 0.0070] | 86% | 3.4% |
| SASIA-AFR | 1,478 | 86 | 0.26 | 0.077 | 0.0186 | 0.0185 | 0.0003 | 0.0147 | 0.0009 [0.0005, 0.0431] | 68% | 1.2% |
| SASIA-LATAM | 6,437 | 370 | 0.40 | 0.030 | 0.0191 | 0.0032 | 0.0023 | 0.0030 | 0.0015 [0.0002, 0.0184] | 92% | 5.0% |

**Table S18:** Bedside restriction within each corpus and region. Rank ratios compare bedside-only with full profiles for the same cases; intervals resample publications (2,000 draws). Top-ten recovery is in percent. Reporting-group intervals are released separately.

| Source | Region | $n$ | Rank ratio [95% interval] | Full | Bedside |
|---|---|---:|---|---:|---:|
| Store | EUR | 2563 | 2.66 [2.15, 3.48] | 48.0 | 31.0 |
| Store | MENA | 405 | 2.06 [1.54, 2.94] | 46.2 | 28.9 |
| Store | SASIA | 33 | 5.11 [2.04, 11.52] | 66.7 | 33.3 |
| Store | LATAM | 60 | 1.83 [1.30, 3.57] | 58.3 | 45.0 |
| Store | AFR | 22 | 1.05 [0.76, 1.49] | 59.1 | 59.1 |
| Store | EASIA | 556 | 3.61 [2.55, 5.10] | 53.6 | 33.3 |
| PMC-Patients | EUR | 1670 | 3.84 [3.48, 4.22] | 40.3 | 19.9 |
| PMC-Patients | MENA | 527 | 3.99 [3.31, 4.86] | 46.5 | 24.1 |
| PMC-Patients | SASIA | 191 | 3.69 [2.88, 4.78] | 50.8 | 29.3 |
| PMC-Patients | LATAM | 185 | 3.49 [2.54, 4.63] | 47.0 | 31.4 |
| PMC-Patients | AFR | 26 | 3.71 [2.23, 6.23] | 53.8 | 26.9 |
| PMC-Patients | EASIA | 1856 | 4.02 [3.63, 4.42] | 47.6 | 24.9 |
| Abstracts | EUR | 8170 | 4.74 [4.53, 4.96] | 40.6 | 16.2 |
| Abstracts | MENA | 2315 | 4.46 [4.08, 4.87] | 41.6 | 17.7 |
| Abstracts | SASIA | 732 | 4.84 [4.19, 5.67] | 43.4 | 20.4 |
| Abstracts | LATAM | 620 | 4.29 [3.62, 5.07] | 48.4 | 24.4 |
| Abstracts | AFR | 79 | 5.55 [3.69, 8.53] | 46.8 | 15.2 |
| Abstracts | EASIA | 5224 | 4.70 [4.45, 4.97] | 44.5 | 19.0 |

**Table S19:** Common-workflow source effects: full-text minus abstract model outputs. Count outcomes retain empty outputs; test-share pairs require classified findings in both views. Intervals use 5,000 publication bootstrap draws. The one-individual subset is based on output cardinality; in the 20 independently reviewed publications, the workflow and both reviewers identified the same number of patients in every document (Table S2).

| Subset | Outcome | Pairs | Difference | 95% interval |
|---|---|---:|---:|---|
| All | All terms | 59 | 13.92 | [11.61, 16.64] |
| All | Test-based terms | 59 | 4.34 | [3.37, 5.44] |
| All | Bedside terms | 59 | 8.88 | [7.14, 10.83] |
| All | Test share (points) | 53 | -0.65 | [-7.08, 5.69] |
| One individual | All terms | 48 | 14.48 | [11.88, 17.75] |
| One individual | Test-based terms | 48 | 4.25 | [3.12, 5.58] |
| One individual | Bedside terms | 48 | 9.73 | [7.71, 11.94] |
| One individual | Test share (points) | 42 | -1.85 | [-8.30, 4.54] |

**Table S20:** Supported exploratory gene–region comparisons after matching, with at least ten cases and three publications per group. None of the tested composition or term outcomes passed correction across its full analysis-version family. Zero indicates insufficient support rather than an estimated null effect.

| Matching beyond gene | Eligible comparisons |
| --- | ---: |
| Corpus | 342 |
| Corpus and author region | 3 |
| Corpus and care country, stated origin | 0 |
| Corpus, disease and allelic state | 6 |
| Corpus, disease and inheritance | 7 |
| Corpus, protein consequence and allelic state | 4 |
| Corpus, exact variant and allelic state | 0 |

**Table S21:** Source-checked frequency cohorts. Rows retain phenotype-specific assessed denominators; the patient count is not automatically the denominator. PMID links identify the source papers. Kabuki cohorts use the authors' causal KMT2D subset; the truncating-only sensitivity excludes two computationally assigned missense cases in PMID 25896430. Cohort and assessment details, source discrepancies and patient-level assessments are released with the annotations. Independent clinician validation is pending.

| PMID | Gene | Care country | Patients | Families | Rows |
|---|---|---|---:|---:|---:|
| 29482518 | KMT2D | China | 2 | 2 | 17 |
| 25896430 | KMT2D | China | 5 | 5 | 22 |
| 27536553 | MPV17 | South Korea | 4 | 3 | 14 |
| 31666973 | RPGRIP1 | Japan | 4 | 2 | 9 |

**Table S22:** Exploratory frequency ranking across 4,891 genes. All arms share query phenotypes, candidate genes and gene-derived information content. The first three arms share phenotype support; the final two separately add 12 positive disease–phenotype associations. MRR is mean reciprocal midrank; top ten is a percentage. Only three publications contribute queries. No sensitivity arm produced top-ten recovery.

| Reference | Queries | MRR | Median rank | Top ten |
|---|---:|---:|---:|---:|
| Unweighted | 12 | 0.004807 | 275.5 | 0.0 |
| Existing frequencies | 12 | 0.005040 | 307.0 | 0.0 |
| Updated frequencies | 12 | 0.005050 | 305.0 | 0.0 |
| Added associations, unweighted | 12 | 0.004849 | 270.5 | 0.0 |
| Added associations and frequencies | 12 | 0.005027 | 300.5 | 0.0 |

**Table S23:** Every eligible clinical query in the fixed-support comparison. Lower ranks are better. The stringent identity sensitivity retains all seven Saudi queries and US query Q0000078; the other four US records have consistent KMT2D gene targets but discordant within-gene patient linkage across source tables. Original phenotypes are preserved. Tied-rank bounds and all sensitivity ranks are released in the machine-readable outputs.

| Query | Gene | Cohort | Existing | Updated | Stringent |
| --- | --- | --- | ---: | ---: | --- |
| A0000134 | RPGRIP1 | Saudi | 70 | 70 | Yes |
| P0000920 | KMT2D | Saudi | 791 | 779 | Yes |
| P0001361 | RPGRIP1 | Saudi | 141 | 141 | Yes |
| P0001592 | RPGRIP1 | Saudi | 112 | 112 | Yes |
| P0001654 | KMT2D | Saudi | 366 | 366 | Yes |
| P0001742 | KMT2D | Saudi | 755 | 749 | Yes |
| P0002122 | MPV17 | Saudi | 86 | 86 | Yes |
| Q0000076 | KMT2D | US | 710 | 713 | No |
| Q0000077 | KMT2D | US | 1129 | 1129 | No |
| Q0000078 | KMT2D | US | 248 | 244 | Yes |
| Q0000079 | KMT2D | US | 194 | 194 | No |
| Q0000080 | KMT2D | US | 574 | 564 | No |

**Table S24:** Within-disorder source comparison for RPGRIP1-associated LCA6. German source: PMID 30576320, patients 14–17, four unrelated families; Japanese source: PMID 31666973, four patients in two families. Patient counts use explicit assessments. Family statuses are concordant for these traits; intervals are exact 95% binomial intervals (percent) across families. The German cataract-positive patient was aged 47; the Japanese table gives ages 1–9 with later tests at 7–15 years. Study, population and care country are confounded, precluding a population-effect estimate. This source comparison was kept separate from the frozen ranking annotation set.

| Finding | Care country | Patients | Families | Family interval |
|---|---|---:|---:|---|
| Nystagmus | Germany | 4/4 | 4/4 | [39.8, 100.0] |
| Nystagmus | Japan | 4/4 | 2/2 | [15.8, 100.0] |
| Cataract | Germany | 1/4 | 1/4 | [0.6, 80.6] |
| Cataract | Japan | 0/4 | 0/2 | [0.0, 84.2] |

**Table S25:** Bedside and test-based findings behind the test-share differences. Mantel-Haenszel difference from the comparison group within strata of causative gene and corpus, minus the permutation mean: test share in percentage points, bedside and test-based findings in $\log(1+n)$; Benjamini-Hochberg $q$ in brackets. (a) Regional group against EUR within each corpus ($n$: cases of the regional group in strata shared with EUR). (b) Ancestry and place of care in abstract and PMC-Patients cases with stated ancestry, as in Table S9; reference: patients of EUR or unstated ancestry cared for in the EUR geographic group ($n$: cases in shared strata, and cases of the first group).

**(a)** Regional group against EUR, by corpus

| Corpus | Group | $n$ | Test share | Bedside | Test-based |
| --- | --- | ---: | ---: | ---: | ---: |
| Abstracts | MENA | 3,963 | −6.0 (0.002) | +0.16 (0.002) | −0.01 (0.46) |
| Abstracts | SASIA | 1,295 | −8.2 (0.002) | +0.20 (0.002) | −0.01 (0.57) |
| Abstracts | LATAM | 1,236 | −4.9 (0.002) | +0.12 (0.002) | −0.01 (0.56) |
| Abstracts | AFR | 157 | −9.9 (0.004) | +0.19 (0.002) | −0.01 (0.81) |
| Abstracts | EASIA | 10,821 | −1.7 (0.002) | +0.07 (0.002) | +0.03 (0.002) |
| PMC-Patients | MENA | 317 | +0.2 (0.94) | −0.03 (0.62) | −0.04 (0.56) |
| PMC-Patients | SASIA | 135 | −6.9 (0.018) | +0.08 (0.46) | −0.21 (0.012) |
| PMC-Patients | LATAM | 123 | −7.8 (0.007) | +0.22 (0.019) | −0.08 (0.42) |
| PMC-Patients | AFR | 13 | −2.3 (0.81) | +0.12 (0.65) | −0.02 (0.95) |
| PMC-Patients | EASIA | 1,447 | +1.0 (0.48) | −0.03 (0.51) | +0.02 (0.62) |
| Store | MENA | 138 | −6.2 (0.21) | +0.16 (0.25) | −0.13 (0.42) |
| Store | SASIA | 21 | +1.0 (0.89) | +0.12 (0.56) | +0.11 (0.62) |
| Store | LATAM | 42 | +2.7 (0.62) | +0.17 (0.19) | +0.20 (0.33) |
| Store | AFR | 28 | −7.8 (0.25) | +0.40 (0.11) | −0.16 (0.62) |
| Store | EASIA | 458 | +5.9 (0.076) | −0.14 (0.23) | +0.06 (0.56) |

**(b)** Ancestry and place of care

| Ancestry | Cases | First group | Test share | Bedside | Test-based |
| --- | ---: | ---: | ---: | ---: | ---: |
| *Home-region care against reference* | | | | | |
| Pooled | 26,123 | 8,248 | −3.8 (0.001) | +0.08 (0.001) | −0.03 (0.001) |
| MENA | 10,936 | 1,557 | −7.4 (0.003) | +0.15 (0.003) | −0.07 (0.003) |
| SASIA | 4,904 | 495 | −9.8 (0.003) | +0.16 (0.003) | −0.12 (0.003) |
| LATAM | 6,689 | 512 | −3.0 (0.14) | +0.10 (0.007) | −0.04 (0.29) |
| AFR | 1,407 | 59 | −12.4 (0.016) | +0.20 (0.028) | −0.08 (0.33) |
| EASIA | 21,842 | 5,625 | −2.0 (0.003) | +0.05 (0.003) | −0.01 (0.30) |
| *EUR-group care against reference* | | | | | |
| Pooled | 9,065 | 1,116 | −2.2 (0.067) | +0.10 (0.001) | +0.02 (0.41) |
| MENA | 4,623 | 553 | +0.1 (0.94) | +0.04 (0.29) | +0.01 (0.68) |
| SASIA | 1,270 | 81 | −4.1 (0.32) | +0.19 (0.016) | +0.04 (0.66) |
| LATAM | 2,182 | 199 | −5.8 (0.027) | +0.21 (0.003) | +0.03 (0.67) |
| AFR | 2,987 | 194 | −2.8 (0.33) | +0.08 (0.12) | +0.03 (0.64) |
| EASIA | 1,822 | 89 | −5.1 (0.24) | +0.17 (0.032) | −0.04 (0.64) |
| *Home-region against EUR-group care, same ancestry* | | | | | |
| Pooled | 1,633 | 1,166 | −4.1 (0.037) | +0.03 (0.46) | −0.07 (0.067) |
| MENA | 753 | 457 | −7.1 (0.013) | +0.10 (0.096) | −0.11 (0.027) |
| SASIA | 71 | 45 | −9.1 (0.29) | +0.07 (0.73) | −0.17 (0.30) |
| LATAM | 106 | 70 | +0.5 (0.95) | −0.04 (0.80) | −0.06 (0.76) |
| AFR | 50 | 19 | −8.4 (0.48) | +0.33 (0.11) | +0.22 (0.21) |
| EASIA | 653 | 575 | +4.7 (0.29) | −0.20 (0.024) | +0.02 (0.81) |

**Table S26:** Regional differences in bedside and test-based findings after adjustment for features of the report. Regional group minus EUR among cases of the same causative gene (gene fixed effects): bedside and test-based findings in $\log(1+n)$, test share in percentage points; * 95% interval from 500 bootstrap resamples of genes excludes zero. (a) Abstract-derived cases; (b) PMC-Patients full-text patient summaries. Adjustments: report length ($\log_2$ words); the 16 report features of Table S27; publication year (linear), and cases published in 2015 or later; within journal (gene and journal fixed effects, 2,169 journals). (c) Findings per finding class, unadjusted, $\log(1+n)$.

**(a)** Abstracts

| Adjustment | Outcome | Cases | MENA | SASIA | LATAM | EASIA |
|---|---|---|---|---|---|---|
| Unadjusted | Bedside | 38,084 | +0.14* | +0.20* | +0.11* | +0.08* |
| | Test-based | 38,084 | −0.01 | −0.00 | −0.01 | +0.03* |
| | Test share | 36,293 | −5.7* | −7.8* | −4.8* | −1.9* |
| Report length | Bedside | 38,084 | +0.15* | +0.24* | +0.11* | +0.07* |
| | Test-based | 38,084 | −0.01 | +0.04* | −0.01 | +0.02* |
| | Test share | 36,293 | −5.7* | −8.1* | −4.7* | −1.9* |
| Report features (16) | Bedside | 38,084 | +0.14* | +0.20* | +0.09* | +0.07* |
| | Test-based | 38,084 | +0.00 | −0.01 | −0.02 | +0.02* |
| | Test share | 36,293 | −5.3* | −8.0* | −4.7* | −2.2* |
| Publication year | Bedside | 38,084 | +0.12* | +0.16* | +0.09* | +0.05* |
| | Test-based | 38,084 | −0.02* | −0.02 | −0.02 | +0.02* |
| | Test share | 36,293 | −4.8* | −6.4* | −4.0* | −1.2* |
| Published 2015 or later | Bedside | 23,701 | +0.15* | +0.18* | +0.10* | +0.07* |
| | Test-based | 23,701 | −0.02 | +0.00 | −0.02 | +0.02* |
| | Test share | 22,697 | −6.0* | −6.6* | −4.6* | −1.9* |
| Within journal | Bedside | 38,084 | +0.10* | +0.14* | +0.06* | +0.04* |
| | Test-based | 38,084 | −0.01 | +0.00 | −0.01 | +0.02* |
| | Test share | 36,293 | −3.6* | −4.9* | −2.5* | −0.4 |

**(b)** Full-text patient summaries

| Adjustment | Outcome | Cases | MENA | SASIA | LATAM | EASIA |
|---|---|---|---|---|---|---|
| Unadjusted | Bedside | 3,870 | −0.02 | +0.06 | +0.19* | −0.02 |
| | Test-based | 3,870 | −0.08* | −0.18* | −0.06 | +0.02 |
| | Test share | 3,867 | −1.5 | −6.2* | −6.4* | +0.8 |
| Report length | Bedside | 3,870 | +0.03 | +0.13* | +0.19* | −0.02 |
| | Test-based | 3,870 | −0.03 | −0.11* | −0.06 | +0.01 |
| | Test share | 3,867 | −1.6 | −6.3* | −6.4* | +0.8 |
| Report features (16) | Bedside | 3,870 | −0.07 | +0.06 | +0.15* | −0.04 |
| | Test-based | 3,870 | −0.04 | −0.13* | −0.07 | −0.00 |
| | Test share | 3,867 | +0.5 | −5.1* | −6.0* | +0.9 |

**(c)** Finding classes

| | Abstracts | | | | Full-text patient summaries | | | |
|---|---|---|---|---|---|---|---|---|
| Finding class | MENA | SASIA | LATAM | EASIA | MENA | SASIA | LATAM | EASIA |
| Laboratory | +0.02* | +0.01 | +0.02 | +0.02* | −0.03 | −0.07 | −0.00 | +0.03 |
| Imaging | −0.01 | +0.02 | +0.01 | +0.02* | −0.07* | −0.16* | −0.02 | +0.02 |
| Physiological test | −0.00 | +0.01 | −0.01 | −0.01 | −0.07* | −0.07 | −0.06 | −0.07* |
| Pathology | −0.02* | −0.03* | −0.02 | −0.00 | −0.01 | −0.06 | +0.01 | +0.03 |
| Examination signs | +0.12* | +0.18* | +0.10* | +0.07* | +0.01 | +0.14* | +0.20* | +0.01 |
| Symptoms and history | +0.05* | +0.06* | +0.04* | +0.02* | −0.06 | −0.11* | +0.01 | −0.07* |

**Table S27:** Diagnostic context of the source reports by regional group. Language-model extraction from 39,053 abstracts and 6,792 PMC-Patients patient summaries, joined to the cases of each document. Known: cases for which the item is defined. EUR: mean in the EUR group (percent of cases, or the mean of the stated quantity). Regional columns: regional group minus EUR among cases of the same causative gene, in percentage points or in the units of the quantity. Last two columns: association of the item with bedside and test-based findings ($\log(1 + n)$), adjusted for regional group. * 95% interval from 500 bootstrap resamples of genes excludes zero. A constraint concerns an investigation or treatment according to the wording of the quoted statement.

**(a)** Abstracts

| Item | Known | EUR | MENA | SASIA | LATAM | EASIA | Bedside | Test-based |
|---|---|---|---|---|---|---|---|---|
| *Report features entered jointly* | | | | | | | | |
| Report length, $\log_2$ words | 40,468 | 7.42 | −0.01 | −0.25* | +0.03 | +0.04* | +0.15* | +0.15* |
| Single case report | 40,468 | 50 | −3* | +11* | +2 | +4* | +0.15* | +0.18* |
| Case series or cohort | 40,468 | 28 | −1 | −8* | −0 | −4* | −0.11* | −0.11* |
| Focus on a novel gene or variant | 40,468 | 63 | +6* | −3* | −2 | +10* | −0.08* | −0.10* |
| Focus on treatment | 40,468 | 14 | −1* | −0 | −2 | +0 | +0.06* | +0.04* |
| Disease-specific treatment before report | 40,468 | 22 | −0 | +3 | −1 | +3* | +0.14* | +0.16* |
| Consanguinity reported | 40,468 | 3 | +18* | +5* | +3* | −1* | +0.05* | +0.00 |
| Affected relatives mentioned | 40,468 | 28 | +4* | −5* | +1 | −4* | −0.07* | −0.11* |
| Previous misdiagnosis | 40,468 | 4 | +1* | −1 | +0 | −0 | +0.15* | +0.06* |
| Deceased | 40,468 | 8 | −0 | −1 | +0 | −1 | +0.04* | +0.17* |
| Advanced or severe stage | 40,468 | 8 | −1 | +0 | +0 | −0 | +0.09* | +0.22* |
| Found by screening or prenatally | 40,468 | 7 | −1* | −2* | −2* | −0 | −0.20* | +0.00 |
| Specific clinical diagnosis before genetic test | 40,468 | 58 | +1 | −5* | +2 | +4* | −0.13* | −0.06* |
| Clinical diagnosis based on a test | 40,468 | 45 | +1 | +5* | +2 | +3* | +0.14* | +0.38* |
| Exome or genome sequencing | 40,468 | 16 | +11* | +12* | +3* | +13* | +0.05* | −0.01 |
| Clinical genetics report | 40,468 | 44 | +3* | −7* | +1 | −3* | −0.05* | −0.19* |
| *Investigations and examination as described* | | | | | | | | |
| Investigation types mentioned (0 to 9) | 40,468 | 1.31 | −0.06* | +0.02 | −0.06 | +0.00 | +0.12* | +0.27* |
| Normal results reported | 40,468 | 0.18 | +0.03* | +0.03 | +0.01 | −0.03* | +0.10* | +0.09* |
| No examination finding | 40,468 | 35 | −6* | −11* | −6* | −2* | −0.58* | −0.14* |
| Detailed examination | 40,468 | 12 | +4* | +6* | +6* | +1 | +0.74* | +0.27* |
| Dysmorphology described | 40,468 | 16 | +4* | +5* | +5* | −0 | +0.57* | +0.05* |
| Developmental assessment | 40,468 | 18 | +2* | +3* | +0 | −1 | +0.46* | +0.01 |
| Growth measurements | 40,468 | 3 | −0 | −0 | +0 | +0* | +0.46* | +0.18* |
| *Age, where stated* | | | | | | | | |
| Age at onset, $\log_2(1 + \text{years})$ | 4,992 | 2.99 | −0.34* | −0.35* | −0.09 | +0.14 | −0.01 | +0.01 |
| Age at diagnosis or report, $\log_2(1 + \text{years})$ | 13,879 | 3.92 | −0.51* | −0.50* | −0.09 | −0.11* | −0.01* | +0.02* |
| Onset to diagnosis, $\log_2(1 + \text{years})$ | 3,291 | 2.17 | −0.26* | −0.37* | −0.12 | −0.08 | −0.00 | +0.02 |
| *Statements of the authors* | | | | | | | | |
| Resource or access constraint stated | 40,468 | 0 | +1* | +1* | +1* | +0* | +0.14* | −0.02 |
| concerning an investigation | 40,468 | 0 | +0* | +1* | +1* | +0* | +0.05 | −0.15* |
| concerning treatment | 40,468 | 0 | +0 | +0 | +0 | +0* | +0.27* | +0.04 |
| Investigation stated as not done | 40,468 | 1 | +0 | +1 | +0 | +0 | +0.02 | +0.06 |
| Genetic test in a foreign laboratory | 40,468 | 0 | +0 | −0 | −0 | −0 | +0.32* | +0.09 |

**Table S27 (continued).** (b) Full-text patient summaries.

| Item | Known | EUR | MENA | SASIA | LATAM | EASIA | Bedside | Test-based |
|---|---|---|---|---|---|---|---|---|
| *Report features entered jointly* | | | | | | | | |
| Report length, $\log_2$ words | 5,081 | 8.92 | $-0.15^*$ | $-0.24^*$ | $-0.01$ | $+0.01$ | $+0.28^*$ | $+0.29^*$ |
| Single case report | 5,081 | 73 | $+1$ | $+3$ | $+12^*$ | $+2$ | $+0.26^*$ | $+0.27^*$ |
| Case series or cohort | 5,081 | 20 | $-4$ | $-2$ | $-9^*$ | $-3$ | $-0.28^*$ | $-0.31^*$ |
| Focus on a novel gene or variant | 5,081 | 41 | $+13^*$ | $+13^*$ | $+12^*$ | $+15^*$ | $+0.03$ | $-0.02$ |
| Focus on treatment | 5,081 | 27 | $-10^*$ | $-18^*$ | $-7$ | $-9^*$ | $+0.01$ | $+0.01$ |
| Disease-specific treatment before report | 5,081 | 56 | $-6^*$ | $-20^*$ | $+1$ | $-4^*$ | $-0.03$ | $+0.09^*$ |
| Consanguinity reported | 5,081 | 3 | $+40^*$ | $+17^*$ | $+6^*$ | $+0$ | $+0.23^*$ | $+0.04$ |
| Affected relatives mentioned | 5,081 | 34 | $+12^*$ | $-0$ | $+1$ | $+2$ | $-0.04$ | $-0.04$ |
| Previous misdiagnosis | 5,081 | 14 | $+2$ | $-2$ | $-2$ | $+2$ | $+0.16^*$ | $+0.07^*$ |
| Deceased | 5,081 | 8 | $-0$ | $+1$ | $-2$ | $+0$ | $+0.12^*$ | $+0.25^*$ |
| Advanced or severe stage | 5,081 | 16 | $+3$ | $-5^*$ | $+2$ | $-0$ | $+0.24^*$ | $+0.27^*$ |
| Found by screening or prenatally | 5,081 | 6 | $-4^*$ | $-4^*$ | $-1$ | $-2$ | $-0.41^*$ | $-0.21^*$ |
| Specific clinical diagnosis before genetic test | 5,081 | 59 | $+2$ | $-6$ | $-0$ | $-4^*$ | $-0.07^*$ | $-0.02$ |
| Clinical diagnosis based on a test | 5,081 | 71 | $+4$ | $+6^*$ | $+5$ | $+8^*$ | $+0.14^*$ | $+0.29^*$ |
| Exome or genome sequencing | 5,081 | 20 | $+14^*$ | $+17^*$ | $+3$ | $+15^*$ | $+0.13^*$ | $+0.09^*$ |
| Clinical genetics report | 5,081 | 22 | $+7^*$ | $+1$ | $+13^*$ | $-0$ | $+0.01$ | $-0.09^*$ |
| *Investigations and examination as described* | | | | | | | | |
| Investigation types mentioned (0 to 9) | 5,081 | 3.23 | $-0.06$ | $+0.37^*$ | $+0.03$ | $+0.16^*$ | $+0.14^*$ | $+0.18^*$ |
| Normal results reported | 5,081 | 1.95 | $+0.16$ | $+0.51^*$ | $+0.12$ | $+0.10$ | $+0.04^*$ | $+0.03^*$ |
| No examination finding | 5,081 | 7 | $-3^*$ | $-3^*$ | $-3$ | $-1$ | $-0.89^*$ | $-0.38^*$ |
| Detailed examination | 5,081 | 48 | $+8^*$ | $+13^*$ | $+8$ | $+7^*$ | $+0.72^*$ | $+0.23^*$ |
| Dysmorphology described | 5,081 | 21 | $+1$ | $+2$ | $+3$ | $+1$ | $+0.59^*$ | $+0.12^*$ |
| Developmental assessment | 5,081 | 27 | $+4$ | $-1$ | $+6$ | $+3$ | $+0.34^*$ | $+0.00$ |
| Growth measurements | 5,081 | 27 | $+5$ | $+1$ | $+2$ | $+7^*$ | $+0.29^*$ | $+0.11^*$ |
| *Age, where stated* | | | | | | | | |
| Age at onset, $\log_2(1 + \text{years})$ | 2,970 | 3.38 | $-0.55^*$ | $-0.43^*$ | $+0.06$ | $-0.07$ | $-0.02$ | $+0.01$ |
| Age at diagnosis or report, $\log_2(1 + \text{years})$ | 4,543 | 4.23 | $-0.57^*$ | $-0.51^*$ | $-0.02$ | $-0.26^*$ | $-0.01$ | $+0.02^*$ |
| Onset to diagnosis, $\log_2(1 + \text{years})$ | 2,657 | 2.57 | $-0.11$ | $-0.36^*$ | $+0.21$ | $-0.23^*$ | $-0.00$ | $+0.00$ |
| *Statements of the authors* | | | | | | | | |
| Resource or access constraint stated | 5,081 | 3 | $+2$ | $+15^*$ | $+9^*$ | $+2^*$ | $+0.02$ | $+0.06$ |
| concerning an investigation | 5,081 | 1 | $+2^*$ | $+8^*$ | $+1$ | $+1$ | $-0.05$ | $+0.02$ |
| concerning treatment | 5,081 | 1 | $-1$ | $+5^*$ | $+4^*$ | $+0$ | $+0.21^*$ | $+0.14$ |
| Investigation stated as not done | 5,081 | 17 | $-0$ | $+13^*$ | $+4$ | $+1$ | $+0.06$ | $+0.03$ |
| Genetic test in a foreign laboratory | 5,081 | 2 | $+5^*$ | $+6^*$ | $+8^*$ | $-2^*$ | $-0.07$ | $-0.10$ |

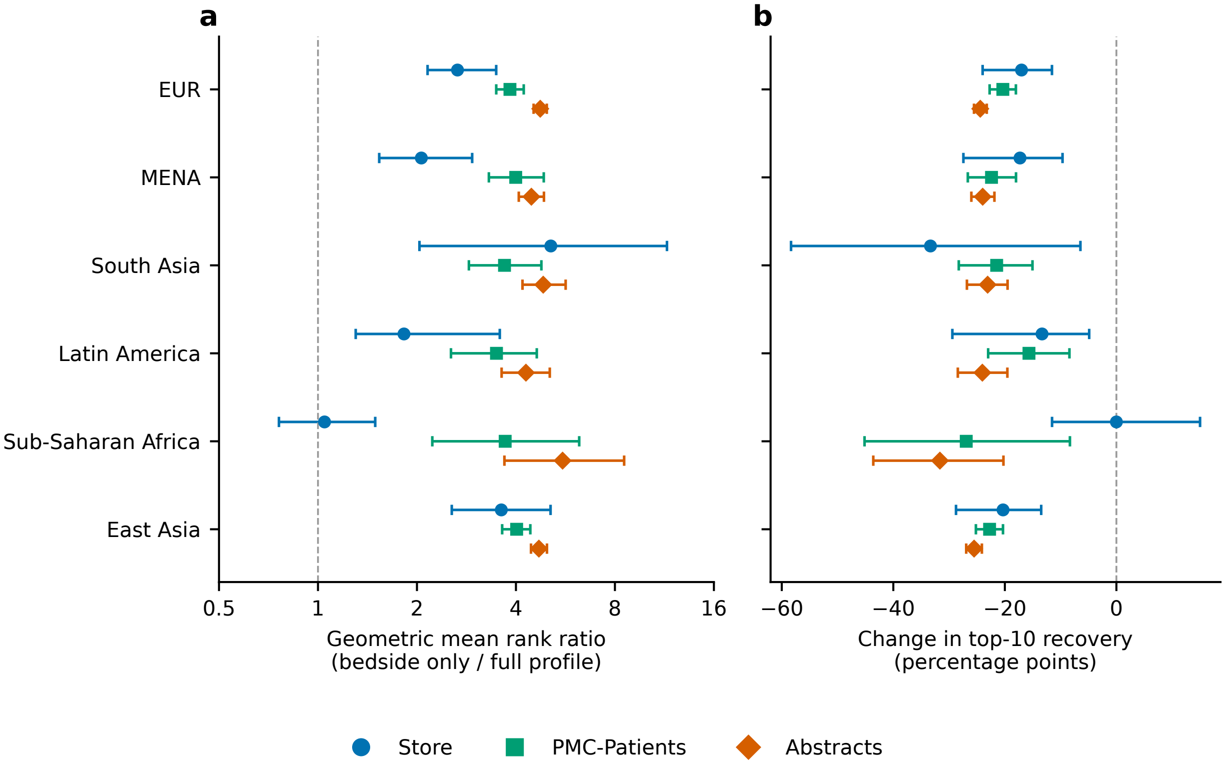


**Figure S10:** Source-specific effects of bedside restriction. Geometric mean rank ratios compare bedside-only and full profiles in the same cases. Intervals resample publications (2,000 replicates). The 18 groups partition the 25,234 paired cases. Corpus estimates describe different case and gene distributions; their differences are not causal effects of source.

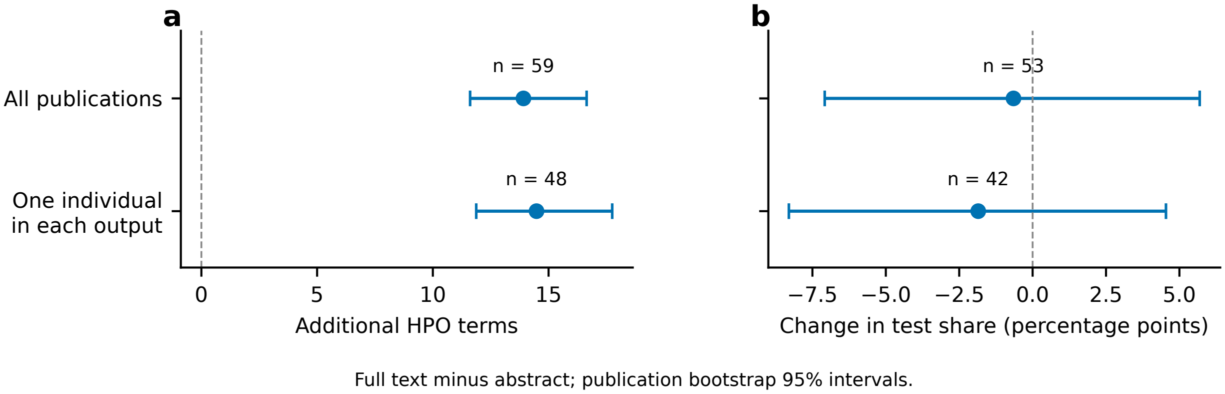


**Figure S11:** Common-workflow comparison of paired source texts. Changes are full-text minus abstract model outputs, with publication bootstrap intervals (5,000 replicates). Count outcomes use all 59 publications; share outcomes require classified findings in both outputs. The one-individual sensitivity uses model-output cardinality; in the 20 independently reviewed publications, the workflow and both reviewers identified the same number of patients in every document (Table S2).
